# Parkinson’s disease in Central Asia and the South Caucasus: biobank and genome-wide association study

**DOI:** 10.64898/2026.12.27.26371521

**Authors:** Rauan Kaiyrzhanov, Mariam Isayan, Mariam Kekenadze, Kasturi Saha, Zhanybek Myrzayev, Irina Gilyazova, Sophia Sopromadze, Irine Khatiashvilli, Saltanat Abdraimova, Aigul P. Yermagambetova, Altynay Karimova, Gulnaz Kaishibayeva, Dinara Alzhanova, Guzel Shiderova, Aigerim B. Utegenova, Nigara Yerkhojayeva, Vadim Akhmetzhanov, Seitzhan Aidarov, Alima A. Khamidulla, Zhanylsyn U. Urasheva, Gulnar B. Kabdrakhmanova, Mariami Goletiani, Altynay Talgatkyzy, Serzhan Zhanadilov, Darkhan Akzhol, Kuanysh Muratuly, Aziza Mukasheva, Gulnara Saidakhmetova, Aliya Muratbaikyzy, Mariyam Zholdybayeva, Raushan Tautanova, Emily Waldo, Felipe Duarte-Zambrano, Thiago Peixoto Leal, Ignacio F. Mata, Gulsana Mussagaliyeva, Zeynep Mantay, Sagynysh Akper, Aigul Kaisarbekova, Maksudjon Isrofilov, Lola Tolibova, Hampton L. Leonard, Eleanor J. Stafford, Kristin S. Levine, Laurel Screven, Huw R. Morris, Talgat Khaibullin, Mariam Mshvenieradze, Marika Megrelishvili, Cornelis Blauwendraat, Andrew B. Singleton, Alexander Tsiskaridze, Shorena Vashadze, Irina Khidiyatova, Elza Khusnutdinova, Gulnara Akhmadeeva, Bagzhan Syzdykova, Samson Khachatryan, Valentina Escott-Price, Chingiz Shashkin, Kanan Jafarov, Manizha Ganieva, Zaruhi Tavadyan, Maia Beridze, John Hardy, Nazira Zharkinbekova, Henry Houlden, the Global Parkinson’s Genetics Program (GP2)

**Affiliations:** UK Dementia Research Institute Parkinson’s Research Centre at UCL, London, UK; University College London, Institute of Neurology, Department of Neuromuscular Diseases, WC1N 3BG London, UK; Department of Neurology, South Kazakhstan Medical Academy, 160019, Shymkent, Kazakhstan; Department of Neurology and Neurosurgery, National Institute of Health, Yerevan, Armenia; Genomic Sciences and Systems Biology, Cleveland Clinic Research, Cleveland Clinic, Cleveland, OH 44195, USA; Tbilisi State Medical University, Tbilisi, Georgia; International Research Institute of Postgraduate Education, Department of Neurosurgery and Neurology, Almaty, Kazakhstan; Shashkin clinic, Almaty, Kazakhstan; Laboratory of Molecular Genetics, Institute of Biochemistry and Genetics, Ufa Federal Research Center, Ufa, Bashkortostan, Russia; Bashkir State Medical University, Ufa, Bashkortostan, Russia; East European University (EEU), Tbilisi, Georgia; S. Khechinashvili University Hospital, Tbilisi, Georgia; Department of Neurology, West Kazakhstan Marat Ospanov Medical University, Aktobe, Kazakhstan; Kazakh National University n.a. Al-Farabi, Department of Biomedicine, Biophysics and Neuroscience, Almaty, Kazakhstan; Institute of Neurology and Neurorehabilitation n.a. Smagul Kaishibayev, Almaty, Kazakhstan; Department of Neurology, Astana Medical University, Astana, Kazakhstan; Khoja Akhmet Yassawi International Kazakh-Turkish University, Faculty of Medicine, Turkestan 161200, Kazakhstan; National Center for Neurosurgery, Astana, Kazakhstan; Department of Neurology, Ophthalmology, and Otorhinolaryngology, Semey Medical University, Semey, Kazakhstan; Department of Public Health Education, Morehouse School of Medicine, Atlanta, GA 30310, USA; Department of Neurology, Avicenna Tajik State Medical University, Dushanbe, Tajikistan; DataTecnica, Washington, DC, USA; Center for Alzheimer’s and Related Dementias (CARD), National Institute on Aging and National Institute of Neurological Disorders and Stroke, National Institutes of Health, Bethesda, MD, USA; Department of Clinical and Movement Neuroscience and UCL Movement Disorders Centre, UCL Queen Square Institute of Neurology, University College London, London, UK; Global Parkinson’s Genetics Program, Chevy Chase, MD, USA; Ilia State University, Tbilisi, Georgia; Coalition for Aligning Science, USA; Department of Neurology, Ivane Javakhishvili Tbilisi State University, Tbilisi, Georgia; Department of Neurology Batumi Shota Rustaveli State University, Batumi, Georgia; Centre for Neuropsychiatric Genetics & Genomics, UK Dementia Research institute, School of Medicine, Cardiff University, UK; Istanbul clinic Movement disorders Center, Baku, Azerbaijan; Department of Neurodegenerative Disease, Queen Square Institute of Neurology, UCL, London, UK

**Author notes:** **Correspondence to:** Henry Houlden, UK Dementia Research Institute Parkinson’s Research Centre at UCL, London, UK; University College London, Institute of Neurology, Department of Neuromuscular Diseases, Queen Square, WC1N 3BG London, UK,; Rauan Kaiyrzhanov, UK Dementia Research Institute Parkinson’s Research Centre at UCL, London, UK; University College London, Institute of Neurology, Department of Neuromuscular Diseases, Queen Square, WC1N 3BG London, UK; South Kazakhstan Medical Academy, Shymkent, Kazakhstan. Shared last authors (Nazira Zharkinbekova, Henry Houlden).

**Keywords:** Caucasus, underrepresented populations, genetic diversity, admixed populations, alpha-synuclein, movement disorders

## Abstract

Understanding of Parkinson’s disease genetics derives largely from European-ancestry populations. No genome-wide association study of Parkinson’s disease exists for Central Asia and the South Caucasus (Central Eurasia), a region of more than 90 million people with layered East–West admixture. We aimed to establish a regional biobank, describe population genetic structure, identify common genetic risk variants and test whether European-derived risk findings transfer.

In this case–control genome-wide association study, participants were recruited at 12 centres in Armenia, Azerbaijan, Georgia, Kazakhstan and Tajikistan into the Central Asia–Transcaucasia Parkinson’s Disease biobank, and genotyped on the NeuroBooster array, with genome sequencing in a subset. Parkinson’s disease was diagnosed using the 2015 Movement Disorder Society criteria. We combined ancestry-stratified, cross-population meta-analytic, mixed-model, Cochran–Armitage trend-test and local-ancestry-aware association analyses with conditional analysis, fine-mapping, sequencing-based validation, external replication, *in silico* functional follow-up, concordance with published risk variants and polygenic risk scoring.

The biobank holds blood or DNA from more than 11 000 individuals, serum (1524), plasma (490), whole-blood RNA (1404) and more than 60 fibroblast lines. Of 7168 genotyped case–control participants, 6270 passed quality control; genetically inferred ancestry was mainly Middle Eastern (47.4%), Central Asian (33.5%) and European (13.7%). *SNCA* was genome-wide significant in the mixed-model analysis of 6259 participants (rs356182 G allele: odds ratio 1.31, 95% confidence interval 1.20, 1.43; P = 1.37 × 10^−9^), the trend test, the local-ancestry-aware analysis, the Central Asian stratum and the meta-analyses. A chromosome 12 locus in *LINC02955* was genome-wide significant in the mixed-model analysis (rs10743448 C allele: odds ratio 1.74, 95% confidence interval 1.45, 2.09; P = 2.71 × 10^−9^) and the trend test, was confirmed with genome-sequencing genotypes in 2904 participants and fine-mapped to two variants, but lacked an identified effector transcript and was not replicated in European, South Asian or multi-ancestry studies or in independent Middle Eastern participants (odds ratio 0.95, 95% confidence interval 0.73, 1.22). Established risk variants were directionally concordant (66.1%–91.7%; binomial P ≤ 0.0092). A European-derived polygenic score was associated with Parkinson’s disease in the two largest ancestry groups (odds ratio per standard deviation 1.50–1.53) and modestly improved discrimination (area under the curve 0.765 to 0.790).

The genetic risk architecture of Parkinson’s disease in Central Eurasia largely overlaps that of previously studied populations, and European-derived polygenic scores remain informative. The chromosome 12 locus requires independent replication. The growing, shareable biobank will support the larger cohorts needed.

## Introduction

Parkinson’s disease is among the fastest-growing neurological disorders worldwide, with its global burden increasing substantially over recent decades.^1,2^ Genetic discoveries have transformed understanding of Parkinson’s disease biology and are increasingly informing biomarker development, therapeutic targeting and precision medicine.^3,4^ However, current understanding of the genetic architecture, pathobiology and clinical heterogeneity of Parkinson’s disease derives predominantly from populations of European ancestry, limiting the global applicability of these advances.^3,5^

The underrepresentation of non-European ancestry individuals is well documented in genomic research. Approximately 78% of genome-wide association study (GWAS) participants are of European ancestry despite Europeans comprising fewer than 16% of the global population.^6^ Consequently, ancestry-specific risk variants remain underdiscovered and polygenic risk scores show reduced transferability across populations.^7^ These limitations are especially relevant for admixed populations, which remain inadequately represented in GWAS frameworks developed largely in genetically homogeneous cohorts. Studying underrepresented populations serves two purposes: It can reveal risk loci not detected in European studies, as in the first Parkinson’s disease GWAS in individuals of African ancestry,^8^ and it tests whether established genetic risk, including polygenic risk scores, transfers across ancestries. As genomic medicine becomes increasingly integrated into neurological care, continued underrepresentation of diverse populations risks widening disparities in precision neurology.^7,9^

Among the least studied populations in Parkinson’s disease genetics are those of Central Asia and the South Caucasus (historically termed the Transcaucasus), hereafter Central Eurasia (Fig. 1A). Encompassing Armenia, Azerbaijan, Georgia, Kazakhstan, Kyrgyzstan, Tajikistan, Turkmenistan and Uzbekistan, this region comprises more than 90 million people situated at the historical crossroads of Europe and Asia.^10^ We use the term ‘Central Eurasia’ to reflect the extensive East–West admixture and broader transcontinental genomic structure of these populations, which extend beyond the present geopolitical borders of Central Asia.^11,12^ Successive waves of migration and admixture, including Silk Road exchange, Persianate, Turkic and Mongol expansions, and Soviet-era population movements, have generated among the highest levels of genetic diversity in Eurasia, combining East and West Eurasian, South Asian and Siberian ancestries.^13,14^ Elevated consanguinity across parts of the region further shapes local genetic structure.^10^ Despite this, to our knowledge, no Parkinson’s disease GWAS, disease registry or population-based prevalence estimate has been published for Central Eurasia, and the genomic research infrastructure and biospecimen resources needed to study Parkinson’s disease in the region have been lacking.^15^

**Figure 1.**
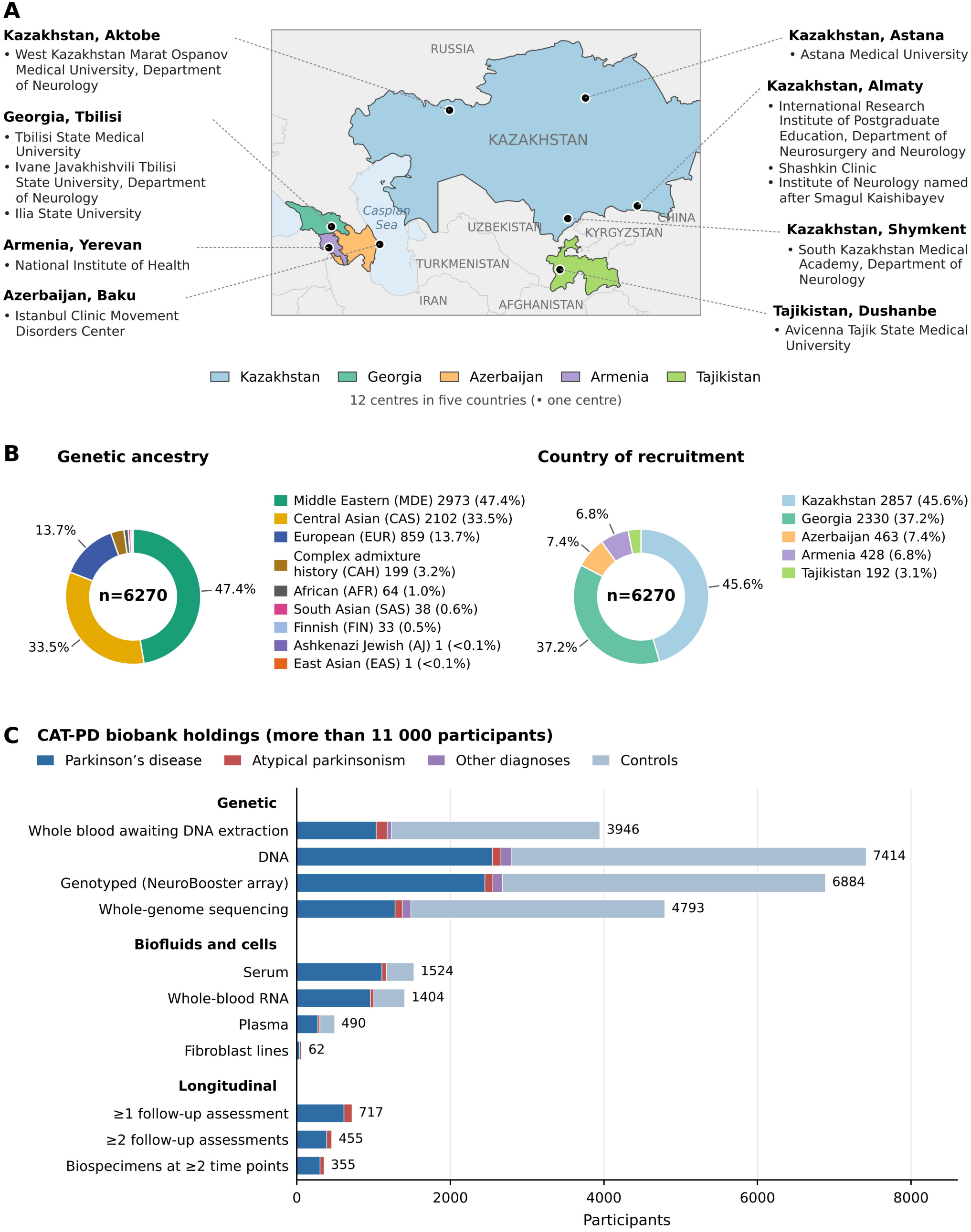
Participating centres, composition of the CAT-PD cohort and biobank holdings. (**A**) Locations of the 12 participating centres in Armenia, Azerbaijan, Georgia, Kazakhstan and Tajikistan: Six in Kazakhstan, three in Georgia, and one each in Armenia, Azerbaijan and Tajikistan. (**B**) Genetically inferred ancestry (left) and country of recruitment (right) of the 6270 participants who passed quality control. Ancestry was predicted with GenoTools using the GP2 reference panel and was predominantly Middle Eastern (47.4%), Central Asian (33.5%) and European (13.7%); participants without a confident single-ancestry assignment were classified as having complex admixture history. Participants were recruited mainly in Kazakhstan (45.6%) and Georgia (37.2%), followed by Azerbaijan (7.4%), Armenia (6.8%) and Tajikistan (3.1%). Genetic ancestry and country of recruitment were analysed as distinct characteristics. (**C**) CAT-PD biobank holdings as of November 2026: Numbers of participants with each sample or data type, by diagnosis (Supplementary Table 2). DNA or whole blood has been collected from more than 11 000 participants (7414 with extracted DNA and 3946 with whole blood awaiting DNA extraction); serum, plasma, RNA and fibroblast lines are available for subsets of these participants. Genotyping and sequencing numbers include participants with diagnoses other than Parkinson’s disease. AFR = African; AJ = Ashkenazi Jewish; CAH = complex admixture history; CAS = Central Asian; CAT-PD = Central Asia–Transcaucasia Parkinson’s Disease; EAS = East Asian; EUR = European; FIN = Finnish; GP2 = Global Parkinson’s Genetics Program; MDE = Middle Eastern; SAS = South Asian. Alt text: Three-panel figure. Panel A is a map of Central Asia and the South Caucasus marking the 12 participating centres in Armenia, Azerbaijan, Georgia, Kazakhstan and Tajikistan. Panel B shows the genetically inferred ancestry and the country of recruitment of the 6270 participants who passed quality control; most were of Middle Eastern or Central Asian ancestry and were recruited in Kazakhstan or Georgia. Panel C summarises the numbers of participants with each biobank sample or data type, by diagnosis.

Here, we describe the Central Asia–Transcaucasia Parkinson’s Disease (CAT-PD) biobank,^10^ a shareable resource linking biospecimens with longitudinal clinical data, and present its first major output: The population genetic structure of Central Eurasian Parkinson’s disease case-control cohorts and the first GWAS of Parkinson’s disease in the region, in 6259 individuals. Using complementary ancestry-informed analyses, we examined established and candidate risk loci through conditional analysis, fine-mapping, sequencing-based validation, external replication and *in silico* functional follow-up, and assessed concordance with established Parkinson’s disease risk variants and the transferability of European-derived polygenic risk scores.

## Materials and methods

### Study design and participants

The CAT-PD Consortium is a multinational study of the genetic architecture of Parkinson’s disease and atypical parkinsonism in historically underrepresented populations of Central Eurasia.^10^ CAT-PD is a regional initiative within the Global Parkinson’s Genetics Program (GP2),^9^ through which participants are genotyped and a subset undergo genome sequencing. Since 2022, we have recruited participants at 12 neurology and movement disorders centres in Armenia, Azerbaijan, Georgia, Kazakhstan and Tajikistan using harmonised clinical protocols (Fig. 1A). This study included Parkinson’s disease cases and controls recruited between 2022 and 2025; Parkinson’s disease was diagnosed according to the 2015 Movement Disorder Society clinical diagnostic criteria,^16^ and neurologically healthy controls were recruited from the same populations; participants with atypical parkinsonism or other diagnoses were not included in the present analyses. Controls had no neurodegenerative condition, major psychiatric illness or family history of neurodegenerative disease. In Georgia, controls were recruited over the same period as cases from outpatient clinics, community volunteers and patients’ spouses and were screened for these criteria by questionnaire; the higher ratio of controls to cases there (Table 1) reflects greater capacity for control recruitment at the Georgian centres. Through the CAT-PD programme, we also established a longitudinal biobank of DNA, serum, plasma and whole-blood RNA from people with Parkinson’s disease, atypical parkinsonism, dementia and controls, and of dermal fibroblast lines from patients and controls, linked to harmonised clinical data. All participants gave written informed consent, and the study was approved by the institutional review board of each participating centre. Recruitment, biospecimen collection, clinical phenotyping, longitudinal follow-up and ethics approvals are described in the Supplementary material (‘Study design and participants’, ‘Ethics and consent’ and ‘CAT-PD biobank’ sections; Supplementary Table 1).

**Table 1.** Characteristics of participants who passed quality control.

|  | **Parkinson’s disease (*n* = 2328)** | **Controls (*n* = 3942)** | **All (*n* = 6270)** |
|---|---|---|---|
| Female sex | 1313 (56.4%) | 2489 (63.1%) | 3802 (60.6%) |
| Age at recruitment, years | 63.0 (10.5) | 58.9 (13.0) | 60.4 (12.3) |
| Age at onset, years | 57.1 (11.1) | – | – |
| Disease duration, years | 6.0 (5.1) | – | – |
| Family history of Parkinson’s disease | 282 (12.1%) | – | – |
| **Country of recruitment** |  |  |  |
| Kazakhstan | 1611 (69.2%) | 1246 (31.6%) | 2857 (45.6%) |
| Georgia | 330 (14.2%) | 2000 (50.7%) | 2330 (37.2%) |
| Azerbaijan | 129 (5.5%) | 334 (8.5%) | 463 (7.4%) |
| Armenia | 214 (9.2%) | 214 (5.4%) | 428 (6.8%) |
| Tajikistan | 44 (1.9%) | 148 (3.8%) | 192 (3.1%) |

Data are *n* (%) or mean (SD). Percentages are of all participants in each group. SD = standard deviation; – = not applicable.

### Genotyping, quality control and population structure

DNA samples were genotyped on the Illumina NeuroBooster array and imputed to the TOPMed reference panel^17,18^; a subset of participants also underwent genome sequencing through GP2. We performed sample-level and variant-level quality control before and after imputation (call rate ≥95%, sex and heterozygosity checks, Hardy–Weinberg equilibrium in controls [GenoTools, *P* < 1 × 10^−4^; GWASQC, *P* < 1 × 10^−6^, and *P* < 1 × 10^−10^ in cases], and removal of duplicate and related samples; imputation *R*^2^ ≥ 0.3), with GenoTools^19^ for the ancestry-stratified dataset and GWASQC,^20^ a pipeline for admixed cohorts, for the pooled dataset; related individuals (kinship ≥0.0884) were excluded from analyses of unrelated participants (Supplementary Fig. 1). Because cases and controls were largely genotyped on separate BeadChips, we assessed the effect of this design on associated loci in sensitivity analyses (Supplementary material, ‘Genotyping and quality control’ section). Genetic ancestry was predicted with GenoTools using the GP2 reference panel of 4008 individuals from ten ancestry groups, which includes Central Asian and Middle Eastern groups,^9,19^ with labels denoting genetic similarity to these reference groups rather than ethnicity or nationality, and population structure was characterised by principal component analysis, supervised ADMIXTURE^21^ and local ancestry inference with G-nomix^22^ (Fig. 2; Supplementary material, ‘Global and local ancestry inference’ section). For local ancestry inference, a G-nomix^22^ model was trained on the GP2 local-ancestry reference panel of six ancestry groups (African, Ashkenazi Jewish, East Asian, European, Native American and South Asian), restricted to variants genotyped in CAT-PD; this panel includes no Central Asian, Middle Eastern or Caucasus groups, because these populations are themselves admixed and therefore unsuitable as parental populations. Ancestry assignments were used for ancestry-stratified, pooled and local-ancestry-aware association analyses (Supplementary Fig. 2).

**Figure 2.**
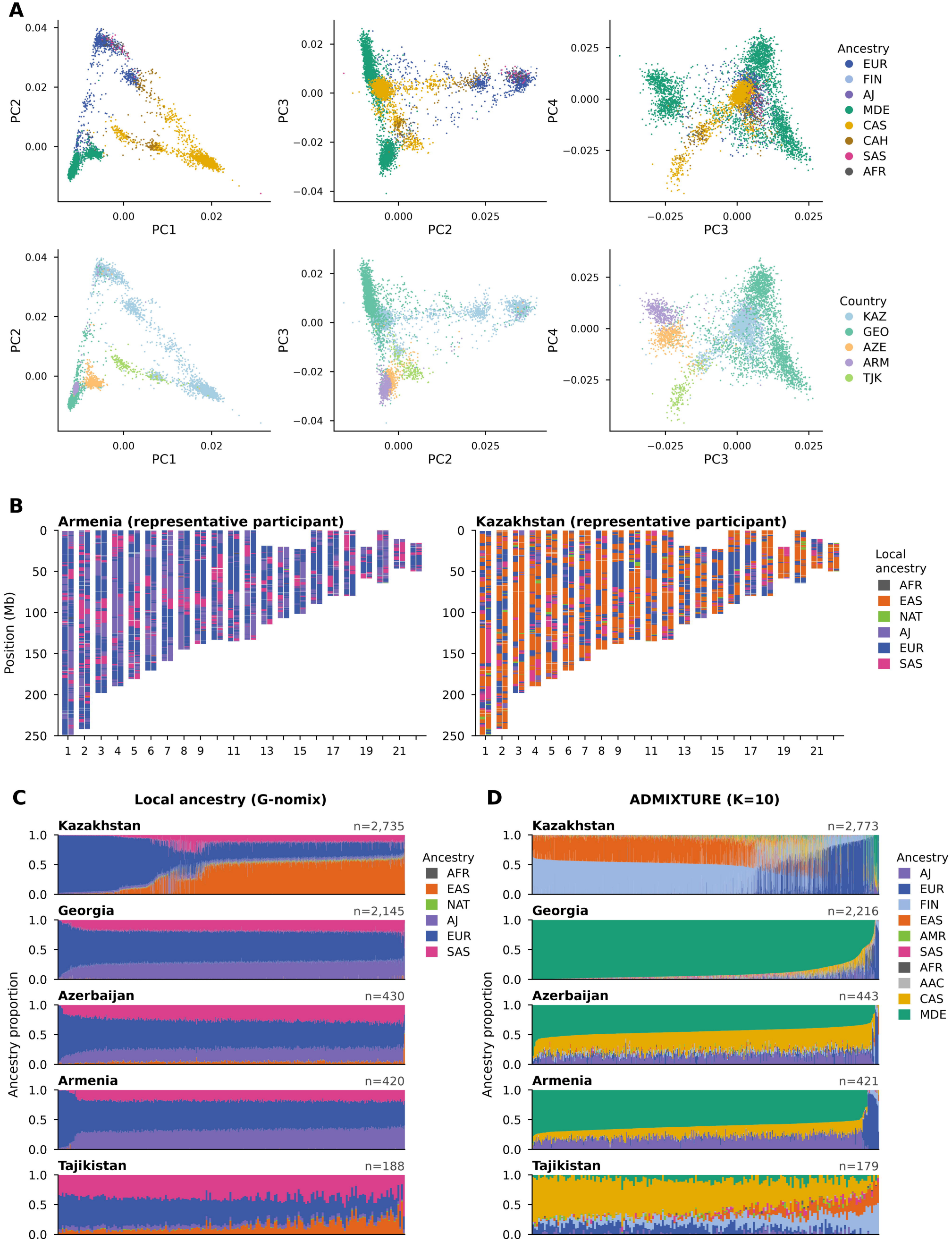
Population structure and admixture in the CAT-PD cohort. (**A**) Principal component analysis of 6008 unrelated CAT-PD participants (computed without reference samples), coloured by genetically inferred ancestry (upper row) and country of recruitment (lower row); the first four principal components are shown pairwise. (**B**) Local ancestry along both haplotypes of each autosome in two example participants, one from the South Caucasus (Armenia; left) and one from Central Asia (Kazakhstan; right), inferred with G-nomix. (**C**) Genome-wide local-ancestry proportions of 5918 participants, by country of recruitment. (**D**) Global ancestry proportions of 6032 unrelated participants, estimated by supervised ADMIXTURE (*K* = 10) with the GP2 reference groups, by country of recruitment. In **C** and **D**, each vertical bar represents one participant, participants are ordered by their ancestry proportions, and the number of participants is shown at the top right of each country panel. The local-ancestry reference panel includes no Central Asian, Middle Eastern or Caucasus groups, so local-ancestry labels in **B** and **C** indicate genetic similarity to the reference groups. AAC = African American or Afro-Caribbean; AFR = African; AJ = Ashkenazi Jewish; AMR = Latino or admixed American; ARM = Armenia; AZE = Azerbaijan; CAH = complex admixture history; CAS = Central Asian; CAT-PD = Central Asia–Transcaucasia Parkinson’s Disease; EAS = East Asian; EUR = European; FIN = Finnish; GEO = Georgia; GP2 = Global Parkinson’s Genetics Program; KAZ = Kazakhstan; MDE = Middle Eastern; NAT = Native American; PC = principal component; SAS = South Asian; TJK = Tajikistan. Alt text: Four-panel figure of population structure. Panel A shows pairwise plots of the first four principal components for 6008 unrelated participants, coloured by ancestry and by country, with participants spread along a continuum rather than in discrete clusters. Panel B shows local ancestry along both haplotypes of each autosome for one participant from Armenia and one from Kazakhstan. Panels C and D show, for each participant grouped by country, the proportions of local ancestry and of global ancestry estimated with ADMIXTURE.

### Genome-wide association analyses

Within each ancestry group, we compared Parkinson’s disease cases with controls of the same genetically inferred ancestry by additive logistic regression adjusted for sex, age at recruitment and ten ancestry-specific principal components, testing imputed variants with minor allele frequency ≥5%, minor allele count ≥10 and Hardy–Weinberg equilibrium *P* ≥ 1 × 10^−5^ within each group. After harmonising effect alleles, Central Asian and Middle Eastern estimates were combined by fixed-effect inverse-variance meta-analysis (METAL^23^); fixed-effect and random-effects meta-analyses (GWAMA^24^) additionally included the European stratum. For the full cohort, we used SAIGE,^25^ a generalised linear mixed model that accounts for cryptic relatedness and case–control imbalance, adjusted for sex, age at recruitment and ten principal components, and with exact score tests for all variants with a minor allele count of at least 20 (Supplementary material, ‘Genome-wide association studies’ section). As complementary analyses, we applied the Cochran–Armitage trend test (ATT), implemented in admix-kit^26^ as a logistic regression of disease status on total allele count irrespective of local ancestry, adjusted for the same covariates, in 5998 unrelated participants; and local-ancestry-aware testing with TRACTOR-Mix^27,28^ in 5907 participants, conditional on local-ancestry haplotype counts, modelling East Asian, Ashkenazi Jewish, European and South Asian tracts (ancestries contributing <2% of haplotypes were not modelled). Robustness to local-ancestry assumptions was assessed without conditioning on haplotype counts, after merging European, Ashkenazi Jewish and South Asian tracts into a single West Eurasian tract, and in participants with high-confidence local-ancestry calls (Supplementary material, ‘Genome-wide association studies’ section).

### Post-GWAS analyses

We assessed independent signals at genome-wide significant loci by reciprocal individual-level conditional regression in unrelated participants and by summary-statistic conditional analysis with GCTA-COJO,^29,30^ using a linkage-disequilibrium reference of 4462 unrelated genome-sequenced CAT-PD participants of all diagnostic groups. Genome-wide significant loci were fine-mapped with SuSiE-RSS^31,32^ using in-sample linkage disequilibrium, after checking consistency between summary statistics and linkage disequilibrium (Supplementary Fig. 3), allowing up to ten causal effects and requiring 95% coverage and a minimum absolute within-set correlation of 0.5 for credible sets. Signals approaching genome-wide significance in the full-cohort analyses (*P* < 1 × 10^−6^ in SAIGE or the ATT), or reaching it only in a stratified or meta-analysis, were compared across all CAT-PD analyses and looked up in European Parkinson’s disease GWAS (Supplementary material, ‘Population-specific linkage disequilibrium reference panel’, ‘Conditional analyses at the *SNCA* and chromosome 12 loci’, ‘Follow-up of suggestive association signals’, ‘Statistical fine-mapping’ and ‘Comparison of effect estimates across association methods’ sections).

To exclude technical artefacts at the novel chromosome 12 locus, we tested the lead variants by logistic regression in 2904 participants with genome sequencing (GP2 release 12, quality-controlled by GP2), assessed the concordance of array-imputed and sequencing genotypes, and repeated the array-based association with BeadChip as a fixed effect and within BeadChips containing both cases and controls (to address genotyping batch), and separately by country (to check consistency across populations). We then tested whether the association reflected a rarer or population-specific variant: All variants within 500 kb were tested in sequencing data, conditional on the lead variant and vice versa, and linkage disequilibrium was compared with 1000 Genomes.^33^ Lead variants were looked up in European (Leonard *et al.*^34^ and Nalls *et al.*^3^), South Asian^35^ and multi-ancestry^36^ Parkinson’s disease GWAS, and tested in GP2 participants of Middle Eastern ancestry not included in CAT-PD (Supplementary material, ‘Post-GWAS characterisation of the chromosome 12 locus’ section).

We compared effect estimates at established Parkinson’s disease risk variants with published European,^3,34^ East Asian,^37^ multi-ancestry^36^ and Latino^38^ Parkinson’s disease GWAS after allele harmonisation, excluding strand-ambiguous variants, using one-sided binomial tests of directional concordance and Pearson’s *r*. To assess transferability of European-derived polygenic risk scores, we applied published weights for the loci of Leonard *et al.*^34^ (155 of 157 variants available; primary) and Nalls *et al.*^3^ (88 of 90; sensitivity). Standardised scores (mean 0, standard deviation [SD] 1 among all analysed participants of each stratum) were tested in unrelated participants of the full cohort and ancestry subsets by logistic regression adjusted for sex, age at recruitment and ten principal components, with DeLong’s test^39^ and Nagelkerke *R*^240^ for incremental discrimination and explained variation relative to a covariate-only model (Supplementary material, ‘Concordance with published Parkinson’s disease risk variants’ and ‘Polygenic risk scores’ sections).

Our *in silico* functional follow-up integrated variant annotation,^41^ brain molecular quantitative trait loci (QTLs)^42,43^ and colocalisation,^44^ regulatory annotations (ENCODE,^45^ Roadmap,^46,47^ PsychENCODE,^48^ Activity-by-Contact^49^) and AlphaGenome^50^ prediction. For colocalisation, a posterior probability of a shared causal variant of at least 0.80 was prespecified as strong evidence. Detailed methods and software versions are provided in the Supplementary material (‘Post-GWAS characterisation of the chromosome 12 locus’ and ‘Software and reproducibility’ sections).

### Statistical analysis

All statistical tests were two-sided, except directional-concordance tests, and genome-wide significance was defined as P < 5 × 10^−8^. The full-cohort SAIGE analysis was the primary analysis: loci reaching genome-wide significance in it were reported as associated, and signals reaching this threshold only in stratified, meta-analytic or local-ancestry-aware analyses were considered suggestive. Power at genome-wide significance was estimated by simulation of an allelic test for the observed numbers of cases and controls (Python; NumPy 2.4.6 and SciPy 1.17.1; code available on GitHub, see Data availability).

## Results

### Baseline characteristics

Between 2022 and 2025, we recruited 7168 participants (2546 with Parkinson’s disease and 4622 controls) to CAT-PD and included in this study. After DNA, genotype and sample quality control, 6270 participants (2328 with Parkinson’s disease and 3942 controls) and 878 151 genotyped variants were retained; after imputation, 13 648 159 variants (imputation *R*^2^ ≥ 0.3; minor allele count ≥20) were tested in the full-cohort analysis of 6259 participants (2328 cases and 3931 controls; 11 controls without recorded age were excluded) (Supplementary Fig. 1). Demographic and clinical characteristics are shown in Table 1.

Alongside recruitment, CAT-PD established a harmonised, longitudinal biobank across Central Eurasia, which by November 2026 held DNA or whole blood from more than 11 000 participants with Parkinson’s disease, atypical parkinsonism, dementia or other diagnoses, and controls (7414 with extracted DNA and 3946 with whole blood awaiting DNA extraction), linked to clinical and demographic data, together with serum (*n* = 1524), plasma (*n* = 490), whole-blood RNA (*n* = 1404) and fibroblast lines (*n* = 62) from patients with genetically confirmed monogenic Parkinson’s disease, early-onset Parkinson’s disease without a genetic diagnosis on genome sequencing, progressive supranuclear palsy or multiple system atrophy, and from controls. Recruitment and sample collection are ongoing. The biobank is a long-term shared resource for genetic, biomarker, transcriptomic and cellular studies in historically underrepresented populations, available to researchers on application (Fig. 1C, Supplementary material, ‘CAT-PD biobank’ section and Supplementary Table 2).

### Population genetic structure and admixture across Central Eurasian cohorts

Most participants were recruited in Kazakhstan (45.6%) and Georgia (37.2%), with smaller contributions from Azerbaijan (7.4%), Armenia (6.8%) and Tajikistan (3.1%; Fig. 1B). Genetically inferred ancestry was predominantly Middle Eastern (47.4%), Central Asian (33.5%) and European (13.7%; Fig. 1B). Principal component analysis showed substantial genetic diversity, with participants spanning a continuum between ancestry clusters rather than forming discrete groups (Fig. 2A). Population structure broadly reflected geography: Participants from Kazakhstan were the most genetically heterogeneous, those from Tajikistan were predominantly of Central Asian ancestry, and those from Georgia, Armenia and Azerbaijan were predominantly of Middle Eastern ancestry. However, country of origin and genetically inferred ancestry were not interchangeable (Fig. 2A, Supplementary material, ‘Population genetic structure and admixture’ section and Supplementary Fig. 4). Supervised ADMIXTURE with GP2 reference groups showed that many participants, particularly those from Kazakhstan, Tajikistan and Azerbaijan, were modelled by several reference components (Fig. 2D and Supplementary material, ‘Population genetic structure and admixture’ section).

### Local ancestry composition of the CAT-PD cohort

Local ancestry inference showed chromosome-scale mosaics of ancestry within individuals (Fig. 2B). Participants from Kazakhstan formed a gradient from predominantly European-like to predominantly East Asian-like haplotypes, whereas participants from Georgia, Azerbaijan and Armenia had similar compositions of European-like, Ashkenazi Jewish-like and South Asian-like haplotypes, and participants from Tajikistan mainly South Asian-like and European-like haplotypes (Fig. 2C, Supplementary material, ‘Local ancestry’ section and Supplementary Fig. 5). Because the local-ancestry reference panel includes no Central Asian, Middle Eastern or Caucasus groups, haplotypes were assigned to the most genetically similar reference groups, and labels indicate this similarity. This admixed structure motivated us to combine ancestry-stratified, pooled and local-ancestry-aware association analyses with cross-population meta-analysis, because no single approach is optimal for a cohort with continuous, overlapping ancestry.

### Ancestry-stratified genome-wide association analyses

We first performed ancestry-stratified analyses in the two largest ancestry groups, Central Asian (860 cases, 1141 controls) and Middle Eastern (619 cases, 2210 controls), and in the smaller European group (489 cases, 306 controls), by logistic regression adjusted for sex, age at recruitment and ten ancestry-specific principal components. Genomic inflation was minimal (λGC 1.030, 1.022 and 1.022, respectively). One locus reached genome-wide significance in the Central Asian stratum: rs7661330, in an intron of *SNCA* (G allele: odds ratio [OR] 1.46, 95% confidence interval [CI] 1.28, 1.67; *P* = 1.86 × 10^−8^; effect-allele frequency 0.41; Fig. 3A and Supplementary Table 3). No locus reached genome-wide significance in the Middle Eastern or European strata. At rs7661330, effects were directionally concordant in the Middle Eastern (OR 1.20; *P* = 0.20) and European (OR 1.22; *P* = 0.33) strata, but the risk allele was much less frequent (0.06 and 0.12), limiting power in these strata.

**Figure 3.**
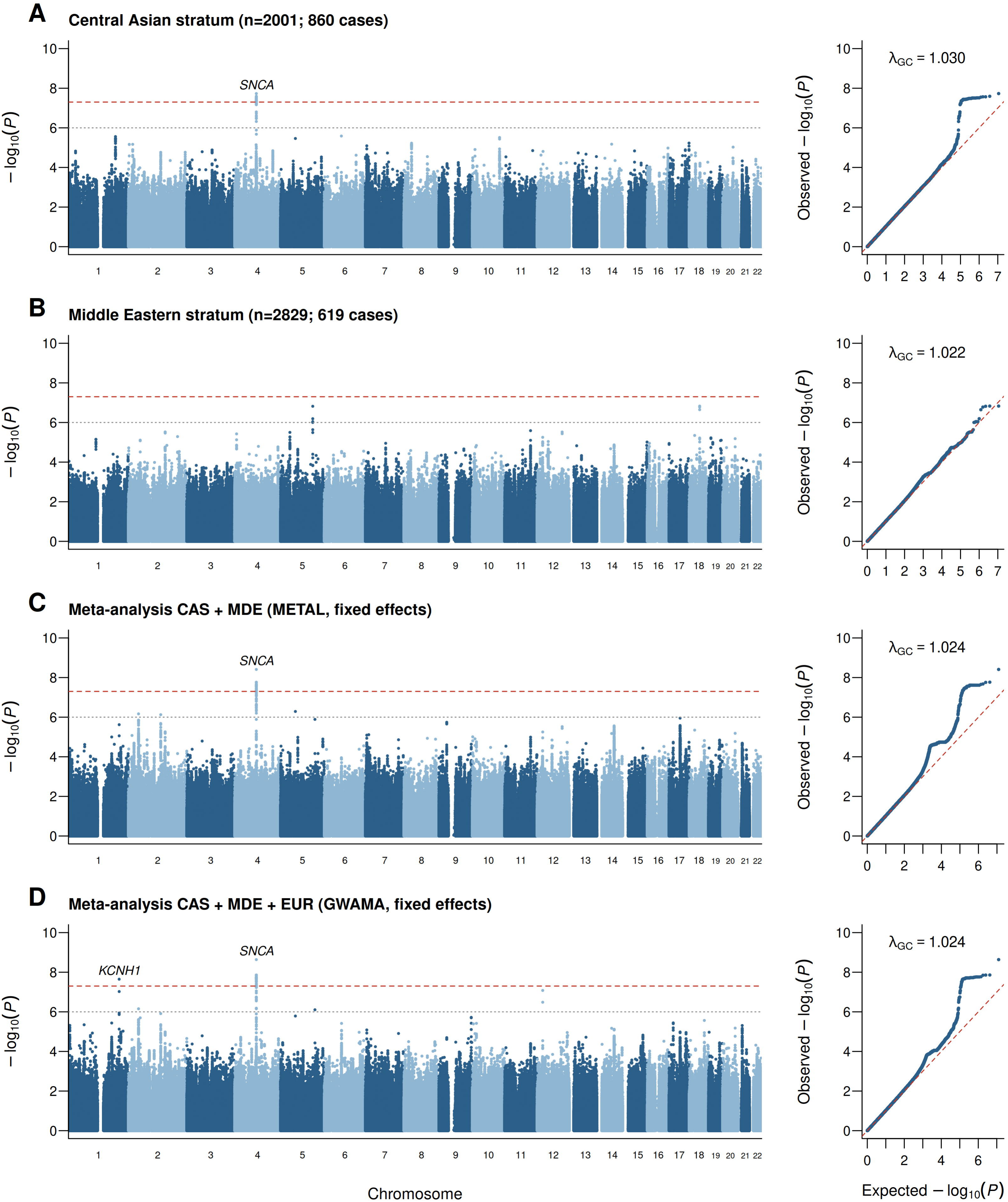
Ancestry-stratified association analyses and cross-population meta-analyses. Manhattan plots (left) and quantile–quantile plots (right). (**A**) Central Asian ancestry stratum (2001 participants, 860 with Parkinson’s disease). (**B**) Middle Eastern ancestry stratum (2829 participants, 619 with Parkinson’s disease). (**C**) Fixed-effect inverse-variance meta-analysis of the Central Asian and Middle Eastern strata (METAL). (**D**) Fixed-effect meta-analysis of the Central Asian, Middle Eastern and European strata (GWAMA). *SNCA* reached genome-wide significance in **A**, **C** and **D**, and chromosome 1q32 (*KCNH1*) in **D**; in random-effects meta-analysis, *SNCA* remained genome-wide significant, whereas chromosome 1q32 did not (Supplementary Fig. 6). In the Manhattan plots, each point represents a variant at its GRCh38 position; the red dashed line indicates genome-wide significance (*P* = 5 × 10^−8^) and the grey dotted line *P* = 1 × 10^−6^. Quantile–quantile plots compare observed with expected −log_10_(*P*), with the genomic-control factor shown in each panel. CAS = Central Asian; EUR = European; GWAMA = Genome-Wide Association Meta-Analysis; MDE = Middle Eastern; λGC = genomic-control factor. Alt text: Four Manhattan plots, each with a quantile–quantile plot, for the Central Asian and Middle Eastern ancestry strata and for two cross-population meta-analyses. A peak at *SNCA* on chromosome 4 crosses the genome-wide significance line in the Central Asian stratum and in both meta-analyses, and a peak at chromosome 1q32 crosses it in the meta-analysis that includes the European stratum.

### Cross-population meta-analyses

In the fixed-effect inverse-variance meta-analysis of the Central Asian and Middle Eastern strata (METAL; 6 152 536 variants; λGC 1.024), *SNCA* was the only genome-wide significant locus, led by rs356182 (G allele: OR 1.35, 95% CI 1.22, 1.48; *P* = 3.9 × 10^−9^), with no between-population heterogeneity (*I*^2^ = 0%; *P*_heterogeneity_ = 0.90) despite differing allele frequencies (0.59 and 0.38; Fig. 3C).

In the fixed-effect meta-analysis additionally including the European stratum (GWAMA; 6 303 491 variants; λGC 1.024), *SNCA* remained genome-wide significant (rs356182; OR 1.32, 95% CI 1.21, 1.45; *P* = 2.3 × 10^−9^; *I*^2^ = 0%), and a second locus reached genome-wide significance at chromosome 1q32, led by rs17016736 in *KCNH1* (OR 1.46, 95% CI 1.28, 1.67; *P* = 2.3 × 10^−8^; Fig. 3D). Effects at rs17016736 were directionally concordant across strata but larger in the European stratum (*I*^2^ = 48.2%; *P*_heterogeneity_ = 0.15). Under the random-effects model, *SNCA* remained genome-wide significant, whereas rs17016736 did not (OR 1.51, 95% CI 1.23, 1.85; *P* = 6.6 × 10^−5^; Supplementary material, ‘Cross-population meta-analysis and heterogeneity’ section, Supplementary Table 3 and Supplementary Fig. 6). The chromosome 12 locus approached but did not reach genome-wide significance in the GWAMA meta-analyses (rs10743448-C: OR 1.90, 95% CI 1.50, 2.40; *P* = 8.3 × 10^−8^; identical in fixed-effect and random-effects models, as *I*^2^ = 0%); for this variant, the meta-analyses included only the Middle Eastern and European strata, because its risk-allele frequency in the Central Asian stratum fell below the minor-allele-frequency threshold of the stratified GWAS (Supplementary material, ‘Cross-population meta-analysis and heterogeneity’ section). In European Parkinson’s disease GWAS, rs17016736 showed only small, nominally significant effects in the same direction (Leonard and colleagues: OR 1.02, *P* = 0.022; Nalls and colleagues: OR 1.08, *P* = 0.023); the 1q32 locus was therefore considered suggestive (Supplementary material, ‘Chromosome 1q32 signal in the cross-population meta-analysis’ section, Supplementary Table 4 and Supplementary Fig. 7A).

### Mixed-model and admixture-aware association analyses

The full-cohort SAIGE analysis of 6259 participants (13 648 159 variants; λGC 1.022) identified genome-wide significant associations at *SNCA*, led by rs356182 (G allele: OR 1.31, 95% CI 1.20, 1.43; *P* = 1.37 × 10^−9^), and at chromosome 12 in *LINC02955*, led by rs10743448 (C allele: OR 1.74, 95% CI 1.45, 2.09; *P* = 2.71 × 10^−9^; imputation *R*^2^ 0.87), with rs78334131 also genome-wide significant (C allele: OR 1.65, 95% CI 1.39, 1.97; *P* = 2.54 × 10^−8^; Fig. 4A and Supplementary Table 5). At *SNCA*, rs356182 and a second genome-wide significant variant, rs28412513 (*P* = 1.74 × 10^−9^), each attenuated below genome-wide significance when conditioned on the other, in GCTA-COJO (*P* = 1.7 × 10^−3^ and 2.1 × 10^−3^) and individual-level analyses (*P* = 5.2 × 10^−5^ and 6.6 × 10^−4^), and GCTA-COJO selected a single signal; the two variants, which have low *r*^2^ (0.17–0.20) but high D′ (0.80–0.90), could not be resolved as independent signals at the current sample size (Supplementary material, ‘Conditional analysis of the *SNCA* locus’ section and Supplementary Table 6).

**Figure 4.**
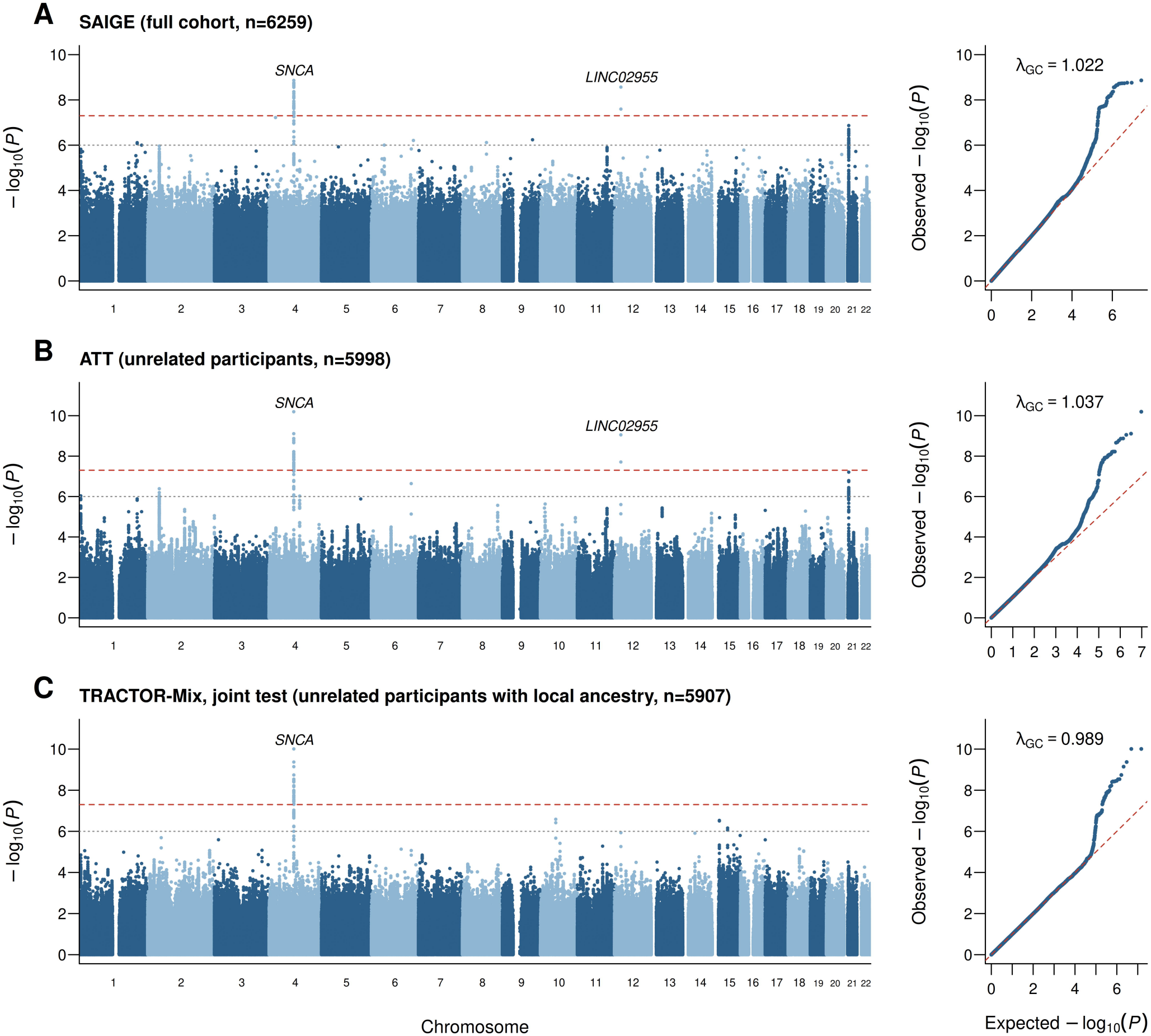
Mixed-model, trend-test and local-ancestry-aware association analyses. Manhattan plots (left) and quantile–quantile plots (right). (**A**) Full-cohort mixed-model analysis with SAIGE in 6259 participants, adjusted for sex, age at recruitment and ten principal components. (**B**) ATT in 5998 unrelated participants, with the same covariates. (**C**) Local-ancestry-aware TRACTOR-Mix analysis (joint test across East Asian, Ashkenazi Jewish, European and South Asian tracts) in 5907 participants. *SNCA* was genome-wide significant in all three analyses, and the chromosome 12 locus (*LINC02955*) in **A** and **B**; per-tract TRACTOR-Mix results are shown in Supplementary Fig. 8. In the Manhattan plots, each point represents a variant at its GRCh38 position; the red dashed line indicates genome-wide significance (*P* = 5 × 10^−8^) and the grey dotted line *P* = 1 × 10^−6^. Quantile–quantile plots compare observed with expected −log_10_(*P*), with the genomic-control factor shown in each panel. Gene labels indicate the nearest annotated gene and do not establish an effector gene. ATT = Cochran–Armitage trend test; λGC = genomic-control factor. Alt text: Three Manhattan plots, each with a quantile–quantile plot, for the full-cohort mixed-model analysis, the Cochran–Armitage trend test and the local-ancestry-aware analysis. SNCA on chromosome 4 crosses the genome-wide significance line in all three analyses, and a peak on chromosome 12 at LINC02955 crosses it in the first two.

The ATT (λGC 1.037) identified genome-wide significant associations only at *SNCA* (rs356182; *P* = 6.4 × 10^−11^) and chromosome 12 (rs10743448; *P* = 8.9 × 10^−10^; Fig. 4B); a suggestive association on chromosome 21 (rs67030148; *P* = 6.2 × 10^−8^) fell just short of this threshold and was not supported in European Parkinson’s disease GWAS (Supplementary material, ‘Chromosome 21 signal in the full-cohort analyses’ section, Supplementary Table 4 and Supplementary Fig. 7B). In TRACTOR-Mix (λGC 0.989 for the joint test), *SNCA* was genome-wide significant in the joint test (lead rs10433953; *P* = 9.8 × 10^−11^) and on European ancestry tracts (T allele: β = 0.63, standard error 0.10; *P* = 1.9 × 10^−9^). The chromosome 12 association did not reach genome-wide significance in TRACTOR-Mix (joint *P* = 5.5 × 10^−6^), but C-allele effects at rs10743448 were in the risk direction on all four modelled tracts (European *P* = 1.9 × 10^−5^; Ashkenazi Jewish *P* = 0.025; South Asian *P* = 0.039; East Asian *P* = 0.17; Fig. 4C, Supplementary material, ‘Mixed-model, trend-test and local-ancestry-aware association analyses’ section and Supplementary Fig. 8). The *SNCA* and chromosome 12 associations were robust to merging West Eurasian tracts and to restricting analyses to high-confidence local-ancestry calls (Supplementary material, ‘Mixed-model, trend-test and local-ancestry-aware association analyses’ section and Supplementary Table 7). An isolated low-frequency association on South Asian tracts at chromosome 9 (rs149291984) was not supported by any other analysis. We prioritised the chromosome 12 association for detailed post-GWAS evaluation because of its consistency across analytical frameworks (Supplementary Fig. 9).

### Concordance with established loci, polygenic scores and *SNCA* fine-mapping

Effect estimates at established Parkinson’s disease risk variants were directionally concordant between CAT-PD and European (Leonard and colleagues), East Asian, multi-ancestry and Latino Parkinson’s disease GWAS (concordance 66.1%–91.7%; Pearson *r* = 0.551–0.927; all one-sided binomial *P* ≤ 0.0092), highest for the multi-ancestry and lowest for the Latino reference set (Fig. 5A–D, Supplementary material, ‘Concordance with previously reported Parkinson’s disease risk variants’ section, including the GWAS of Nalls and colleagues, Supplementary Table 8 and Supplementary Fig. 10).

**Figure 5.**
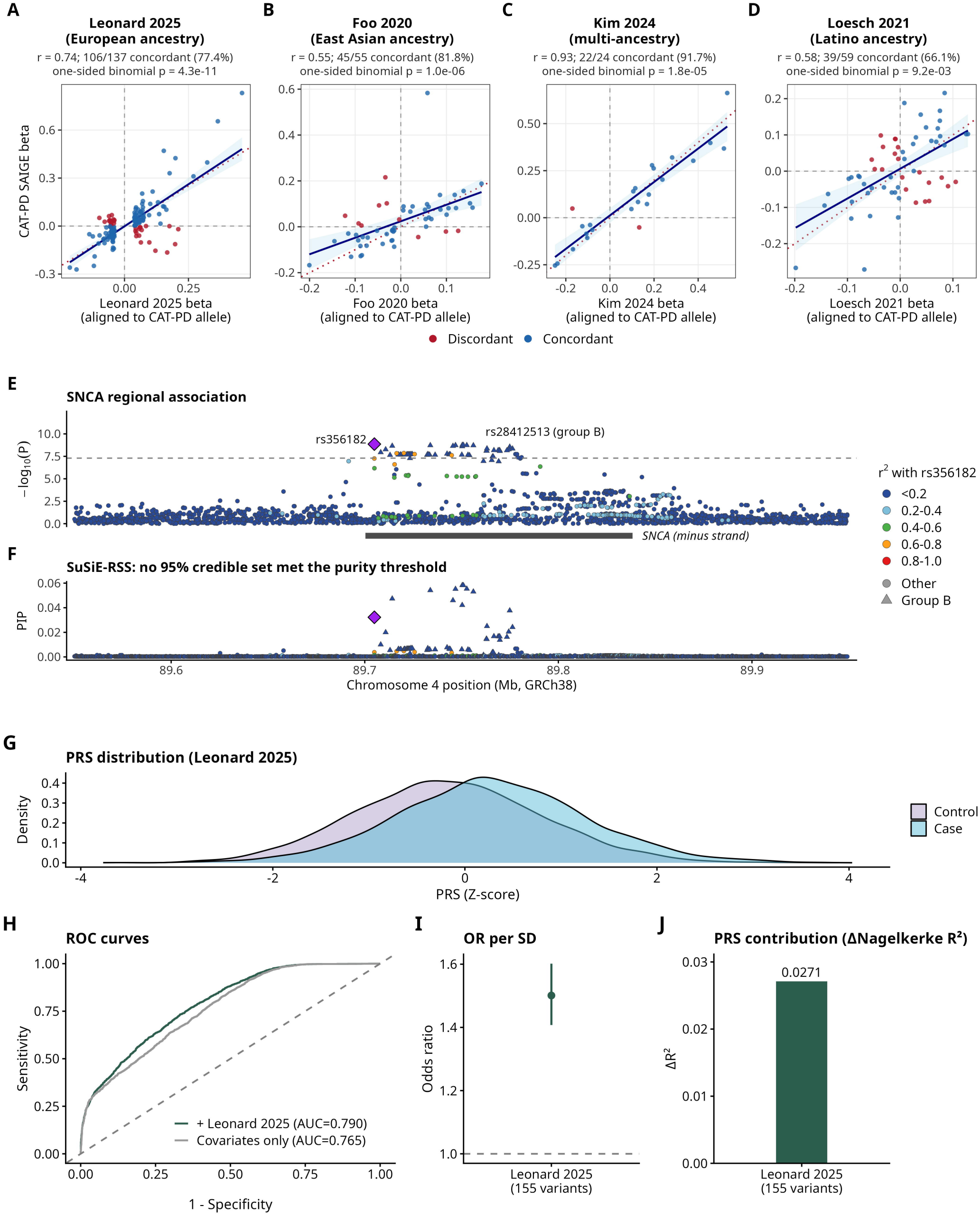
Concordance with published Parkinson’s disease risk variants, fine-mapping of the *SNCA* locus and polygenic risk score. (**A**–**D**) Effect estimates at published Parkinson’s disease risk variants in the CAT-PD SAIGE analysis compared with European (Leonard and colleagues; **A**), East Asian (Foo and colleagues; **B**), multi-ancestry (Kim and colleagues; **C**) and Latino (Loesch and colleagues; **D**) GWAS. Published effects were aligned to the CAT-PD effect allele. Blue points indicate directionally concordant and red points discordant effects; the blue line is the fitted linear regression with its 95% CI, and the red dotted line indicates equal effects. Pearson’s *r*, the number of concordant variants and one-sided exact binomial *P*-values are shown above each panel. (**E**) Regional association (SAIGE) at *SNCA* (chr4:89.55–89.95 Mb, GRCh38). Variants are coloured by *r*^2^ with the lead variant rs356182 (purple diamond), estimated from in-sample LD in the 6259 GWAS participants (imputed dosages residualised on the GWAS covariates); triangles mark a haplotype of 60 variants in near-complete LD (*r*^2^ ≥ 0.8) with rs28412513 (group B; *r*^2^ = 0.19 with rs356182). The dashed line indicates genome-wide significance (*P* = 5 × 10^−8^), and the grey bar shows *SNCA*, transcribed from the minus strand. (**F**) Posterior inclusion probabilities from SuSiE-RSS (up to ten causal effects) using the same in-sample LD; no 95% credible set met the purity threshold (minimum absolute correlation 0.5). (**G**–**J**) Polygenic risk score based on the European Parkinson’s disease loci of Leonard and colleagues (155 variants) in 5998 unrelated participants: Distribution of the standardised score in cases and controls (**G**); ROC curves for the covariate-only model and the model including the score (**H**); odds ratio (95% CI) per SD of the score (**I**); and incremental Nagelkerke *R*^2^ relative to the covariate-only model (**J**). Results for the score based on the loci of Nalls and colleagues are shown in Supplementary Table 9 and Supplementary Figs 11–13. AUC = area under the ROC curve; CAT-PD = Central Asia–Transcaucasia Parkinson’s Disease; CI = confidence interval; GWAS = genome-wide association study; LD = linkage disequilibrium; OR = odds ratio; PIP = posterior inclusion probability; PRS = polygenic risk score; ROC = receiver operating characteristic; SD = standard deviation. Alt text: Multi-panel figure. Panels A to D are scatter plots comparing effect estimates at published Parkinson’s disease risk variants in this cohort with those of four published studies, with most variants showing effects in the same direction. Panel E is a regional association plot at *SNCA*, and panel F shows fine-mapping posterior inclusion probabilities across the region. Panels G to J show the distribution of the polygenic risk score in cases and controls, receiver operating characteristic curves, the odds ratio per standard deviation of the score and the incremental explained variation.

A polygenic score based on the European Parkinson’s disease loci of Leonard and colleagues (155 of 157 variants) was associated with Parkinson’s disease, with similar within-group effects, in the full cohort (OR per SD 1.50, 95% CI 1.41, 1.60; *P* = 6.6 × 10^−35^; Fig. 5G–J) and in the Central Asian (1.53, 95% CI 1.39, 1.69) and Middle Eastern (1.50, 95% CI 1.35, 1.67) subsets, and modestly improved discrimination over demographic and ancestry covariates in each (full cohort: area under the receiver operating characteristic curve 0.765 to 0.790; DeLong *P* = 2.6 × 10^−16^; subsets: DeLong *P* ≤ 1.5 × 10^−5^). Incremental explained variation was 1.4%–2.4% on the liability scale.^51^ Results were similar with a score based on the loci of Nalls and colleagues (Supplementary material, ‘Polygenic risk score analyses’ section, Supplementary Table 9 and Supplementary Figs 11–13).

At the established *SNCA* locus, summary statistics and linkage disequilibrium were consistent (Supplementary Fig. 3), but fine-mapping did not identify the causal variant: Most genome-wide significant variants formed a 60-variant haplotype with rs28412513, only weakly correlated with rs356182 (*r*^2^ = 0.19), and no 95% credible set met the purity threshold in the primary model (Fig. 5E and F, Supplementary material, ‘Fine-mapping of the *SNCA* locus’ section, Supplementary Table 10 and Supplementary Fig. 14). Together with the conditional analyses, these results indicate that the causal variant or variants at *SNCA* could not be resolved at the current sample size.

### Characterisation of the chromosome 12 locus

At chromosome 12, rs10743448 and rs78334131 (*r*^2^ = 0.85) each accounted for the association of the other in reciprocal conditional analyses (individual-level: rs10743448 OR 1.54, *P* = 0.061; rs78334131 OR 1.16, *P* = 0.50), and fine-mapping identified a single 95% credible set containing both variants (posterior inclusion probabilities 0.89 and 0.11; Supplementary material, ‘Conditional analysis of the chromosome 12 locus’ and ‘Fine-mapping of the chromosome 12 locus’ sections, Supplementary Table 6 and Supplementary Fig. 15). Both variants and four others in linkage disequilibrium with rs10743448 (*r*^2^ ≥ 0.7) were intronic to the long non-coding RNA gene *LINC02955*; the nearest protein-coding gene was *ETNK1* (Fig. 6A).

**Figure 6.**
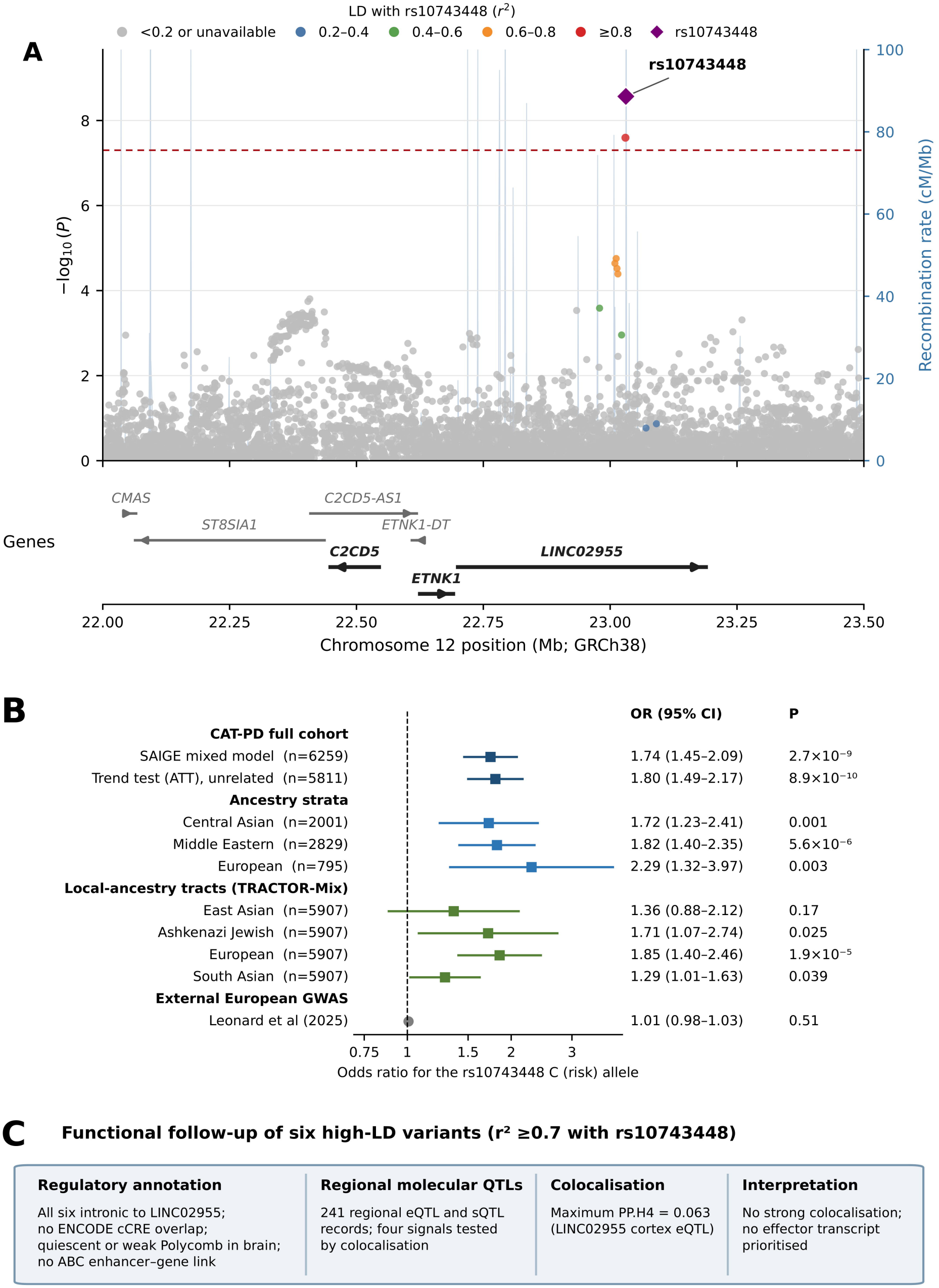
The chromosome 12 association and its functional follow-up. (**A**) Regional association at chromosome 12 in the CAT-PD SAIGE analysis. Variants are coloured by linkage disequilibrium (*r*^2^) with the lead variant rs10743448 (purple diamond), estimated in the CAT-PD genome sequencing reference panel of 4462 unrelated participants. The red dashed line indicates genome-wide significance (*P* = 5 × 10^−8^), and the pale-blue line shows the deCODE sex-averaged recombination rate (GRCh38; capped at 100 cM/Mb). Genes are shown below (GENCODE). (**B**) Odds ratios (95% CI) for the rs10743448 C (risk) allele in the full-cohort SAIGE and ATT analyses, the ancestry strata and the TRACTOR-Mix local-ancestry tracts, and in the European meta-analysis of Leonard and colleagues. n denotes participants with non-missing genotype at rs10743448 in each analysis. Central Asian estimates were obtained by logistic regression of imputed dosages, because rs10743448 fell below the minor-allele-frequency threshold of the stratified GWAS. The CAT-PD analyses share participants and were not combined. (**C**) Summary of functional follow-up of six variants in LD with rs10743448 (*r*^2^ ≥ 0.7): Regulatory annotation, regional brain molecular-QTL interrogation and colocalisation of four QTL signals with the Parkinson’s disease association; PsychENCODE and AlphaGenome analyses are reported in Supplementary Table 12 and Supplementary Fig. 19. ABC = Activity-by-Contact; ATT = Cochran–Armitage trend test; CAT-PD = Central Asia–Transcaucasia Parkinson’s Disease; cCRE = candidate *cis*-regulatory element; CI = confidence interval; eQTL = expression quantitative trait locus; GWAS = genome-wide association study; LD = linkage disequilibrium; OR = odds ratio; PP.H4 = posterior probability of a shared causal variant; QTL = quantitative trait locus; sQTL = splicing quantitative trait locus. Alt text: Three-panel figure for the chromosome 12 locus. Panel A is a regional association plot centred on rs10743448 within *LINC02955*, with nearby genes and the recombination rate. Panel B is a forest plot of odds ratios for the rs10743448 risk allele across the CAT-PD analyses and in a European meta-analysis. Panel C is a summary grid of regulatory annotation, brain molecular quantitative trait locus look-up and colocalisation results for six variants in linkage disequilibrium with rs10743448.

Because the locus was previously unreported, we tested whether it could reflect a technical artefact. It was confirmed with genome-sequencing genotypes in 2904 CAT-PD participants (rs10743448-C OR 1.49, 95% CI 1.17, 1.90; *P* = 1.3 × 10^−3^), array-imputed and sequencing genotypes were 98%–100% concordant, and the association persisted within genotyping BeadChips containing both cases and controls (OR 2.65, 95% CI 1.48, 4.77; *P* = 1.1 × 10^−3^). It was nominally significant in Kazakhstan, Georgia and Azerbaijan (OR 1.79–2.96; *P* ≤ 4.6 × 10^−4^) but not in Armenia (OR 0.91, 95% CI 0.51, 1.65; *P* = 0.77), and the Tajik sample was too small for estimation (Supplementary material, ‘Technical validation of the chromosome 12 association’ section and Supplementary Table 11A). No rarer or population-specific variant on the risk haplotype accounted for the association (Supplementary material, ‘Search for rarer or population-specific tagged variants’ section, Supplementary Table 11B and Supplementary Fig. 16).

However, we could not replicate the association externally: rs10743448 was not associated with Parkinson’s disease in European (Leonard and colleagues^34^: OR 1.01, *P* = 0.51; Fig. 6B), South Asian (Kishore and colleagues^35^: 1.03, *P* = 0.27) or multi-ancestry (Kim and colleagues^36^: 1.03, *P* = 0.36) GWAS, or in GP2 Middle Eastern participants independent of CAT-PD (855 cases, 120 controls; 0.95, 95% CI 0.73, 1.22, *P* = 0.83), in whom the upper confidence limit was below the CAT-PD estimate. The risk-allele frequency in CAT-PD (0.070) was similar to gnomAD^52^ (0.069; Supplementary Table 12), so population-specific rarity does not explain the absence of prior reports.

Our *in silico* functional follow-up did not identify a mechanism. None of the four brain expression-QTL or splicing-QTL signals in the region colocalised with the Parkinson’s disease association (maximum posterior probability of a shared causal variant 0.063), none of the six prioritised variants overlapped an ENCODE candidate regulatory element or an active chromatin state in eight brain epigenomes, and AlphaGenome predicted only negligible effects on chromatin accessibility (≤0.52%; Fig. 6C, Supplementary material, ‘Functional characterisation of the chromosome 12 locus’ section, Supplementary Tables 12 and 13 and Supplementary Figs 17–19). The chromosome 12 locus therefore remains an unreplicated candidate.

## Discussion

To our knowledge, this is the first GWAS of Parkinson’s disease in Central Eurasia, and it draws on the CAT-PD biobank established to make such studies possible. Across 6259 analysed participants from five countries, Parkinson’s disease genetic risk largely mirrored that of previously studied populations: *SNCA* reached genome-wide significance in the primary analysis and in the trend-test, local-ancestry-aware and meta-analyses, established risk variants showed concordant effects, and a European-derived polygenic score was associated with Parkinson’s disease in the full cohort and in the Central Asian and Middle Eastern subsets, with similar within-group effects. A previously unreported association on chromosome 12 withstood extensive technical scrutiny but was not replicated in external datasets.

Efforts to diversify Parkinson’s disease genetics have mostly added single non-European ancestries, pooled them in Europe-dominated meta-analyses or applied local-ancestry methods to recently admixed Latino and South African cohorts.^20,53^ By contrast, Central Eurasia’s East–West admixture is layered: It reflects repeated mixing between neighbouring populations, from ancient to recent times, rather than recent admixture between populations from different continents.^11–14^ Finding that Parkinson’s disease risk in such a population is largely shared with Europeans therefore supports the generalisability of established genetic findings, and the recovery of *SNCA* in every pooled and meta-analytic framework, and in the Central Asian stratum, indicates that our analytical approach can detect genuine susceptibility loci in this setting. The polygenic score had similar effect sizes in the Central Asian and Middle Eastern subsets (odds ratio per SD 1.50–1.53), suggesting that established risk variants retain their combined signal here. Its incremental contribution was modest, however (1.4%–2.4% of variance on the liability scale), and insufficient for individual prediction.

Shared biology did not mean equal detectability. *SNCA* reached genome-wide significance in only one ancestry stratum, the Central Asian, where the risk allele of its lead variant was almost seven times more frequent than in the Middle Eastern stratum (0.41 vs 0.06). In the full cohort the locus was led by rs356182, the index variant reported in European,^3,34^ Latino^20,38^ and African cohorts,^54^ but fine-mapping could not separate it from a partly linked haplotype tagged by rs28412513; experimental evidence points to rs356182 as functional,^55^ which our data support but cannot resolve independently.

We interpret the chromosome 12 association more cautiously. Its technical credentials are strong: It was confirmed with sequencing genotypes, persisted within genotyping BeadChips containing both cases and controls, and was nominally significant in Kazakhstan, Georgia and Azerbaijan, although not in Armenia, where the estimate, based on 208 cases, was imprecise. Rarity does not explain its absence from earlier studies either, since the risk allele has a similar frequency in gnomAD, the risk haplotype has comparable structure in 1000 Genomes, and sequencing revealed no rarer variant behind the signal. Yet GWAS in European, South Asian and multi-ancestry populations, each substantially larger than CAT-PD, found no association, and *in silico* functional analyses of this non-coding region, about 340 kb from the nearest protein-coding gene, identified no mechanism. Until it is tested in independent Central Eurasian cohorts, we regard the locus as a candidate, because residual confounding or chance cannot be excluded. More broadly, in newly studied populations robust technical evidence is necessary but not sufficient, and replication in independent cohorts from the same populations remains the decisive test.

Among the strengths of our study are its treatment of the cohort as admixed rather than excluding its most admixed participants, the use of five complementary association frameworks, sequencing-based validation of the chromosome 12 association and the public release of summary statistics. This study also has limitations. The cohort, although the largest assembled in the region, is modest by current standards and concentrated in Kazakhstan and Georgia. At genome-wide significance, it had 80% power for per-allele odds ratios of about 1.3 or more at a risk-allele frequency of 20% (1.6 at 5%) in the full cohort, and about 1.6 or more in the largest ancestry strata. Population-specific loci of modest effect may therefore have been missed, and most established loci, which have smaller effects, could not be detected individually; this is why we assessed them collectively, through concordance and polygenic scores. Because local-ancestry inference requires relatively unadmixed source populations, the reference panel includes no Central Asian, Middle Eastern or Caucasus groups, and haplotypes were assigned to the most similar reference groups^56^; the associations were robust to alternative assignments, but such labels describe genetic similarity to these groups. Suggestive signals on chromosomes 1q32 and 21 require replication. Rare and monogenic variation, including in *GBA1* and *LRRK2*, and structural and recessive variation were beyond the scope of this common-variant study; these are being analysed in the genome-sequenced cohort and will be reported separately.

Most of these limitations are ones the CAT-PD biobank was built to overcome. With DNA or blood samples from more than 11 000 individuals and recruitment continuing, it will allow a second, substantially larger GWAS, independent replication of the chromosome 12 candidate and a regional reference panel for ancestry inference. Its ongoing longitudinal clinical data, serum, plasma and whole-blood RNA from patients and controls, and fibroblast lines from people with monogenic and genetically unexplained early-onset Parkinson’s disease and atypical parkinsonism, will allow candidate loci to be studied in their native genetic background. As a shared resource, it offers the field a route into a population that Parkinson’s disease genetics has so far missed.

## Data availability

Data used in the preparation of this article were obtained from the Global Parkinson’s Genetics Program (GP2; https://gp2.org) Tier 2 data from GP2 release 12 (https://zenodo.org/records/20932193). Tier 1 data can be accessed by completing a form on the Accelerating Medicines Partnership in Parkinson’s Disease (AMP®-PD) website (https://amp-pd.org/register-for-amp-pd). Tier 2 data access requires approval and a Data Use Agreement signed by your institution.

All code generated for this article, and the identifiers for all software programs and packages used, are available on GitHub (https://github.com/GP2code/cat-pd-gwas) and were given a persistent identifier via Zenodo (https://doi.org/10.5281/zenodo.25344607). Replication packages for all analyses and the genome-wide summary statistics (SAIGE, ATT, TRACTOR-Mix, ancestry-stratified and meta-analyses) are available on Zenodo (https://doi.org/10.5281/zenodo.25311134).

## Acknowledgements

We are deeply grateful to the people with Parkinson’s disease, their families and the control participants in Armenia, Azerbaijan, Georgia, Kazakhstan and Tajikistan who took part in the CAT-PD study and donated samples; this work would not have been possible without them. We thank the clinical and research teams at the 12 recruiting centres, and our UK and international collaborators. The authors thank the UCL IoN Research Computing services and Research Data Storage Service for their assistance. For a complete list of GP2 members see doi.org/10.5281/zenodo.7904831. The authors used Claude (Anthropic; Claude Opus 5.5, accessed through claude.ai) for English-language editing of the manuscript text and cover letter, for editing and auditing analysis code, and for checking the consistency of numbers across the manuscript, supplementary material, tables and figures. The authors directed each use of the tool, reviewed and verified all of its output, and take full responsibility for the content of the manuscript.

## Supplementary material

Supplementary material is available online.

## Appendix 1

**Global Parkinson’s Genetics Program (GP2) members**

Traki Benhassine, Mohamed Sofiane Bouchetara, Yasser Mecheri, Andrea Bril, Blas Couto, Carlos Matias López Razquin, Cesar Luis Avila, Dario Sergio Adamec, Elena Avale, Emilia M Gatto, Enio Alejandro Yabur Carranza, Federico Capparelli, Florencia Nicole Wainberg, Griselda Judith Alvarado, Juan Pablo Diaz Rearte, Lucía Wang, Luciana Rojas Vazquez, Marcela Susana Tela, Marcelo Kauffman, Marcelo Merello, Maria Fernanda López, Maria Valentina Muller, Nahuel Fonseca, Valentin Selvaggi, Samson Khachatryan, Zaruhi Tavadyan, Amanda Lim, Amanda Willis, Carolyn Sue, Catriona Mclean, Christine Wools, Claire E Shepherd, Denise Howting, Dennis Yeow, Fangyuan Cao, Hugo Morales Briceño, Jack David Price, John O’Sullivan, Kathy H. C. Wu, Keren Aliza Weiss, Kishore Kumar, Laura Ivete Rudaks, Lewis M Singleton, Luis M. García-Marín, Mary-Anne Young, Melina Ellis, Michel Tchan, Miguel E. Rentería, Natalia Soledad Ogonowski, Nicholas G. Martin, Pak Leng Cheong, Robert Arthur Wilcox, Ryan L Davis, Santiago Diaz Torres, Simon Rowe, Steven He, Sue-Faye Siow, Sulev Koks, Thomas Kimber, Victor Flores Ocampo, Zuriel Tonatiuh Ceja De la Cruz, Abubaker Ibrahim, Alexander Zimprich, Ambra Stefani, Magdalena Wildt, Merve Aktan Süzgün, Qi Tang, Kanan Jafarov, Sughra Guliyeva, Imran Sarker, David Crosiers, Erick Gonzalez Delgado, Artur F. Schumacher-Schuh, Bruno Lopes Santos-Lobato, Carlos Rieder, Carolina Candeias da Silva, Daniel Teixeira-dos-Santos, Dayany Leonel Boone, Grace Helena Letro, Henrique Ballalai Ferraz, Ingrid Lorena da Silva Gomes, Juan Sebastián Sánchez León, Lucas Faria Costa, Maira Rozenfeld Olchik, Mariana Cavalcanti Costa, Pedro Braga Neto, Sarah Camargos, Vanderci Borges, Vitor Tumas, Anthony Lang, Carmela Tartaglia, Edward Fon, Ivan Martinez-Valbuena, Konstantin Senkevich, Meron Teferra, Oury Monchi, Robert Thibault, Ziv Gan-Or, Alicia Colombo, Ana Belen Miranda Cortes, Bastián Gonzalo Guzmán Soto, Benjamin Pizarro Galleguillos, Boris Lucero, Carlos Hernandez, Eduardo Pérez Palma, Elias Fernandez-Toledo, Floria C. Pancetti, Francisca Canals, José Manuel Fernández, Juan Cristobal Nuñez Fuster, Lorena Hudson Aros, M. Leonor Bustamante, Marcelo Miranda, María Eugenia Contreras Pinto, María Teresa Muñoz-Quezada, Patricio Alejandro Olguín Aguilera, Pedro Chana-Cuevas, Samuel Jorquera, Beisha Tang, Germaine Hiu-Fai Chan, Huifang Shang, Jifeng Guo, Nancy Ip, Nelson Yuk-Fai Cheung, Phillip Chan, Piu Chan, Wei Luo, Xiaopu Zhou, Zhenhua Liu, Beatriz Muñoz Ospina, Carlos Velez-Pardo, David Antonio Pineda-Salazar, David Fernando Aguillon Niño, Eliana Pineda Mateus, Gonzalo Arboleda, Jorge Orozco, Karen Lizzette Velasquez Mendez, Marlene Jimenez-Del-Rio, Sonia Moreno Masmela, Tatiana Lopez-Gonzalez, Valentina Quintana Peña, Alvaro Hernandez, Jaime Fornaguera Trías, Roger Rodriguez Monge, Eugenia Tsoma, Per Borghammer, Alpher Perez Arias, Ernestina Castro Salazar, Rossy Cruz Vicioso, Carlos Rodriguez-Alarcon, Ali Shalash, Asmaa Helmy, Aya Elkordi, Mohamed Essam, Mohamed Salama, Yara Salah, Walaa Ahmed Kamel Elsayed, Oscar Peña-Rodas, Susana Lissette Peña Martínez, Tatiana Ascencio, Eskindir Jembere, Samuel Zerihun Tsefaye, Seblewongel Asmare Seyoum, Seid Ali Gugssa, Tsehayneh Kelemu, Yared Z. Zewde, Alexandra Durr, Alexis Brice, Alizé Chalançon, Amelie Bernardo, Anais Raud, Avigaelle Abitbol, Aymeric Lanore, Bertrand Degos, Christine Brefel-Courbon, Carole Dongmo-Kenfack, Cécile Galléa, David Grabli, Luc Defebvre, Dijana Petrovska, Elodie Hainque, Eve Benchetrit, Fanny Mochel, Farid Ichou, Florence Cormier-Dequaire, François Tison, Graziella Mangone, Guillaume Cogan, Isabelle Arnulf, Jean-Christophe Corvol, Jean-Luc Houeto, Laetitia Jeancolas, Louise-Laure Mariani, Ludmila Jornea, Manon Gomes, Marie Vidailhet, Marie-Alexandrine Glachant, Marie-Odile Habert, Marion Houot, Mathieu Anheim, Mickael Le, Nadya Pyatigorskaya, NS-PARK Consortium, Olivier Rascol, Fabienne Ory-Magne, Pauline Dodet, Philippe Damier, Pierre Pouget, Poornima Menon, Rahul Gaurav, Romain Valabregue, Samir Bekadar, Sara Sambin, Smaranda Leu Semenescu, Sophia Loiodice, Stéphane Lehericy, Stéphane Thobois, Stephanie Carvalho, Suzanne Lesage, Sylvie Forlani, Christelle Tesson, Tymothée Poitou, Virginie Czernecki, Yves Agid, Alexander Tsiskaridze, Irine Khatiashvilli, Maia Beridze, Mariam Kekenadze, Mariam Mshvenieradze, Mariami Goletiani, Marika Megrelishvili, Shorena Vashadze, Sophia Sopromadze, Alexander Balck, Ana Westenberger, Anastasia Illarionova, Andre Fienemann, Ann-Kathrin Hauser, Bernhard Haslinger, Brit Mollenhauer, Carolin Gabbert, Christian Beetz, Christine Klein, Christoph Westenberger, Claudia Schulte, Daniela Berg, Dominic Gosejacob, Eva Schäffer, Eva-Juliane Vollstedt, Florian Wegner, Franziska Hopfner, Günter Höglinger, Harutyun Madoev, Inke König, Isabel Wurster, Joanne Trinh, Karl Heilbron, Kathrin Brockmann, Katja Lohmann, Kirsten Zeuner, Krishnakumar Kandaswamy, Lara M. Lange, Manu Sharma, Martin Klietz, Matthias Höllerhage, Michael Sommerauer, Nils Schroeter, Norbert Brüggemann, Peter Bauer, Rand Mousseli, Sana Hrir, Sebastian Schade, Sergiu Groppa, Steffen Paschen, Teresa Kleinz, Theresa Lüth, Thomas Gasser, Wenhua Sun, Zih-Hua Fang, Albert Akpalu, Andrew Jacobs Bilson, David Brodie-Mends, Elikem Ame-Bruce, Enoch Agbenyegah, Fiifi Duodu, Fred Stephen Sarfo, Freda Dodd-Glover, Kodwo Nkromah, Mary Wetani Agoriwo, Michael Ampofo, Momodou Cham, Richard Boateng, Ruth Laryea, Solomon Gyabaah, Stephen Deh, Vida Obese, William Kudzi, Cleanthe Spanaki, Efthymios Dadiotis, Foivos S. Kanellos, Georgia Xiromerisiou, Georgios Hadjigorgiou, Ioannis Dagklis, Ioannis Tarnanas, Iro Boura, Spyridon Konitsiotis, Leonidas Stefanis, Lina Florentin, Maria Stamelou, Konstantinos Tsamis, Alex Medina, Eduardo Jose Ponce Murillo, Evelin Álvarez Herrera, Glenda Oliva Fuentes, Heike Hesse Joya, Reyna M. Durón, Astros Th. Skuladottir, Hreinn Stefansson, Kari Stefansson, Vala Palmadottir, Asha Kishore, Divya Kp, Pramod Pal, Prashanth Lingappa Kukkle, Roopa Rajan, Rupam Borgohain, Surbhi Jain, Amanda Tiksnadi, Arthur Hendrik Philips Mawuntu, Ayu Nurdiantika Sari, Dyah Tunjungsari, Fitri Abdat, Frandy Susatia, Glory Gelarich Simanjuntak, Herlyani Khosama, Maula N Gaharu, Widi Widowati, Wiwit Ida Chahyani, Mehri Salari, Avner Thaler, Noa Bregman, Tamara Shiner, Alberto Imarisio, Andrea Quattrone, Anna De Rosa, Arianna Manini, Caterina Galandra, Enrico Bagnoli, Enza-Maria Valente, Fulvio D’Abrusco, Grazia Annesi, Ilaria Palmieri, Jacopo Spagliardi, Jolanda Buonocore, Lucilla Parnetti, Mariangela Orlando, Marina Picillo, Maxine Paige Pritchett, Michele Terzaghi, Micol Avenali, Monica Gagliardi, Nicola Ticozzi, Paola Dimartino, Radha Procopio, Roberta Bovenzi, Roberto Cilia, Rosangela Ferese, Tommaso Schirinzi, Etsuro Nakanishi, Kazuto Tsukita, Kensuke Daida, Manabu Funayama, Nobutaka Hattori, Tomotaka Shiraishi, Aigerim Utegenova, Aigul P. Yermagambetova, Sagynysh Akper, Darkhan Akzhol, Alima A. Khamidulla, Aliya Muratbaikyzy, Altynay Talgatkyzy, Aziza Mukasheva, Bagzhan Syzdykova, Chingiz Shashkin, Dinara Alzhanova, Gulnar B. Kabdrakhmanova, Gulnaz Kaishibayeva, Gulsana Mussagaliyeva, Guzel Shiderova, Aigul Orynbekovna Kaysarbekova, Kuanysh Muratuly, Nazira Zharkinbekova, Aigul Sadenova, Gulnara Saidakhmetova, Saltanat Abdraimova, Seitzhan Aidarov, Talgat Khaibullin, Raushan Tautanova, Vadim Akhmetzhanov, Zeynep Mantay, Serzhan Zhanadilov, Zhanybek Myrzayev, Zhanylsyn U. Urasheva, Mariyam Zholdybayeva, Alfred Githuka, Brenda Mghendi, Charles Newton, Dilraj Sokhi, Jamila Nambafu, Juzar Hooker, Martha Pambo, Mercy Atieno, Millicent Parsimei, Sylvia Mwamba, Symon Kariuki, Aisuikum Abdumalikova, Aliia Mukhanova, Aziza Dalbaeva, Batma Sattarova, Begimai Sovetbekova, Cholpon Shambetova, Gulmira Zhamilova, Mukhammadiusuf Abdykadyrov, Nargiza Atambekova, Nurayim Beishembieva, Sabina Baltabaeva, Saule Temirbaeva, Shokhista Artyshova, Zhumagul Osmonova, Zhyldyz Imanalieva, Fouad Khoury, Gintare Baranauskiene, Patrick May, Rejko Krüger, Zied Landoulsi, Nomena Rasaholiarison, Ahmad Shahir Bin Mawardi, Ai-Huey Tan, Azlina Ahmad-Annuar, Joshua Chin Ern Ooi, Kai-Shi Lim, Khairul Azmi Ibrahim, Norlinah Mohamed Ibrahim, Nor Azian Abdul Murad, Shahrul Azmin, Shen-Yang Lim, Thien Thien Lim, Tzi Shin Toh, Wael Mohamed, Yi Wen Tay, Yuen Kang Chia, Alejandra E. Ruiz-Contreras, Alejandra Lázaro-Figueroa, Alejandra Medina Rivera, Amin Cervantes-Arriaga, Ana Paula Angulo Arrieta, Araliz Puente, Daniel Martinez-Ramirez, Dante Bernardo Oropeza Canto, Diana Náfate Wences, Edith Janeth Gaspar Martínez, Edwin Roberto Ramírez-Benítez, Eugenia Morelos Figaredo, Ingrid Estrada-Bellmann, Karina Cruz-Santillán, Karla Salinas Barboza, Mayela Rodríguez-Violante, Nadia Alejandra Gandarilla Martinez, Nancy Monroy Jaramillo, Paula Reyes-Pérez, Rodolfo Solís-Vivanco, Sarael Alcauter, Bayasgalan Tserensodnom, Khosbayar Tulgaa, Oyujin Ulziibaatar, Ahmed Bouhouche, Mossafa Hossain, Aseem Bhattarai, Rajeev Ojha, Ravi Raj Timasina, Sujata Baidya, Sumit Shahi, Bart Van De Warrenburg, Bas Bloem, Lisette Charbonnier, Sirwan Khalid Lefta Darweesh, Wilma Van De Berg, Christina Buchanan, Daniel Jeremy Myall, John C. Dalrymple-Alford, Joseph Donnelly, Tim J. Anderson, Toni L. Pitcher, Abdullahi Ibrahim, Adebimpe Ogunmodede, Adedunni Olusanya, Alero Nnama, Ayodapo Oyeleye, Charles Achoru, Chiamaka Okereke, Cyril Erameh, Daniel Ezuduemoih, Emmanuel Iwuozo, Erica Ikwenu, Ernest Nwazor, Ewere Marie Ogbimi, Fadimatu Sa’Ad, Fatimah Abdulai, Francis Odiase, Francis Ojini, Francisca Nwaokorie, Frank Imarhiagbe, Funmilola Taiwo, Gerald Onwuegbuzie, Godwin Osaigbovo, Ismaila Ishola, Kolawole Wahab, Lukman Owolabi, Morenikeji Komolafe, Njideka Okubadejo, Nkechi Obianozie, Nosakhare Osemwegie, Oladunni Abiodun, Olajumoke Oshinaike, Olanike Odeniyi, Oluwadamilola Ojo, Osigwe Agabi, Paul Nwani, Raymond Owolabi, Roosevelt Anyanwu, Rufus Akinyemi, Sani Abubakar, Shyngle Oyakhire, Simon Izuchukwu Ozomma, Uchechi Agulanna, Wemimo Alaofin, Ellen Hoven Maurtveten, Ingeborg Haugesag Lie, Jodi Maple-Grødem, Lasse Pihlstrøm, Manuela Tan, Natasha Demic, Nils Stenvågnes Hauff, Solveig E J Dalbro, Muhammad Ilyas, Shoaib Ur-Rehman, Cintia Margoth Armas Puente, Julia Esther Rios Pinto, Mario Cornejo-Olivas, Maryenela Illanes-Manrique, Nicanor Mori Quispe, Luis Torres, Ben Anthony A. Lopez, Gerard Saranza, Maria Leila Doquenia, Raymond Rosales, Roland Dominic G. Jamora, Agata Gajos, Jaroslaw Dulski, Michał Schinwelski, Ana Luisa da Costa Andre, Tiago Fleming Outeiro, Tuane Cristine Ramos Gonçalves Vieira, Anna Gareeva, Elena Iakovenko, Irina Gilyazova, Cesarina L. Torres Vásquez, Bashayer Al Mubarak, Muhammad Umair, Nada Abdullah Altassan, Andona Milovanović, Nataša Dragašević Mišković, Elaine Chew, Eng-King Tan, Jia Nee Foo, Alexandra Lackova, Kristina Kulcsarova, Matej Skorvanek, Miriam Ostrozovicova, Tatiana Svorenova, Vesna van Midden, Ferzana Hassan Amod, Jonathan Carr, Kathryn Step, Nikita Pillay, Riaan Van Coller, Soraya Bardien, Saiesha Dindayal, Beomseok Jeon, Han-Joon Kim, Jee-Young Lee, Joowon Jang, Jung Hwan Shin, Ryul Kim, Yun Joong Kim, Alba Pascual-Rodríguez, Alejandro Salguero Oviedo, Alex Menendez, Alicia Garrido, Alicia Gómez Pascual, Almudena Sánchez-Gómez, Ana Castellano Guerrero, Anna López Carrasco, Antonio Canepa, Antonio Cristobal Luque Ambrosiani, Astrid Daniela Adarmes Gómez, Beatriz Caton, Belen Alonso, Celia Painous Marti, Cristina Pérez Calvo, Daniel Alcolea, Daniel Macías García, David Adamuz, Dolores Buiza Rueda, Elena Ojeda Lepe, Esteban Muñoz, Esther Cubo, Ignacio Alvarez, Ignacio Illán Gala, Irene Gómez-Gregoris, Isabel Villanueva, Janet Hoenicka, Jessica Rivadeneyra, Jorge Diaz-Hurtado, Jorge Hernández-Vara, José Matías Arbelo González, Juan Carlos Martínez Castrillo, Katrin Beyer, Laia Muñoz Llahuna, Lara Paredes, Laura Gómez-Cuadrado, Laura Melgarejo Martínez, Laura Muñoz Delgado, Lola J. Díaz-Feliz, Lorena Clavijo Jiménez, Lydia Vela-Desojo, Manuel Menendez-Gonzalez, Manuela San Eufrasio Martínez, Maria J Marti, Maria Teresa Periñan, Marina Mata, Mario Ezquerra, Marta Bonilla Toribio, Michele Matarazzo, Miguel Martín-Bórnez, Natalia Lopez, Oriol De Fabregues, Oriol Dols-Icardo, Pablo Mir, Pau Pastor, Pilar Gómez Garre, Rafael Díaz Belloso, Rocio Barros, Rocío Pineda Sánchez, Ruben Fernandez-Santiago, Sergio García Díaz, Silvia Enriquez, Silvia Jesus Maestre, Sofia López-Marin, Susanna Jiménez-Román, Yaroslau Compta, Ajantha Keshavaraj, Arjuna Fernando, Bimsara Sajotha Nalin Senanayake, Darshana Dias Wijegunasinghe, Darshana Sirisena, Gamini Karapitiya Pathirana, Gamini Pathirana, Manjula Caldera, Muhammed Saamir Mohideen, Ruwani Wijeyekoon, Senaka Bandusena, Thashi Chang, Inas Elsayed, Sarah El-Sadig, Josefin Malmberg, Kajsa Atterling Brolin, Maria Swanberg, Per Svenningsson, Christiane Zweier, Deborah Bartholdi, Gerd Tinkhauser, Jonas Ihle, Katrin Bahlke, Paul Krack, Chin-Hsien Lin, Hsiu-Chuan Wu, Pin-Shiuan Chen, Ruey-Meei Wu, Yihru Wu, Yung-Tsai Chu, Manizha Ganieva, Maksudjon Isrofilov, Lola Nazirmadovna Tolibova, Brighton Mushengezi, Declare Mushi, Jane Rogathi, Jojet Josephat, Kigocha Okengo, Marieke Dekker, Philip Adebayo, Sarah Urasa, Praween Lolekha, Amine Rachdi, Chokri Mhiri, Mouna Ben Djebara, Fatma Nabli Fatnassi, Rania Zouari, Rim Amouri, Samia Ben Sassi, Zakaria Saied, A. Nazlı Başak, Aysegul Gunduz, Basar Bilgic, Bedia Samanci, Binnur Çelik, Gençer Genç, Gulcin Benbir Senel, Haşmet Hanağasi, Muhittin Cenk Akbostancı, Murat Emre, Özgür Öztop Çakmak, Rezzak Yilmaz, Sibel Ertan, Alisa Bondarieva, Alla Cherkez, Anastasiya Romanyuk, Yuriy Chomolyak, Iryna Halushko, Marharyta Strukova, Hanna Palahuta, Kateryna Karpinska, Kateryna Tarianyk, Lada Hrytchenko, Liliia Haranych, Liudmyla Maksymova, Ella Medianska, Nataliia Tereshchenko, Nazarii Kalynovych, Oksana Borysenko, Olena Kripchak, Pavlo Marushchenko, Ruslan Svistilnik, Svyatoslav Meshkov, Taras Voloshyn, Tatyana Slobodin, Vitalina Bashynska, Svitlana Zahynailo, Alan King Lun Liu, Alastair J Noyce, Alexandra Zirra, Amy Hicks, Andrew C Robinson, Anette Schrag, Angus D Macleod, Anisa Shahid, Anthony Schapira, Ashvin Kuri, Brook Huxford, Camille Carroll, Carl Counsell, Caroline Budu, Caroline Williams-Gray, Catherine Dotchin, Charlotte Andrews, Charlotte Dore, Christian Lambert, Christopher Morris, Claire MacIver, Cristina Simonet, David Andrew Gallagher, David Burn, David Menassa, Deborah Attuah, Diane Margaret Aimee Swallow, Donald Grosset, Eduardo De Pablo-Fernández, Eleanor J. Stafford, Ellen Camboe, Emily Navarro-Jones, Erika Lam, Essa Bhadra, Faith Zainab Tuma, Faiza Durrani, Federico Roncaroli, Hamin Lee, Harneek Chohan, Henry Houlden, Huw R Morris, Isar Nassiri, Jennifer Brady, Jeremie Nsengimana, John Hardy, Joshua Luc Isherwood Frost, Julia Greenland, Kailash Bhatia, Kamalesh Dey, Kasturi Saha, Kathryn Peall, Kawmadi Wasundera Gunawardena, Kin Ying Mok, Kristijan D. Jovanoski, Lachlan Gilchrist, Laura Parkkinen, Laura Pérez-Carbonell, Laura Smith, Laura Ternent, Lesley Yue Wu, Livia Civitelli, Lynn Rochester, Marco Toffoli, Marta Camacho, Marte Jensen, Matilda Lily Fenn, Matthew Breckons, Michele Hu, Mina Ryten, Miriam Schaepers, Natasha Fothergill-Misbah, Nicholas Wood, Nigel Williams, Nolia Lumley, Oiher Serrano-Asensio, Olaitan Okunoye, Omotola Thomas, Petra Proitsi, Johannes Attems, Raquel Real, Rauan Kaiyrzhanov, Rhiannon Laban, Richard Morton, Richard Walker, Rimona Weil, Riona Fumi, Roger Barker, Ruby Lathey, Sankeith Kirubakaran, Sasivimol Virameteekul, Seth Love, Shafaq Hussain-Ali, Sheena Waters, Silvia del-Din, Simona Jasaityte, Solomiia Bandrivska, Sophie Meyer, Spencer Finch, Steve Gentleman, Sumit Dey, Tatiana Georgiades, Tessa Du Toit, Thomas Foltynie, Thomas Warner, Tyra Douglas, Valentina Escott-Price, Yasin Okkaoglu, Yen Tai, Yoana Kordovska, Elena M. Dieguez, Víctor E. Raggio Risso, Adrienne M. Keener, Alexander Blanski, Alyssa Johansson, Alyssa O’Grady, Amanda Schneeweis, Andrew B Singleton, Andrew K. Sobering, Andrew Nader Ameri, Angel Vinuela, Anne-Marie Wills, Ariane Park, Ashley Rawls, Audrey Strongosky, Ba Thong Nguyen, Beate Ritz, Bernabé Bustos, Bernadette Siddiqi, Bradford Casey, Bradley Boeve, Brandon R Barton, Brian Fiske, Brooke E. Hjelm, Bruce Chase, Cabell Jonas, Camilla Kilbane, Carlos Cruchaga, Cassandra Barrett, Chad Shaw, Chantale Branson, Charles H. Adler, Chatkaew Pongmala, Christina Missler, Christine Cooper, Christine Swanson-Fischer, Christopher W. Hess, Claire Wegel, Conor Hennessey, Cornelis Blauwendraat, Cyrus Zabetian, Dan Vitale, Dana Lewis, Dana Sugar, Daniel C. Rohrer, Daniel Weintraub, David A Hafler, Debi Brooks, Deborah Hall, Devin Sharp, Ejaz A. Shamim, Ekemini Riley, Elizabeth Disbrow, Emily Hill, Emily Waldo, Erica Bell, Erika Driver-Dunckley, Erin Foster, Erin Furr Stimming, Erin Voss, Erin Williams, Fariha Jamal, Felipe Duarte-Zambrano, Geidy E. Serrano, Gist Croft, Hampton Leonard, Haydeh Payami, Hirotaka Iwaki, Holly A. Shill, Honglei Chen, Ignacio Juan Keller Sarmiento, Ignacio Mata, Ileana Lorenzini, Ivan Guan, James B Leverenz, James C. Beck, James F. Morley, Jared Taylor, Jared Williamson, Jeanne Shalwitz Feuerstein, Joann Harnar, John Crary, Jonggeol Jeff Kim, Joseph F. Quinn, Joseph Jankovic, Joshua Shulman, Julia Staisch, Kaileigh Murphy, Kalea Colletta, Kali Burke, Kamalini Ghosh Galvelis, Karen Nuytemans, Karin Mente, Karl Kieburtz, Katerina Markopoulou, Kendall Van Keuren-Jenson, Kenneth Marek, Kenny Thai, Kristin S. Levine, Krutika Patel, Kurt Farrell, Lana M. Chahine, Laura Ibanez, Laurel Screven, Lauren Ruffrage, Lietsel Jones, Lisa Shulman, Lisa Voltolina, Luc Desnoyers, Luca Marsili, Madeline Klinger, Maggie Kuhl, Mahesh Padmanaban, Malika Faouzi, Mariam Isayan, Marissa Dean, Mary B Makarious, Matt Farrer, Matt Hammer, Meagen Salinas, Megan J. Puckelwartz, Mélise Edwards, Melissa Nirenberg, Michael Henderson, Michael Preston, Michael Rose, Michiko Bruno, Miguel Inca Martinez, Mike A. Nalls, Mohamed Elkasaby, Nabila Dahodwala, Naomi Louie, Natalia Chunga, Natalia P. Rocha, Nathan Pankratz, Niccolò Emanuele Mencacci, Nicolaas I. Bohnen, Nicole Kuznetsov, Oswaldo Lorenzo-Betancor, Owen A. Ross, Peter Heutink, Prabesh Kanel, Rachel Saunders-Pullman, Randy Schekman, Robert L White III, Roger Albin, Roshni Abee Patel, Roy Alcalay, Ruth Walker, Ryan Pfingst, Sandra L Kletel, Sarah Pirio Richardson, Scott Norris, Serena Fong, Shalini Padmanabhan, Shannon Ballard, Shannon M. Kilgore, Shannon M. Sullivan, Sheila Nanaama Yeboah, Shivika Chandra, Shreya Menon, Shyamal Mehta, Sidra Aslam, Sohini Chowdhury, Sonya Dumanis, Spencer Grant, Steven Lubbe, Stewart A Factor, Suzanne Judd, Tao Xie, Tatiana Foroud, Thiago Peixoto Leal, Thomas Beach, Thomas F Tropea, Todd Sherer, Un Kang, Vanessa Hinson, Vibhash Sharma, Victoria Klee, Vidhu Agarwal, Vikas Kotagal, Vikas Singh, Whitley Aamodt, Xin (Nicole) Lu, Zach Chaney, Zbigniew K. Wszolek, Duan Nguyen, Ha Ngoc Le Uyen, Khang Vo, Lam Hoang Son, Nguyễn Thái Thuỳ Ngân, Tai Ngoc Tran, Toan Nguyen, Vinh Thanh Nguyen, Masharip Atadzhanov

