## Supplementary Material for "Parkinson’s disease in Central Asia and the South Caucasus: biobank and genome-wide association study"

### Contents


**Supplementary methods**

**Supplementary results**

**Supplementary tables** (provided as separate Excel files)

Supplementary Table 1 Participating centres in the CAT-PD study

Supplementary Table 2 CAT-PD biobank holdings as of November 2026

Supplementary Table 3 Lead variants at SNCA, chromosome 1q32 and chromosome 12 in the ancestry strata and cross-population meta-analyses

Supplementary Table 4 Suggestive association signals on chromosomes 1q32 and 21 across CAT-PD analyses and in European data

Supplementary Table 5 Lead variants at genome-wide significant loci across CAT-PD association analyses

Supplementary Table 6A Conditional analyses of the SNCA and chromosome 12 association regions

Supplementary Table 6B SNCA linkage-disequilibrium documentation and source-verification status

Supplementary Table 7A Local-ancestry sensitivity analyses of the conditional TRACTOR-Mix lead-variant associations at chromosome 12 and SNCA

Supplementary Table 7B Certainty of local-ancestry assignments at the lead loci

Supplementary Table 8 Concordance of CAT-PD effect estimates with published Parkinson’s disease risk variants

Supplementary Table 9 Performance of European-derived polygenic risk scores in CAT-PD

Supplementary Table 10 Posterior inclusion probabilities at the SNCA locus under the primary and sensitivity fine-mapping models

Supplementary Table 11 Technical validation of the chromosome 12 association and search for rarer or population-specific tagged variants

Supplementary Table 12 Integrated functional evidence for six variants in linkage disequilibrium with rs10743448 at the chromosome 12 locus

Supplementary Table 13 Regional brain molecular-QTL look-up and colocalisation at the chromosome 12 locus


**Supplementary figures**


Supplementary Figure 1 Participant flow and quality control in the CAT-PD genome-wide association study

Supplementary Figure 2 Genotype processing, ancestry inference and association analyses

Supplementary Figure 3 Consistency between summary statistics and in-sample linkage disequilibrium at SNCA and chromosome 12

Supplementary Figure 4 Principal components by country of recruitment

Supplementary Figure 5 Mean local ancestry proportions along the autosomes

Supplementary Figure 6 Random-effects meta-analysis of the Central Asian, Middle Eastern and European ancestry strata

Supplementary Figure 7 Regional association at the suggestive chromosome 1q32 and 21 signals

Supplementary Figure 8 Local-ancestry-aware association analyses by ancestry tract

Supplementary Figure 9 Odds ratios for the chromosome 12 and SNCA risk alleles across CAT-PD association analyses and in European data

Supplementary Figure 10 Concordance of CAT-PD effect estimates with those of Nalls and colleagues

Supplementary Figure 11 Polygenic risk scores in the full cohort

Supplementary Figure 12 Polygenic risk scores in the Central Asian subset

Supplementary Figure 13 Polygenic risk scores in the Middle Eastern subset

Supplementary Figure 14 Fine-mapping of the *SNCA* locus across the full analysis window

Supplementary Figure 15 Fine-mapping of the chromosome 12 locus

Supplementary Figure 16 Regional association at the chromosome 12 locus with genome sequencing genotypes

Supplementary Figure 17 Regulatory and molecular-QTL annotation of the chromosome 12 locus

Supplementary Figure 18 Regional comparison of the chromosome 12 Parkinson’s disease association with brain molecular quantitative trait loci

Supplementary Figure 19 AlphaGenome predictions for the six prioritised chromosome 12 variants

Supplementary references


### Supplementary methods

### Study design and participants

The Central Asia–Transcaucasia Parkinson’s Disease (CAT-PD) Consortium was established to build a harmonised, longitudinal biobank and to study the genetic basis of Parkinson’s disease and atypical parkinsonism in populations of Central Eurasia that have been poorly represented in previous genetic studies.[1] Since 2022, participants have been recruited at 12 neurology and movement disorders centres in Armenia, Azerbaijan, Georgia, Kazakhstan and Tajikistan (Supplementary Table 1); recruitment is ongoing. The present study included Parkinson’s disease cases and controls recruited between 2022 and 2025. Cases in the present study were adults aged 18 years or older with Parkinson’s disease diagnosed by a neurologist or movement disorders specialist according to the 2015 Movement Disorder Society clinical diagnostic criteria.[2] Controls were recruited through the participating centres from the same geographical populations and comprised unaffected spouses accompanying patients and unaffected, unrelated individuals older than 50 years; people with a neurodegenerative condition, major psychiatric illness or a family history of neurodegenerative disease were not eligible as controls. In Georgia, controls were recruited over the same period as cases from outpatient clinics, community volunteers and patients' spouses and were screened for these criteria by questionnaire; the higher ratio of controls to cases there (Table 1) reflects greater capacity for control recruitment at the Georgian centres. Because 351 controls were younger than 50 years, all analyses were adjusted for age, and associations and polygenic scores were re-estimated after excluding controls younger than 40 or 55 years, with materially unchanged results (rs356182: OR 1.32–1.34; rs10743448: OR 1.69–1.78; polygenic score OR per SD 1.49–1.53). Individuals with atypical parkinsonism, dementia or other diagnoses recruited to the wider CAT-PD programme were excluded from the present analysis. Cases with early-onset Parkinson’s disease, a family history of Parkinson’s disease or pathogenic, likely pathogenic or uncertain-significance variants in established Parkinson’s disease genes remained eligible.

Clinical information was collected on harmonised forms adapted from the GP2 clinical data template,[3] covering demographics, parental consanguinity, years of motor-symptom onset and diagnosis, family history of Parkinson’s disease and of other neurodegenerative disorders, previous genetic testing, motor and non-motor features (including levodopa response, motor complications, REM sleep behaviour disorder, cognitive impairment, hyposmia and autonomic symptoms), atypical features, standardised scales (Hoehn and Yahr stage, MDS-UPDRS part III, MoCA and CISI-PD, each with the year and medication state of assessment), and comorbidities and exposures before diagnosis. Records were de-identified and linked to study-specific identifiers before transfer to the central database.

Of 7168 Parkinson’s disease cases and controls recruited for the present study, 6486 passed DNA and GP2 array quality control and were genotyped; 6270 passed genotype quality control, and 6259 with complete covariate data (2328 cases and 3931 controls) were included in the full-cohort analysis (Supplementary Fig. 1). Genome sequencing (GS) was available for 4793 CAT-PD participants through GP2 release 12; of these, 4462 unrelated participants formed the linkage-disequilibrium reference panel, and 2904 Parkinson’s disease cases and controls with complete covariate data (994 cases) were included in the sequencing-based validation of the chromosome 12 association.

#### Ethics and consent

Each participating centre obtained approval from its institutional review board or research ethics committee (Supplementary Table 1), and storage and analysis of samples at University College London (UCL) were approved as part of the International Genetics Collaboration (IGC) study (IRAS 310045; EDGE 146653; protocol version 1.1, June 22, 2022) by the University College London Research Ethics Committee. The study was conducted in accordance with the Declaration of Helsinki and relevant national regulations. All participants gave written informed consent for genetic analysis, storage of biological material, controlled sharing of de-identified data and future ethically approved research. Clinical, genetic and biospecimen data are managed under the governance arrangements of CAT-PD and UCL.

#### CAT-PD biobank

*Collection and processing.* Biospecimens were collected under harmonised protocols from people with Parkinson’s disease, atypical parkinsonism, dementia, other diagnoses and controls.[1] Peripheral blood was collected from all participants for DNA extraction (EDTA K2 or K3 tubes) and, where local facilities and consent permitted, for serum (serum-separating tubes), plasma (EDTA tubes), and whole-blood RNA (Tempus Blood RNA tubes). Serum and plasma were processed within 30 minutes of collection, aliquoted and stored at −80°C, or at −20°C where −80°C storage was not available. Serum, plasma and whole-blood RNA samples are stored at the participating centres; blood for DNA extraction is stored locally and also shipped to the UCL Queen Square Institute of Neurology, London, UK, where DNA was extracted for genetic testing. Skin biopsies were obtained from selected participants with monogenic Parkinson’s disease, early-onset Parkinson’s disease without a genetic diagnosis on genome sequencing, progressive supranuclear palsy, multiple system atrophy and healthy controls; fibroblast lines were established and stored in liquid nitrogen at the UCL Queen Square Institute of Neurology. Before genotyping and sequencing, DNA samples were required to meet GP2 specifications: a concentration of at least 40 ng/µL (measured preferably by fluorometry with a Qubit, or by NanoDrop), a total quantity of at least 1 µg and an OD260/280 ratio of approximately 1.8.

*Storage and transfer.* Samples are held at the UCL Queen Square Institute of Neurology and participating centres retain locally stored material under their own approved governance arrangements. Samples were transferred to the UK under material transfer agreements. For genotyping and genome sequencing, DNA aliquots were shipped from UCL to the UCL Genetics Institute (UGI for genotyping) and to Psomagen (Rockville, MD, USA), GP2’s genotyping and sequencing provider, after review of the accompanying sample manifest by GP2.

*Follow-up.* Participants are invited for follow-up assessments every 12 months, using the same harmonised clinical forms, and (additional biospecimens are collected at follow-up visits including serum, plasma and whole blood sample). Recruitment, follow-up and biospecimen collection are ongoing; current holdings are reported in the Results (Supplementary Table 2).

*Access.* Researchers can apply for access to samples and clinical data by submitting a research proposal to the CAT-PD steering committee (contact: Henry Houlden, h.houlden@ucl.ac.uk; Rauan Kaiyrzhanov, rauan.kaiyrzhanov.14@ucl.ac.uk). Applications are reviewed for scientific merit, feasibility and consistency with participants’ consent, and approved requests are granted under data access and material transfer agreements. Genetic data from CAT-PD participants are also available to qualified researchers through GP2’s controlled-access procedures (Tier 2 data, via the AMP PD platform),[3] and the genome-wide association summary statistics are publicly available on Zenodo (see Data availability in the main text).

### Genotyping and quality control

#### Genotyping

Samples were genotyped on the Illumina NeuroBooster Array (NBA), which combines the 1 914 934-variant Global Diversity Array backbone with 95 273 custom variants associated with Parkinson’s disease and other neurological conditions, together with ancestry-informative markers.[4] Illumina signal intensity files (.idat) were converted to PLINK[5] format with the Illumina Array Analysis Platform (version 1.1), using GRCh38 manifest and cluster files provided by GP2 and DataTecnica.

All samples were genotyped on the NBA across 901 BeadChips; 289 BeadChips contained only cases and 500 only controls, so cases and controls were largely processed in separate batches. The effect of this design on associated loci was assessed by repeating association analyses with BeadChip as a fixed effect and within BeadChips containing both cases and controls (see Technical validation of the chromosome 12 association).

Genome sequencing data for CAT-PD participants were obtained from GP2 release 12 (PLINK 2 files, GRCh38), generated and quality-controlled by GP2.[3] Sequencing data were used for the linkage-disequilibrium reference panel, for validation of the chromosome 12 association and for the regional analyses described below.

Two datasets were generated for downstream analyses: an ancestry-stratified dataset for within-ancestry GWAS and meta-analysis, and a pooled dataset for full-cohort and admixture-aware GWAS. Sample numbers at each stage are shown in Supplementary Fig. 1.

#### Ancestry-stratified quality control and imputation

Sample-level and variant-level quality control and ancestry prediction were performed with GenoTools (version 1.3.4)[6] using default parameters: sample call rate (mind 0.05), variant call rate (geno 0.05), sex concordance (X-chromosome F outside 0.25–0.75), autosomal heterozygosity (F outside −0.15 to 0.15), Hardy–Weinberg equilibrium ($P < 1 \times 10^{-4}$, in controls only), differential missingness between cases and controls ($P \leq 1 \times 10^{-4}$), missingness by haplotype ($P \leq 1 \times 10^{-4}$), and identification of duplicated (kinship ≥0.354) and related (kinship ≥0.0884) samples.

Ancestry was predicted by GenoTools’ supervised classifier (UMAP dimensionality reduction followed by XGBoost), trained on the GP2 reference panel[3,6] of 4008 individuals from ten ancestry groups: African ($n = 819$), South Asian (601), East Asian (585), European (534), Latino or admixed American (490), Ashkenazi Jewish (471), Central Asian (183), Middle Eastern (152), Finnish (99), and African American or Afro-Caribbean (74). The panel was assembled from 1000 Genomes, the Human Genome Diversity Project[7] and additional GP2 reference samples, and the classifier achieved a balanced accuracy of 97.9% (95% CI 96.9, 98.9) on held-out reference samples. Participants without a confident single-ancestry assignment were classified as having complex admixture history.

Quality control was applied within each ancestry group. The three largest groups (Central Asian, Middle Eastern and European) were aligned to the TOPMed Freeze 5 panel with HRC-1000G-check-bim, split by chromosome and imputed on the TOPMed Imputation Server (version 2), with phasing by Eagle and imputation against the TOPMed r3 reference panel;[8,9] variants with imputation $R^2 \geq 0.3$ were retained. Related individuals (kinship ≥0.0884) were excluded from ancestry-stratified analyses.

#### Admixture-aware quality control

Because a high proportion of CAT-PD participants are genetically admixed, we processed the full dataset in parallel with GWASQC (https://github.com/MataLabCCF/GWASQC), a quality-control pipeline developed for admixed cohorts by Leal and colleagues.[10] Variants were removed if strand-ambiguous (A/T or C/G), if their call rate was below 95% (geno 0.05), or if they departed from Hardy–Weinberg equilibrium at $P < 1 \times 10^{-6}$ in controls or $P < 1 \times 10^{-10}$ in cases; duplicate variants were resolved by retaining the copy with the lowest missingness. Samples were removed if their call rate was below 95% (mind 0.05), if heterozygosity deviated by more than 4 SD from the cohort mean or if genotype-inferred sex was discordant with reported sex, using thresholds adapted for admixed populations (female F<0.5, male F>0.8); samples with intermediate F values were excluded. Related and duplicate samples were identified across the pooled sample with NAToRA, using a kinship coefficient threshold of 0.0884 (second-degree relatedness or closer).[11] Related individuals were retained in the full-cohort SAIGE analysis, which accounts for relatedness through a genetic relationship matrix, and excluded from the ATT and TRACTOR-Mix analyses. A predefined set of variants was excluded following recommendations from GenoTools (49 754 variants) and Leal and colleagues (3441 variants). Data were prepared for imputation by removing monomorphic sites, aligning reference alleles to the GRCh38 reference genome with the bcftools (version 1.19) +fixref plugin[12] and splitting by chromosome; per-chromosome VCF files were imputed on the TOPMed Imputation Server as described above, and dosages were extracted for variants with imputation $R^2 \geq 0.3$.

#### Global and local ancestry inference

Global ancestry proportions were estimated with supervised ADMIXTURE (version 1.3.0)[13] at $K = 10$ in the 6032 samples of the principal component analysis set, using the ten GP2 reference groups as parental populations. Reference and target datasets were merged on overlapping variants, restricted to variants with minor allele frequency ≥1% and pruned for linkage disequilibrium (--indep-pairwise 200 50 0.2). Several GP2 reference groups are themselves admixed, which departs from the assumption of non-admixed parental sources underlying supervised ADMIXTURE; the resulting proportions are therefore interpreted as relative genetic similarity to each reference group rather than as ancestral admixture fractions.

Principal component analysis was performed with GCTA (version 1.93.1f beta)[14] using a previously described pipeline,[10] on variants with minor allele frequency ≥1% after linkage-disequilibrium pruning (--indep-pairwise 200 50 0.2), computing 50 principal components. Three analyses served distinct purposes. First, target samples were projected onto principal components computed in the reference panel, solely to identify ancestry outliers (individuals more than 3 SD from the cohort mean on any of the leading components). Second, an analysis of all quality-controlled samples provided the first ten principal components used as covariates in SAIGE, which retained related individuals and accounted for relatedness through a sparse genetic relationship matrix. Third, an analysis of 6032 unrelated participants (kinship ≥0.0884; within related pairs, Parkinson's disease cases were retained preferentially, and otherwise one individual was selected at random) provided the covariates for the ATT, which included the 6008 participants retained after further exclusion of ancestry outliers (262 participants excluded in total). Fig. 2A shows the third analysis for these 6008 participants.

Local ancestry was inferred with G-nomix.[15] Directly genotyped variants were extracted from the imputed CAT-PD data with bcftools (INFO/TYPED=1),[12] preserving the haplotype phasing generated by Eagle on the TOPMed Imputation Server. The GP2 local-ancestry reference panel comprises six ancestry groups (African, Ashkenazi Jewish, East Asian, European, Native American and South Asian). It includes no Central Asian or Middle Eastern groups, because these populations are themselves admixed and therefore unsuitable as parental populations, and no Caucasus groups, so West Eurasian haplotypes, including Caucasus and Near Eastern haplotypes, are assigned to the most similar available groups. A G-nomix model was trained de novo on the reference panel restricted to variants genotyped in CAT-PD, rather than using distributed pre-trained weights, so that every variant required by the model was present in the CAT-PD data. The model used G-nomix’s ‘best’ configuration as proposed by Leal and colleagues,[10] with base windows of 0.5 cM, a context ratio of 0.5, and a smoother spanning 50 windows. Training data were simulated from the reference founders over 0, 2, 4, 6, 8, 12, 16 and 24 generations of admixture, at a 1:1 ratio of simulated admixed individuals to founders, and partitioned into base-model training (80%), smoother training (15%), and validation (5%) sets; base models were retrained after smoother training, and output probabilities were calibrated. The model was applied to CAT-PD haplotypes using the GRCh38 genetic map, and per-haplotype local-ancestry calls were output in RFMix .msp format[16] for the analysis samples.

Ancestry-specific allele dosages and haplotype counts were extracted across the imputed dataset with extract_tracts.py,[17] which assigns each imputed variant to its overlapping local-ancestry window, yielding ancestry-specific dosage and haplotype-count files for each of the six ancestries (Supplementary Fig. 2). Ancestries contributing $<2\%$ of haplotypes (African and Native American) were not modelled in TRACTOR-Mix. Local-ancestry calls were checked for consistency between the call (.msp) and posterior-probability files across all haplotypes. For sensitivity analyses, European, Ashkenazi Jewish and South Asian tracts were merged into a single West Eurasian tract, and analyses were repeated in participants whose local-ancestry posterior probability at each lead locus was $\geq 0.8$ or $\geq 0.9$ on both haplotypes.

### Genome-wide association studies

#### (i) Ancestry-stratified GWAS

Association testing was performed separately within the three largest ancestry groups (Central Asian, Middle Eastern and European), comparing cases with controls of the same group, using best-guess genotypes from the imputed data (imputation $R^2 \geq 0.3$) for autosomal single-nucleotide variants with minor allele frequency ≥5%, minor allele count ≥10 and Hardy–Weinberg equilibrium $P \geq 1 \times 10^{-5}$ within each group. Within each group, ten principal components were computed with PLINK (version 2.0)[5] on variants with minor allele frequency ≥1% after linkage-disequilibrium pruning (--indep-pairwise 200 50 0.2). Each group was tested under an additive logistic model in PLINK 2.0 (--glm), adjusted for sex, age at recruitment and the first ten group-specific principal components, with Firth regression[18] as a fallback for variants showing quasi-complete separation.

Before meta-analysis, effect estimates were harmonised to the alternate allele in each group. Central Asian and Middle Eastern results were combined by fixed-effect inverse-variance meta-analysis in METAL,[19] and all three groups by fixed-effect and random-effects meta-analysis in GWAMA (version 2.2.2).[20] Meta-analyses included variants present in at least two groups; reported lead variants were restricted to variants present in all groups contributing to each meta-analysis.

#### (ii) Full-cohort and admixture-aware GWAS

Three complementary models were used, each with a principal-component set and relatedness structure appropriate to its analysis sample. Of 6270 participants in the post-quality-control dosage dataset, 6259 (2328 cases and 3931 controls) were included in the SAIGE analysis; 11 controls without a recorded age were excluded.

SAIGE (version 1.5.0.2)[21] was adjusted for sex, age at recruitment and the first ten principal components from the analysis of all quality-controlled samples. Relatedness was modelled with a sparse genetic relationship matrix (relatedness threshold 0.088; 250 000 randomly selected markers): step 1 fitted the null model with useSparseGRMtoFitNULL=TRUE. Step 2 tested imputed dosages using the exact score test (is_fast=FALSE), with a minimum minor allele count of 20, Firth correction for $P < 0.1$, and LOCO=FALSE. The leave-one-chromosome-out option applies only when the null model is fitted with the full genetic relationship matrix; because the null model was fitted with a sparse matrix, it was not used

The Cochran–Armitage trend test (ATT), implemented in admix-kit (version 0.1.1),[22,23] was applied as a regression of disease status on total allele count irrespective of local ancestry, in 5998 participants after removal of related individuals and ancestry outliers and of 10 participants without complete covariate data, adjusted for sex, age at recruitment and the first ten principal components from the corresponding analysis; disease status was analysed as a binary outcome. The ATT was applied to imputed variants with minor allele frequency ≥5% in the unrelated sample, and variants called in fewer than 95% of participants were excluded.

TRACTOR-Mix[17,24] tested ancestry-specific allele dosages derived from G-nomix local-ancestry calls in 5907 participants, conditional on local-ancestry haplotype counts (TractorMix.score_cond), adjusted for sex, age at recruitment and the first ten principal components. East Asian, Ashkenazi Jewish, European and South Asian tracts were modelled; African and Native American tracts, each contributing <2% of haplotypes, were not. Because the sparse genetic relationship matrix produced undefined values in the underlying GMMAT fit, a dense matrix was used. The same model without conditioning on haplotype counts (TractorMix.score) was fitted as a sensitivity analysis, together with the local-ancestry sensitivity analyses described above. Manhattan, quantile–quantile and regional association plots were generated with custom R and Python scripts (see Data availability in the main text).

#### Summary statistics

All summary statistics were exported in GWAS Catalog format with the alternate allele as the effect allele; effect estimates and effect-allele frequencies refer to that allele. For SAIGE, the effect allele corresponds to SAIGE’s Allele2 (the alternate allele in the variant identifier), and this orientation was verified row by row against the native chromosome-level output. Three SAIGE records with a standard error of zero were excluded.

#### Post-GWAS statistical analyses

#### Population-specific linkage disequilibrium reference panel

Publicly available reference panels contain few or no individuals of Central Eurasian ancestry, so locus-specific linkage-disequilibrium (LD) reference panels were constructed from genome sequencing data of CAT-PD participants (GRCh38). These panels were used for approximate conditional analysis with GCTA-COJO at *SNCA* and chromosome 12, and to annotate regional association plots with LD at these loci and at the suggestive chromosome 1q32 signal. Statistical fine-mapping, which is particularly sensitive to mismatch between the LD reference and the association sample, used in-sample LD estimated from the GWAS participants (see Statistical fine-mapping).

Panels were derived from GP2 release 12,[3] comprising 4793 individuals (2963 female, 1830 male). Earlier releases were not incorporated, because release 12 supersedes them, contains most of the same individuals reprocessed with a single pipeline and avoids reconciling indel representation and multiallelic-site decomposition across pipelines.

Three genomic windows were extracted with PLINK 2.0 (version 2.00a6)[5] in PLINK binary format, preserving family and individual identifiers for compatibility with GCTA-COJO:[25] chr4:89 200 000–90 200 000 (*SNCA*; 40 541 variants), chr12:22 530 000–23 530 000 (chromosome 12 locus; 41 532 variants), and chr1:209 708 067–211 708 067 (chromosome 1q32 signal; 81 554 variants), the last used only to annotate the regional association plot with LD.

Individuals identified as related to other CAT-PD participants (second degree or closer) or as duplicate samples in the array-based relatedness analysis of the full cohort were excluded (331 of 4793), so that the panel matched the unrelated GWAS sample. Genome-wide KING-robust kinship[26] estimated in the sequencing data, on an LD-pruned set of 112 906 common variants from chromosomes 1–3 independent of the study loci (biallelic single-nucleotide variants, minor allele frequency $>0.05$, --indep-pairwise 200 50 0.2), identified no further related pairs (kinship $\geq 0.0884$), yielding 4462 unrelated individuals (2746 female and 1716 male), the same sample set at all loci. Participants of all diagnostic groups were retained, because population LD structure does not depend on disease status, and a larger sample yields more precise estimates.

No variant-level quality control was applied during panel construction, so the panels retained the full variant set of the source call set; filtering occurred at the intersection with the GWAS summary statistics, which were themselves frequency-filtered. The panels therefore include monomorphic and low-frequency variants (1029 monomorphic and 36 233 with minor allele frequency $<0.01$ at *SNCA*; 1006 and 37 616 at chromosome 12). Multiallelic sites were retained as decomposed biallelic records (1275 positions at *SNCA* and 1523 at chromosome 12). Panel variant identifiers were in CHR:POS:REF:ALT format, and summary-statistic identifiers were harmonised to this format before analysis.

### Conditional analyses at the *SNCA* and chromosome 12 loci

Conditional analyses tested whether genome-wide significant variants at each locus represented statistically independent association signals: rs356182 (chr4:89 704 960) and rs28412513 (chr4:89 750 398) at *SNCA*, and rs10743448 (chr12:23 030 918) and rs78334131 (chr12:23 030 103) at chromosome 12. Summary-statistic and individual-level approaches were used (Supplementary Table 6A).

*Approximate conditional analysis.* GCTA-COJO (version 1.93.2beta)[14] was applied to the full-cohort SAIGE summary statistics with the WGS LD reference panel (4462 unrelated participants), within chr4:89 200 000–90 200 000 and chr12:22 530 000–23 530 000. Effect-allele frequencies were taken from the reference panel, so that they referred to the same allele as the panel genotypes; variants with alleles not matching the panel would have been excluded, but none were (5095 variants analysed at *SNCA* and 4424 at chromosome 12). Independent signals were identified by stepwise selection (--cojo-slct, $P < 5 \times 10^{-8}$),[25] with the default collinearity threshold (0.9). The whole region was then conditioned on the lead variant (--cojo-cond), and reciprocal two-variant models conditioned each lead variant on the other.

*Individual-level conditional analysis.* In 5998 unrelated participants (2247 cases and 3751 controls), the lead variants were tested by logistic regression in PLINK 2.0,[5] conditioning on each in turn (--condition), adjusted for sex, age at recruitment and principal components 1–10 (variance-standardised), with Firth fallback.[18] At *SNCA*, two near-perfect proxies of rs28412513 (rs73831461 and rs7684318; $r^2 \geq 0.99$) were also tested. In each model, the conditioned variant (and its proxies) returned PLINK’s collinearity error codes, confirming that conditioning was applied as intended.

*Ancestry-stratified conditional analysis (SNCA).* Within each ancestry group, unrelated participants were tested across the *SNCA* region with the rs356182 dosage included as an additional covariate, using PLINK 2.0 logistic regression with Firth fallback (--glm hide-covar firth-fallback --covar-variance-standardize --ci 0.95), adjusted for sex, age at recruitment and principal components 1–10. Including the dosage as a covariate, rather than using --condition, preserved each group’s covariate structure. Models included participants with a genotype call at rs356182 (Central Asian $n = 1997$, Middle Eastern $n = 2825$, European $n = 794$).

*Linkage disequilibrium.* Pairwise LD between rs356182 and correlated *SNCA* variants was estimated in the WGS LD reference panel with PLINK 1.9 (--ld), reporting $r^2$, $D'$ and in-phase haplotypes (Supplementary Table 6B).

Conditional analyses were not performed within the ATT or TRACTOR-Mix frameworks; results reported from those analyses are unconditional.

#### Follow-up of suggestive association signals

Signals that approached genome-wide significance in the full-cohort analyses ($P < 1 \times 10^{-6}$ in SAIGE or ATT) or reached genome-wide significance only in a stratified or meta-analysis were described with a limited, standardised set of analyses, without the extended characterisation applied to genome-wide significant loci. Two signals met these criteria: rs17016736 on chromosome 1q32 (chr1:210 708 067, GRCh38; in *KCNH1*) and rs67030148 on chromosome 21 (chr21:16 786 798, GRCh38).

For each lead variant, association statistics were extracted from the full-cohort SAIGE[21] and ATT[22] analyses, the Central Asian, Middle Eastern and European ancestry-stratified analyses[5] and the fixed-effect and random-effects GWAMA[20] meta-analyses of the three strata, with heterogeneity summarised by Cochran’s Q and $I^2$. Odds ratios and allele frequencies were expressed for the CAT-PD risk allele (G at both variants) in all datasets.

Both variants were looked up in two European Parkinson’s disease GWAS from the Neurodegenerative Disease Knowledge Portal:[27] the cross-European meta-analysis of Leonard and colleagues[28] (GRCh38) and the meta-analysis of Nalls and colleagues[29] (GRCh37, excluding 23andMe; variants located at their GRCh37 positions from Ensembl[30]). Variants were matched by position and effect estimates aligned to the G allele; because both lead variants are C/G variants, allele alignment was confirmed by concordant risk-allele frequencies (rs17016736: 0.13–0.14 in European data vs 0.14 in CAT-PD; rs67030148: 0.69 vs 0.68). Inclusion of CAT-PD participants contributed through GP2 to the data of Leonard and colleagues, if any, would bias towards concordance and could not explain a null result.

Regional association plots were drawn for ±1 Mb around each lead variant: for rs17016736, from the fixed-effect meta-analysis, with linkage disequilibrium (unphased $r^2$) estimated in the CAT-PD WGS reference panel (4462 unrelated participants); for rs67030148, from the ATT analysis, in which the signal was strongest, with linkage disequilibrium estimated among the 5998 unrelated ATT participants, because no WGS panel had been prepared for this region. Nearby genes were identified from GENCODE annotation (version 49).[31] No conditional analysis, fine-mapping or functional annotation was performed for suggestive signals.

#### Statistical fine-mapping

The *SNCA* and chromosome 12 loci were fine-mapped with the Sum of Single Effects model in SuSiE-RSS (susieR version 0.14.2),[32,33] using full-cohort SAIGE summary statistics and in-sample LD from the GWAS participants, so that the LD matched the association sample exactly. Analysis windows were chr4:89 200 000–90 200 000 (*SNCA*; 5123 variants) and chr12:22 950 000–23 050 000 (451 variants; GRCh38).

The 6259 participants included in the SAIGE analysis were identified from the fitted SAIGE null model, and their imputed dosages extracted for each variant in the window. Variants were matched to the summary statistics on chromosome, position and both alleles; additional records at the same position were excluded. Allele orientation was verified against the dosage data (maximum frequency difference between summary statistics and dosages $<1 \times 10^{-6}$). Signed LD was computed as the Pearson correlation between dosages, both unadjusted and after residualising dosages on the SAIGE covariates (sex, age at recruitment and principal components 1–10); LD matrices were checked for symmetry, unit diagonal and positive semi-definiteness.

Consistency between summary statistics and LD was assessed with susieR’s estimate_s_rss and kriging_rss. SuSiE-RSS was fitted only if pre-specified thresholds were met (estimate_s_rss ≤0.05; absolute standardised kriging difference at the lead variant ≤4), and results were reported only after the kriging plots had been reviewed and showed no outlying variants (Supplementary Fig. 3).

The primary model used covariate-residualised LD and allowed up to ten causal effects (L=10), with $n = 6259$, residual variance fixed, 95% coverage and a minimum absolute within-set correlation of 0.5 for credible sets. Sensitivity analyses used a single-effect model (L=1) with covariate-residualised LD, and the primary model (L=10) with unadjusted LD.

#### Comparison of effect estimates across association methods

To assess whether associations were consistent across analytical frameworks, odds ratios for the rs10743448 C (risk) allele were compared across CAT-PD analyses: the full-cohort

SAIGE and ATT analyses; the Central Asian, Middle Eastern and European ancestry strata; and the TRACTOR-Mix East Asian, Ashkenazi Jewish, European and South Asian tracts (conditional model), alongside the European meta-analysis of Leonard and colleagues (Fig. 6B). A supplementary comparison (Supplementary Fig. 9) included rs10743448 and rs78334131 at chromosome 12 and the rs356182 G (risk) allele at *SNCA*, as a positive control, and additionally individual-level logistic regression in 5998 unrelated participants, the GWAMA fixed-effect meta-analysis and the merged West Eurasian TRACTOR-Mix tract as a sensitivity analysis. Both chromosome 12 variants fell below the minor-allele-frequency threshold of the Central Asian stratified GWAS (risk-allele frequency 0.044–0.046), so their Central Asian estimates were obtained by logistic regression of imputed dosages in the same 2001 participants, with the same covariates; for the same reason, the chromosome 12 meta-analysis combined the Middle Eastern and European strata only.

Estimates were extracted from the summary statistics at each variant’s GRCh38 position and aligned to the risk allele, reversing the sign of $\beta$ where the source reported the other allele. Odds ratios and 95% CIs were calculated as $\exp(\beta)$ and $\exp(\beta \pm 1.96 \times SE)$.

These analyses share participants and use different models; the comparison was therefore treated as a sensitivity analysis across overlapping methods rather than as independent replication, and no pooled estimate was calculated.

#### Concordance with published Parkinson’s disease risk variants

To assess whether previously reported Parkinson’s disease risk variants showed concordant effects in CAT-PD, effect estimates from the full-cohort SAIGE analysis were compared with published estimates at the index variants of five Parkinson’s disease GWAS: the cross-European meta-analysis of Leonard and colleagues (157 variants; primary European reference),[28] Nalls and colleagues (European ancestry; 90 variants),[29] Foo and colleagues (East Asian ancestry; 65 variants),[34] Kim and colleagues (multi-ancestry; 30 variants)[35] and Loesch and colleagues (Latino ancestry; 69 variants).[36] For Kim and colleagues, fixed-effect estimates (beta_fe, standard_error_fe, p_value_fe) were used.

Variants from Leonard, Nalls, Foo and Loesch were matched to CAT-PD by exact GRCh38 position; variants from Kim were matched by rsID (allele suffixes removed from source identifiers), with exact GRCh38 position as a fallback that was not required. CAT-PD positions with more than one record were not matched, and approximate positional matching or substitution with nearby variants was not permitted.

The CAT-PD effect allele was taken directly from the SAIGE summary statistics (verified against the native SAIGE output) rather than inferred from agreement with published effects. The reference effect allele (and, for Kim, both alleles) was compared with the CAT-PD alleles and their strand complements: reference effects were retained for aligned alleles and multiplied by $-1$ for swapped alleles, and variants with no or more than one possible orientation were excluded. A/T and C/G variants were excluded because their orientation could not be resolved reliably, as were variants with missing or non-finite estimates.

Among evaluable variants, directional concordance was tested with a one-sided exact binomial test against a null probability of 0.50, and the correlation of effect sizes was assessed with Pearson’s $r$. CAT-PD associations at $P < 0.05$ and at a Bonferroni threshold (0.05 divided by the number of evaluable variants) were reported, both irrespective of direction and restricted to directionally concordant effects.

#### Polygenic risk scores

The primary score was constructed from the 157 genome-wide significant index variants of Leonard and colleagues,[28] and a sensitivity score from the 90 index variants of Nalls and colleagues,[29] each weighted by the published per-allele log odds ratio from the corresponding discovery analysis. The two variant sets overlapped at 14 index positions, giving 233 unique target positions. The Nalls discovery data did not include CAT-PD participants; the meta-analysis of Leonard and colleagues includes GP2 data, so a small overlap with CAT-PD participants could not be excluded, which would bias towards stronger score associations.

##### Genotype data and variant extraction

Genotypes were taken from the imputed CAT-PD dataset (TOPMed Imputation Server version 2, TOPMed r3 reference panel; GRCh38). Target variants were extracted from the per-chromosome imputed VCFs by position using bcftools version 1.19,[12] retained if imputation $R^2$ was at least 0.3, and imported into PLINK version 2.00a6[5] as imputed allele dosages. No minor allele frequency threshold was applied, so that low-frequency variants of large effect were retained; the cohort-wide quality-control filters used for other analyses (including minor allele frequency $\geq 1\%$) would have removed several score variants. No genotype-missingness filter was applied, because PLINK derives hard calls from dosages before computing missingness and thereby flags well-imputed variants; variant quality was instead controlled by the imputation $R^2$ threshold.

#### Participants

Analyses used the same 5998 unrelated participants (2247 cases, 3751 controls) as the Cochran-Armitage trend test, obtained after exclusion of related individuals and ancestry outliers as described above.

#### Score construction

Scores were computed in PLINK version 2.00a6 as the mean weighted effect-allele dosage across scored variants. Of the 157 Leonard and 90 Nalls index variants, 155 and 88, respectively, were available in the imputed data (Supplementary Table 9A). Scores were standardised to mean 0 and SD 1 within each analysis stratum, so odds ratios per SD are internal to each stratum. Variants were matched between score files and genotype data on chromosome, position and both alleles, so effect-allele orientation did not depend on which allele was designated reference in the target data; no strand flipping was applied. Among scored variants, 17 Leonard and 13 Nalls variants (28 unique positions) were strand-ambiguous (A/T or C/G). In a sensitivity analysis excluding these (138 Leonard and 75 Nalls variants retained), scores correlated $r = 0.946$ and $r = 0.967$ with the primary scores, odds ratios per SD changed by less than 0.04 in all strata, and the two scores remained statistically indistinguishable in every stratum (DeLong $P = 0.245$, 0.803, and 0.150).

#### Statistical analysis

Association with Parkinson’s disease was tested by logistic regression adjusted for sex, age at recruitment and the first ten genetic principal components, derived by GCTA in the full cohort. Discrimination was summarised as the area under the ROC curve (AUC) and compared between covariate-only and score models using DeLong’s test[37] for paired ROC curves (pROC).[38] Explained variation was summarised as Nagelkerke $R^2$ (fmsb);[39] the incremental contribution of each score was the difference from a covariate-only model fitted in the same participants. The difference in incremental $R^2$ between scores was assessed by bootstrap resampling (1000 replicates). Nagelkerke $R^2$ is reported on the observed scale, which depends on the case fraction of each stratum, and on the liability scale[40] assuming a population prevalence of Parkinson’s disease of 0.5%; because no population-based prevalence estimate is available for the region, the conversion was repeated assuming 1%.

Analyses were performed in the full cohort and repeated in the Central Asian and Middle Eastern subsets; 1168 participants belonged to neither subset and contributed only to the full-cohort analysis. Analyses were done in R version 4.3.1.

### Post-GWAS characterisation of the chromosome 12 locus

Following identification of the chromosome 12 association, we undertook regional association, technical validation, a search for rarer or population-specific tagged variants, external association look-ups, population-frequency annotation and functional genomic analyses. Conditional analysis and fine-mapping are described above. Functional analyses comprised Ensembl Variant Effect Predictor annotation, regional brain molecular-QTL interrogation, Bayesian colocalisation, ENCODE candidate cis-regulatory-element annotation, Roadmap brain ChromHMM annotation, AlphaGenome prediction, PsychENCODE interrogation and Activity-by-Contact enhancer–gene mapping. Analyses used GRCh38 coordinates unless otherwise specified.

Six variants were prioritised: the lead variant rs10743448 (chr12:23 030 918) and five variants in linkage disequilibrium with it in the CAT-PD genome-sequencing reference panel ($r^2 \geq 0.7$): rs78334131 (chr12:23 030 103), rs7316156 (chr12:23 009 356), rs80184703 (chr12:23 011 838), rs75354144 (chr12:23 013 449), and rs10842093 (chr12:23 015 217).

#### Regional association

Regional association statistics were extracted from the full-cohort SAIGE summary statistics across chr12:22 000 000–23 500 000 and displayed with variants coloured by linkage disequilibrium ($r^2$) with rs10743448 in the CAT-PD genome-sequencing reference panel (4462 unrelated participants).

#### Technical validation

To exclude genotyping or imputation artefacts, rs10743448 and rs78334131 were tested in participants with genome-sequencing genotypes (GP2 release 12; 2904 participants, 994 cases) by logistic regression in PLINK 2.0 with Firth fallback, adjusted for sex, age at recruitment and principal components 1–10; call rates and Hardy–Weinberg equilibrium in controls (mid-p) were also assessed. Imputed array dosages were compared with sequencing genotypes in 2800 participants with both, within each ancestry stratum, to assess imputation accuracy, as the squared dosage–genotype correlation and best-guess genotype concordance.

Because cases and controls were largely genotyped on separate BeadChips (901 BeadChips; 289 containing only cases and 500 only controls), associations were re-estimated in the 5625 participants of the three ancestry strata by logistic regression adjusted for sex, age at recruitment and principal components 1–10, with BeadChip as a fixed effect and restricted to BeadChips containing both cases and controls. Risk-allele frequencies in cases and controls, and associations, were also estimated separately by country to assess consistency across countries.

#### Search for rarer or population-specific tagged variants

To assess whether the association reflected a rarer or population-specific variant tagged by the lead haplotype, all variants within 500 kb of rs10743448 with a minor allele count of at least 3 (11 758 variants) were tested in 2904 participants with genome-sequencing genotypes, using the same model. Linkage disequilibrium with rs10743448 was estimated as unphased $r^2$ (PLINK 2.0) and, for nominally associated variants, as $|D'|$ from two-locus haplotype frequencies estimated by expectation–maximisation. All variants were tested conditional on rs10743448, and rs10743448 was tested conditional on each of the 25 most strongly associated variants. Linkage disequilibrium (phased $r^2$ and $|D'|$) and allele frequencies in the same region were compared in high-coverage phased 1000 Genomes data.[41]

#### External association look-ups

rs10743448 and rs78334131 were looked up in the European meta-analyses of Leonard and colleagues (GRCh38)[28] and Nalls and colleagues,[29] with variants matched on chromosome, position and both alleles, and effects aligned to the CAT-PD risk allele; heterogeneity between CAT-PD and European estimates was tested as $z=(\beta\_\text{CAT-PD}-\beta\_\text{ref})/\sqrt{(SE\_\text{CAT-PD}^2+SE\_\text{ref}^2)}$. Possible inclusion of CAT-PD participants contributed through GP2 to the data of Leonard and colleagues would bias towards concordance. Look-ups in South Asian (Kishore and colleagues)[42] and multi-ancestry (Kim and colleagues)[35] Parkinson’s disease GWAS, and an association analysis in GP2 participants of Middle Eastern ancestry excluding CAT-PD, were provided by GP2 (Leonard and colleagues). The latter used GP2 release 12 data from unrelated participants of Middle Eastern ancestry after exclusion of all CAT-PD participants (855 cases and 120 controls, comprising population controls and unaffected participants), analysed by logistic regression in PLINK 2.0 adjusted for sex and principal components 1–10; age was not included because it was missing for several hundred participants. Imputation $R^2$ at rs10743448 was 0.87.

#### Population allele-frequency annotation

Ancestry-specific allele frequencies for the six variants were obtained from gnomAD version 4 genomes,[43] matched on GRCh38 chromosome, position, reference allele and alternate allele. Frequencies were extracted for the overall dataset and for the African or African American, Admixed American, Ashkenazi Jewish, East Asian, Finnish European, Middle Eastern, non-Finnish European and South Asian genetic ancestry groups. gnomAD frequencies were returned for the alternate allele and harmonised to the CAT-PD risk allele: the C allele at rs78334131 (T>C) and the C allele at rs10743448 (C>G), the latter calculated as one minus the reported G-allele frequency.

#### Variant functional annotation

The six variants were annotated on GRCh38 using Ensembl Variant Effect Predictor version 115[44] (GRCh38.p14; GENCODE 49) in offline cache mode. Transcript consequences, Ensembl gene and transcript identifiers, gene symbols, transcript biotypes, canonical-transcript status, dbSNP identifiers and variant class were retained. Variant-level summaries prioritised canonical *LINC02955* transcript annotations followed by intronic non-coding-transcript consequences. Protein-coding, splice-site and predicted loss-of-function consequences were evaluated. Regulatory overlap was assessed separately using the ENCODE Registry rather than inferred from the VEP output.

#### Regional molecular-QTL interrogation

The region chr12:22 000 000–23 500 000 was interrogated using GTEx v8 brain eQTL datasets[45] and brain sQTL datasets from the eQTL Catalogue,[46] comprising BrainSeq (QTD000055) and CommonMind dorsolateral prefrontal cortex (QTD000079). PsychENCODE[47] cis-eQTL and isoQTL datasets were interrogated separately for the six prioritised variants. Records were processed in chunks, chromosome notation was normalised, and variants were retained by genomic position within the target GRCh38 interval. Dataset genome assemblies were verified before inclusion. Regional records were retained irrespective of effect direction or statistical significance, to avoid selecting molecular traits solely on the basis of their *P*-values.

#### Bayesian colocalisation

Four molecular-QTL signals with suitable regional summary statistics were evaluated: the GTEx v8 amygdala *ETNK1* eQTL, GTEx v8 cortex *LINC02955* eQTL, BrainSeq *ST8SIA1* splicing QTL and CommonMind dorsolateral-prefrontal-cortex *LINC02955* splicing QTL. Colocalisation was performed using coloc.abf.[48] For each variant, effect sizes, squared standard errors and minor-allele frequencies were supplied. SAIGE summary statistics were used for the Parkinson’s disease association, which was specified as a case–control trait with 2328 cases and 3931 controls; molecular QTLs were specified as quantitative traits. Where an explicit QTL sample size was unavailable, it was estimated from the median allele number divided by two. Default priors were used ($p1=1 \times 10^{-4}$, $p2=1 \times 10^{-4}$ and $p12=1 \times 10^{-5}$). Analyses required at least 100 complete, uniquely identified overlapping variants. PP.H4 denoted support for a shared causal variant, with PP.H4$\geq$0.80 prespecified as strong evidence of colocalisation. Variants were matched between datasets on chromosome, position and the unordered allele pair; where two distinct records collapsed to the same key, for example an insertion and the reciprocal deletion at the same position, neither could be unambiguously attributed and both were excluded.

#### ENCODE candidate cis-regulatory-element annotation

The six variants were intersected with the GRCh38 ENCODE Registry of candidate cis-regulatory elements using bedtools.[49,50] The ENCODE bigBed registry was converted to BED format using bigBedToBed. Direct overlap with promoter-like, enhancer-like and CTCF-associated elements was recorded.

#### Roadmap brain ChromHMM annotation

Variant coordinates were converted from GRCh38 to GRCh37 using UCSC liftOver,[51] requiring successful one-to-one mapping. The lifted variants were intersected with Roadmap Epigenomics[52] 15-state ChromHMM[53] segmentations across eight adult human brain epigenomes (E067–E074). Chromatin states were summarised across all 48 variant-by-epigenome combinations.

#### AlphaGenome regulatory prediction

The six variants were evaluated using AlphaGenome,[54] which predicts functional genomic tracks from 1 Mb of input sequence. Reference-allele and alternate-allele predictions were generated for chromatin accessibility (DNase-seq and ATAC-seq), RNA expression, splice-junction usage and predicted CTCF- and EZH2-binding events across prespecified brain-relevant tracks. Peaks were called separately on reference and alternate predictions, with alternate-only peaks treated as predicted de-novo events. Peak-level effect metrics were calculated within ±500 bp of the most affected position. Where multiple peaks were detected, a representative peak was selected for each variant and track using a prespecified post-processing procedure. AlphaGenome outputs were treated as exploratory computational predictions and not as experimental validation.

#### PsychENCODE interrogation

The six variants were matched against PsychENCODE[47] adult-brain cis-eQTL and isoQTL datasets using exact genomic position and rsID; cis-eQTL and isoQTL results were summarised separately. A match was considered valid only when the rsID, chromosome and genomic position were concordant; records mapping the same rsID to an incompatible chromosome or coordinate were excluded. Variants absent from the extracted datasets were treated as having missing coverage rather than as evidence of no regulatory effect.

#### Activity-by-Contact enhancer–gene mapping

Publicly available Activity-by-Contact enhancer predictions[55] were interrogated for the chromosome 12 association interval. Exact overlaps with the six variants and predicted enhancer–gene links within ±5 kb were evaluated, and predicted target genes, including *ETNK1* and *LINC02955* and brain-relevant cellular annotations were recorded. Absence of an Activity-by-Contact prediction was not interpreted as excluding regulatory interactions in untested cell types, developmental stages or cellular states.

#### Regional recombination-rate display

The deCODE sex-averaged GRCh38 recombination-rate track[56] distributed through the UCSC Genome Browser[51] was used to provide regional context in the chromosome 12 association plot. Recombination estimates were extracted from the chromosome 12 bigWig track using bigWigToBedGraph, restricted to the displayed interval and plotted alongside the regional association statistics. Values greater than 100 cM/Mb were capped at 100 cM/Mb for display. The recombination track was used only for regional genomic context and was not interpreted as evidence that recombination caused or resolved the association signal.

#### Software and reproducibility

Analyses used Python and R; PLINK v1.9 and v2.0; GCTA v1.93.1f beta and v1.93.2beta; susieR v0.14.2; coloc v5.2.3; bcftools v1.19; bedtools; Ensembl Variant Effect Predictor; UCSC liftOver, bigBedToBed and bigWigToBedGraph; and AlphaGenome. The final reproducibility workflows used R v4.5.2 and Python v3.12.9 where applicable. Exact package versions, resource releases, genome builds, input schemas and analysis parameters are recorded in the accompanying code and provenance files. The chromosome 12 functional-analysis archive contains regional plotting, molecular-QTL, colocalisation, gnomAD, ENCODE, ChromHMM, AlphaGenome, PsychENCODE, Activity-by-Contact, integrated-table and display-generation scripts. The technical-validation and tagged-variant search analyses, conditional analyses and fine-mapping are deposited as separate packages. Participant-level data, controlled molecular-QTL datasets, large public reference resources and credentials are not redistributed. Reproduction of the AlphaGenome outputs requires the original shared project helper ag_common.py together with the relevant model access and reference files.

### Supplementary results

#### Population genetic structure and admixture

Of the 6270 participants who passed quality control, GenoTools assigned 2973 (47.4%) to Middle Eastern, 2102 (33.5%) to Central Asian, and 859 (13.7%) to European ancestry; 199 (3.2%) had complex admixture history, and African (64; 1.0%), South Asian (38; 0.6%), Finnish (33; 0.5%), Ashkenazi Jewish (one), and East Asian (one) assignments were rare (Fig. 1B).

In principal component analysis, the first two components separated a West Eurasian axis (European and Middle Eastern participants) from Central Asian participants, with participants with complex admixture history between them, and the third and fourth components separated participants by country (Fig. 2A; Supplementary Fig. 4). Participants from Kazakhstan spanned the full European–Central Asian continuum along PC1–PC2 and carried European, Central Asian and complex-admixture assignments. Participants from Tajikistan lay at the Central Asian end of PC1–PC2, but formed a distinct cluster on PC3–PC4. Participants from Armenia and Azerbaijan formed compact, separate clusters on PC3–PC4, that of Armenia being the most compact of any country, whereas participants from Georgia were spread widely along both components, indicating marked within-country structure.

Supervised ADMIXTURE ($K = 10$) in 6032 unrelated samples showed distinct admixture profiles by country (Fig. 2D). Participants from Georgia were almost entirely assigned to the Middle Eastern component; those from Armenia combined a predominant Middle Eastern component with a smaller Central Asian component (approximately a quarter); and those from Azerbaijan had a larger and more variable Central Asian component (approximately 30%–60%). Participants from Tajikistan were predominantly assigned to the Central Asian component, with smaller Middle Eastern, East Asian and Finnish components. Participants from Kazakhstan were modelled largely by East Asian and Finnish components, with a European component in a subset, and relatively little Central Asian component. Because several GP2 reference groups are themselves admixed (see Global and local ancestry inference), these proportions reflect relative genetic similarity to the reference groups rather than ancestral fractions; in particular, the low Central Asian component in participants from Kazakhstan, many of whom GenoTools classified as Central Asian, probably reflects the admixed composition of the Central Asian reference group.

#### Local ancestry

Across the 5918 participants with local-ancestry calls, 49.8% of haplotypes were assigned to the European, 18.0% to the East Asian, 15.8% to the Ashkenazi Jewish, and 15.5% to the South Asian reference groups, with less than 1% each to the Native American and African groups, which were therefore not modelled in TRACTOR-Mix (Supplementary Fig. 5). These proportions were broadly constant across the 22 autosomes. Localised deviations occurred in the HLA region of chromosome 6 (29.9–32.7 Mb, where the European-like proportion fell to 0.26), near LCT on chromosome 2 (134.4–136.8 Mb; South Asian-like proportion 0.30), and at the 17q21.31 inversion (45.9–46.0 Mb; Ashkenazi Jewish-like proportion 0.31), regions in which strong selection or long, non-recombining haplotypes are known to distort local-ancestry inference. Within individuals, ancestry formed chromosome-scale mosaics (Fig. 2B). Participants from Kazakhstan varied most, from predominantly European-like to predominantly East Asian-like haplotypes, whereas participants from Armenia, Azerbaijan and Georgia had similar compositions (Fig. 2C). In these participants, Ashkenazi Jewish-like and South Asian-like tracts probably reflect Middle Eastern ancestry shared with these reference groups, in the absence of Middle Eastern or Caucasus groups in the local-ancestry reference panel.

#### Cross-population meta-analysis and heterogeneity

In the fixed-effect meta-analysis of the Central Asian and Middle Eastern strata (METAL; 6 152 536 variants; λGC 1.024), the *SNCA* lead was rs356182, whose G allele had almost identical effects in the two strata (Central Asian OR 1.34, 95% CI 1.17, 1.53; Middle Eastern 1.35, 95% CI 1.17, 1.57; combined 1.35, 95% CI 1.22, 1.48; $P = 3.9 \times 10^{-9}$), with no heterogeneity ($I^2 = 0\%$; $P_{\text{heterogeneity}} = 0.90$), despite different allele frequencies (0.59 and 0.38; Fig. 3C; Supplementary Table 3). By contrast, rs7661330, the lead in the Central Asian stratum (OR 1.46, 95% CI 1.28, 1.67), had a weaker effect in the Middle Eastern stratum (1.20, 95% CI 0.91, 1.60), where its risk allele was rare (frequency 0.06 *vs* 0.41), and showed some heterogeneity (combined OR 1.41, 95% CI 1.25, 1.59; $P = 1.7 \times 10^{-8}$; $I^2 = 32.8\%$; $P_{\text{heterogeneity}} = 0.22$).

In the three-population fixed-effect meta-analysis (GWAMA; 6 303 491 variants; 5625 participants; λGC 1.024), rs356182 (OR 1.32, 95% CI 1.21, 1.45; $P = 2.3 \times 10^{-9}$; $I^2 = 0\%$), rs7661330 (1.39, 95% CI 1.24, 1.56; $P = 1.4 \times 10^{-8}$), and rs17016736 at chromosome 1q32 (1.46, 95% CI 1.28, 1.67; $P = 2.3 \times 10^{-8}$) were genome-wide significant (Fig. 3D, Supplementary Tables 3 and 5). In random-effects meta-analysis (λGC 0.838, reflecting the expected conservatism of the model), the *SNCA* estimates were unchanged, because no heterogeneity was present, whereas rs17016736 was no longer genome-wide significant (OR 1.51, 95% CI 1.23, 1.85; $P = 6.6 \times 10^{-5}$; Supplementary Fig. 6).

The chromosome 12 lead variant rs10743448, genome-wide significant in the full-cohort analyses (Fig. 4), approached but did not reach genome-wide significance in the meta-analyses (GWAMA fixed and random effects: OR 1.90, 95% CI 1.50, 2.40; $P = 8.3 \times 10^{-8}$). Effects were concordant in direction, with no heterogeneity ($I^2 = 0\%$), between the Middle Eastern (OR 1.82, 95% CI 1.40, 2.35) and European (2.29, 95% CI 1.32, 3.97) strata, the only strata included: because its risk-allele frequency in the Central Asian stratum (0.046) was below the stratified GWAS’s minor-allele-frequency threshold, the meta-analyses included 3624 of 5625 participants.

### Chromosome 1q32 signal in the cross-population meta-analysis

At rs17016736, the G allele had similar effects in the Central Asian (OR 1.41, 95% CI 1.12, 1.76) and Middle Eastern (1.39, 95% CI 1.17, 1.66) strata, and a larger but imprecise effect in the smallest, European, stratum (2.20, 95% CI 1.43, 3.37), which accounted for most of the heterogeneity in the three-population meta-analysis (Supplementary Table 3). The association was not genome-wide significant in the full-cohort SAIGE (OR 1.37, 95% CI 1.21, 1.56; $P = 8.5 \times 10^{-7}$) or ATT (1.37, 95% CI 1.21, 1.56; $P = 1.3 \times 10^{-6}$) analyses (Supplementary Table 4). The regional association formed a single peak at the lead variant, in *KCNH1*, supported by variants in linkage disequilibrium with it in the CAT-PD genome sequencing reference panel (Supplementary Fig. 7). The much smaller effects in European data occurred at a risk-allele frequency similar to that in CAT-PD (0.13 *vs* 0.14), so they are unlikely to reflect differences in allele frequency (Supplementary Table 4). The signal might reflect an inflated estimate in a modestly sized sample, chance or a population-specific effect, and requires replication in independent Central Eurasian cohorts.

### Mixed-model, trend-test and local-ancestry-aware association analyses

*Mixed-model analysis.* SAIGE analysis of 6259 participants (13 648 159 variants) showed no genomic inflation (λGC 1.022; Fig. 4A). At *SNCA*, two correlated variants exceeded genome-wide significance, rs356182 ($P = 1.37 \times 10^{-9}$) and rs28412513 ($P = 1.74 \times 10^{-9}$), neither of which was independent of the other in conditional analyses (Supplementary Table 6). At chromosome 12, the lead variant rs10743448 (C allele frequency 0.07; imputation $R^2$ 0.87) and the correlated rs78334131 (C allele frequency 0.06; $R^2$ 0.99; $P = 2.54 \times 10^{-8}$) were both genome-wide significant (Supplementary Table 5). A rare variant near *PPARGC1A* (rs757897040; frequency 0.0018) approached but did not reach genome-wide significance ($P = 6.0 \times 10^{-8}$).

*Trend test.* The ATT in unrelated participants (4 764 150 variants; λGC 1.037) identified genome-wide significant associations only at *SNCA* (lead rs356182; $P = 6.4 \times 10^{-11}$; rs28412513 $P = 6.0 \times 10^{-9}$) and chromosome 12 (lead rs10743448; $P = 8.9 \times 10^{-10}$; rs78334131 $P = 2.0 \times 10^{-8}$; Fig. 4B; Supplementary Table 5). The only other signal approaching genome-wide significance was on chromosome 21 (rs67030148; $P = 6.2 \times 10^{-8}$; see below).

*Local-ancestry-aware analysis.* In TRACTOR-Mix (5907 participants; joint-test $\lambda$GC 0.989; per-tract $\lambda$GC 0.967–1.018), *SNCA* was genome-wide significant in the joint test (lead variants rs72503734 and rs10433953, in near-complete linkage disequilibrium, $r^2 = 0.998$; $P = 9.8 \times 10^{-11}$) and on European tracts (rs10433953 T allele: $\beta = 0.63$, SE 0.10; $P = 1.9 \times 10^{-9}$), with effects in the same direction on the East Asian, Ashkenazi Jewish and South Asian tracts (Fig. 4C; Supplementary Fig. 8; Supplementary Table 5). The chromosome 12 association did not reach genome-wide significance (joint $P = 5.5 \times 10^{-6}$ for rs10743448 and $1.2 \times 10^{-6}$ for rs78334131), but the C allele of both variants had risk-increasing effects on all four tracts, strongest on European tracts (rs10743448 $P = 1.9 \times 10^{-5}$; rs78334131 $P = 1.3 \times 10^{-4}$). The only other genome-wide significant result was a low-frequency variant on South Asian tracts at chromosome 9 (rs149291984; $P = 8.8 \times 10^{-9}$), which was not supported by any other analysis. Results were similar without conditioning on local-ancestry haplotype counts (joint $\lambda$GC 0.998; *SNCA* rs10433953 $P = 1.7 \times 10^{-10}$; chromosome 12 rs10743448 $P = 9.1 \times 10^{-6}$).

*Robustness to local-ancestry assignment.* With European, Ashkenazi Jewish and South Asian tracts merged into a single West Eurasian tract, rs356182 ($P = 2.9 \times 10^{-9}$) and rs10743448 ($P = 9.3 \times 10^{-7}$) remained associated on that tract. Restricted to participants with high-confidence local-ancestry calls (posterior probability $\geq 0.8$ on both haplotypes), effects were in the same direction on every tract at both loci; at $\geq 0.9$, the subsets were too small for stable estimates (Supplementary Table 7).

*Comparison across methods.* Risk-allele effects at rs10743448 and rs78334131 at chromosome 12, and at rs356182 at *SNCA*, were concordant across SAIGE, the ATT, individual-level logistic regression, the ancestry strata, the meta-analyses and the TRACTOR-Mix tracts; at *SNCA* the CAT-PD estimates were similar to the European estimate of Leonard and colleagues (OR 1.21), whereas at chromosome 12 they were not (OR 1.01; Supplementary Fig. 9).

#### Chromosome 21 signal in the full-cohort analyses

On chromosome 21, rs67030148 (G allele frequency 0.68) approached genome-wide significance in the ATT (G allele OR 1.30, 95% CI 1.18, 1.43; $P = 6.2 \times 10^{-8}$; 5748 participants with a genotype call) and SAIGE (1.28, 95% CI 1.17, 1.41; $P = 2.8 \times 10^{-7}$). Effects were consistent across the Central Asian (OR 1.29, 95% CI 1.12, 1.49), Middle Eastern (1.21, 95% CI 1.04, 1.41), and European (1.25, 95% CI 0.97, 1.62) strata, without heterogeneity ($I^2 = 0\%$; fixed-effect meta-analysis OR 1.25, 95% CI 1.14, 1.38; $P = 4.9 \times$

$10^{-6}$). The regional plot showed a single associated haplotype spanning approximately 16.73–16.83 Mb, within the long non-coding RNA gene ENSG00000237735, about 140 kb from *MIR99AHG*, in a region without protein-coding genes within 500 kb. In European data, the variant was not associated, despite a similar allele frequency (0.69; Leonard and colleagues: OR 1.00, 95% CI 0.99, 1.01; $P = 0.94$; Nalls and colleagues: 0.97, 95% CI 0.92, 1.02; $P = 0.18$), excluding an effect of comparable size in European populations. Like the chromosome 1q32 signal, it requires replication in independent Central Eurasian cohorts (Supplementary Table 4, Supplementary Fig. 7B).

#### Conditional analysis of the *SNCA* locus

Lead variants at *SNCA* differed between analyses, spanning about 74 kb (chr4:89 704 960–89 778 628; GRCh38): rs356182 in SAIGE ($P = 1.37 \times 10^{-9}$), the ATT ($P = 6.4 \times 10^{-11}$), and both meta-analyses; rs7661330 in the Central Asian stratum ($P = 1.86 \times 10^{-8}$); and rs10433953 and rs72503734 ($r^2 = 0.998$) in TRACTOR-Mix (joint test $P = 9.8 \times 10^{-11}$; European tracts $P = 1.9 \times 10^{-9}$; Supplementary Table 5). In the genome sequencing reference panel, rs356182 had low $r^2$ with each of the other lead variants (0.17–0.20) but high $D'$ (0.80–0.90), with the major alleles in phase throughout (Supplementary Table 6B), a pattern consistent with a shared haplotype background on which allele frequencies differ, rather than with interchangeable tagging variants.

Within each ancestry stratum, conditioning on the rs356182 dosage attenuated all *SNCA* associations below genome-wide significance. In the Central Asian stratum, rs7661330 was attenuated from $P = 1.86 \times 10^{-8}$ (OR 1.46) to $P = 1.27 \times 10^{-4}$ (OR 1.40, 95% CI 1.18, 1.67); the strongest residual association was at chr4:89 899 657 ($P = 6.93 \times 10^{-6}$), and the minimum residual *P*-values were $6.21 \times 10^{-4}$ in the Middle Eastern and $9.45 \times 10^{-4}$ in the European strata (Supplementary Table 6A).

In the full cohort, GCTA-COJO stepwise selection retained rs356182 alone (joint $P = 1.53 \times 10^{-9}$). rs356182 and the second genome-wide significant SAIGE variant, rs28412513 (chr4:89 750 398; $r^2 = 0.20$, $D' = 0.90$), each attenuated below genome-wide significance when conditioned on the other, in GCTA-COJO (rs356182 $P = 1.74 \times 10^{-3}$; rs28412513 $P = 2.10 \times 10^{-3}$) and in individual-level logistic regression in 5998 unrelated participants (rs356182: OR 1.34, $P = 1.25 \times 10^{-10}$, to OR 1.23, $P = 5.16 \times 10^{-5}$; rs28412513: OR 1.44, $P = 1.48 \times 10^{-9}$, to OR 1.26, $P = 6.56 \times 10^{-4}$; ORs for the G allele at both variants; Supplementary Table 6A).

Concordant attenuation across the stratified, individual-level and summary-statistic analyses supports rs356182 as the primary *SNCA* association in CAT-PD, and rs28412513 could not be established as independent, although multiple correlated causal effects within the haplotype cannot be excluded. Fine-mapping did not resolve the causal variant (see Statistical fine-mapping).

#### Post-GWAS validation, fine-mapping and functional interrogation

#### Concordance with previously reported Parkinson’s disease risk variants

Per-study counts of index variants found, evaluable and concordant, effect-size correlations and nominally and Bonferroni-significant variants are shown in Supplementary Table 8 and Fig. 5A–D. Of the variants nominally associated in CAT-PD, all those for the European (Leonard and colleagues; 22 variants) and multi-ancestry (12) reference sets had concordant effects, as did 13 of 15 for the Latino and 11 of 13 for the East Asian sets; all Bonferroni-significant variants were concordant except one of three for the East Asian set. Results with the earlier European GWAS of Nalls and colleagues were similar to those with the multi-ancestry reference (68 of 74 evaluable variants concordant, 91.9%; $P = 1.1 \times 10^{-14}$; $r = 0.893$; Supplementary Fig. 10). The lower concordance with Leonard and colleagues (77.4%) than with Nalls and colleagues probably reflects the larger number of index variants with smaller effects in the more recent meta-analysis, which are harder to detect at the CAT-PD sample size.

#### Polygenic risk score analyses

Of the published index variants, 155 of 157 (Leonard and colleagues) and 88 of 90 (Nalls and colleagues) were available in the imputed data (Supplementary Table 9A). In the full cohort (5998 participants; 2247 cases, 3751 controls), the covariate-only model (sex, age and ten principal components) had an AUC of 0.765 and Nagelkerke $R^2$ of 0.332; addition of the Leonard score increased Nagelkerke $R^2$ by 0.027 (0.014 on the liability scale; Supplementary Table 9B; Supplementary Fig. 11). In the Central Asian subset (2001 participants; 860 cases, 1141 controls), the Leonard score ($P = 5.0 \times 10^{-18}$) increased the AUC from 0.575 to 0.647 (DeLong $P = 3.0 \times 10^{-10}$; incremental Nagelkerke $R^2$ 0.051, liability scale 0.024;

Supplementary Fig. 12). In the Middle Eastern subset (2829 participants; 619 cases, 2210 controls), it ($P = 3.0 \times 10^{-14}$) increased the AUC from 0.803 to 0.821 ($P = 1.5 \times 10^{-5}$; incremental $R^2$ 0.026, liability scale 0.018; Supplementary Fig. 13).

The score based on the loci of Nalls and colleagues gave similar results: OR per SD 1.53 (95% CI 1.44, 1.63; $P = 4.1 \times 10^{-39}$) in the full cohort, 1.49 (95% CI 1.36, 1.64; $P = 2.1 \times 10^{-16}$) in the Central Asian, and 1.61 (95% CI 1.45, 1.79; $P = 1.0 \times 10^{-18}$) in the Middle Eastern subset, with AUCs of 0.795 (DeLong $P = 6.8 \times 10^{-20}$), 0.642 ($P = 2.2 \times 10^{-9}$), and 0.827 ($P = 2.0 \times 10^{-7}$), and incremental Nagelkerke $R^2$ of 0.031, 0.045, and 0.035 (liability scale 0.016, 0.022, and 0.024; Supplementary Table 9B; Supplementary Figs 11–13). Assuming a prevalence of 1%, incremental $R^2$ on the liability scale was 0.016, 0.029 and 0.021 for the Leonard score and 0.018, 0.026 and 0.028 for the Nalls score in the full cohort and the Central Asian and Middle Eastern subsets. Discrimination did not differ significantly between the two scores in any stratum (DeLong $P = 0.075$, 0.53, and 0.063), and the bootstrap 95% CIs for the difference in incremental Nagelkerke $R^2$ (Leonard minus Nalls) included zero (full cohort −0.004, −0.011 to 0.003; Central Asian 0.005, −0.011 to 0.023; Middle Eastern −0.009, −0.021 to 0.002; Supplementary Table 9C).

Covariate-only discrimination differed between subsets mainly because of the principal components, which alone gave AUCs of 0.783 in the Middle Eastern and 0.539 in the Central Asian subset (0.758 in the full cohort), compared with 0.672 and 0.542 for sex and age, reflecting case–control differences in genetic ancestry or recruitment within the Middle Eastern subset (Supplementary Table 9D). In the Central Asian subset, where principal components alone barely discriminated cases from controls (AUC 0.539), the score was associated with Parkinson's disease to a similar extent (OR per SD 1.53), indicating that the association was unlikely to be driven by case–control differences in ancestry.

#### Fine-mapping of the *SNCA* locus

The fine-mapping window (chr4:89 200 000–90 200 000; GRCh38) contained 5123 variants from the SAIGE summary statistics, each matched to exactly one imputed dosage record (45 additional records at overlapping positions were excluded), in the 6259 SAIGE participants. Summary statistics and in-sample LD were consistent: estimate_s_rss was $8.9 \times 10^{-4}$ with covariate-residualised LD and $1.3 \times 10^{-3}$ with unadjusted LD (threshold ≤0.05), the standardised kriging difference at rs356182 was 0.42 and 0.26 (threshold ≤4), and no variant was flagged by the kriging diagnostic in either LD matrix (Supplementary Fig. 3).

In the primary model (covariate-residualised LD; up to ten causal effects), no 95% credible set met the purity threshold. Posterior inclusion probabilities were distributed across 25 variants with PIP >0.01, the highest being 0.058 (rs28412513); rs356182 had a PIP of 0.032 (Fig. 5E and F; Supplementary Fig. 14; Supplementary Table 10). In the single-effect model, rs356182 had the highest PIP (0.068), but again no credible set was formed. With unadjusted LD, one 95% credible set of 48 variants formed (coverage 0.951; minimum absolute correlation 0.863), led by rs28412513 (PIP 0.072) and containing only variants of the rs28412513 haplotype ($r^2$ 0.22–0.26 with rs356182); rs356182 was not included (PIP 0.0007).

The two associated groups of variants at *SNCA*, rs356182 and the rs28412513 haplotype, are thus each consistent with the association, and the data cannot discriminate between them: the model assigns the signal to one group or spreads it across both, depending on how LD is estimated. This is consistent with the conditional analyses, in which each group’s lead variant attenuated the other (Supplementary Table 6).

#### Conditional analysis of the chromosome 12 locus

rs10743448 and rs78334131 ($r^2 = 0.85$) each accounted for the association of the other. In individual-level analysis of 5998 unrelated participants, rs78334131 attenuated from OR 1.70 ($P = 7.0 \times 10^{-9}$) to OR 1.16 ($P = 0.50$) when conditioned on rs10743448, and rs10743448 from OR 1.77 ($P = 1.5 \times 10^{-9}$) to OR 1.54 ($P = 0.061$) when conditioned on rs78334131. In GCTA-COJO, stepwise selection retained rs10743448 alone (joint $P = 3.0 \times 10^{-9}$), and the conditional *P*-values were 0.79 for rs78334131 and 0.33 for rs10743448 (Supplementary Table 6A). The two variants therefore tag a single association signal.

#### Fine-mapping of the chromosome 12 locus

The fine-mapping window (chr12:22 950 000–23 050 000) contained 451 variants, each matched to exactly one imputed dosage record (seven additional records at overlapping positions were excluded), in the 6259 SAIGE participants. Summary statistics and in-sample LD were consistent: estimate_s_rss was $1.1 \times 10^{-4}$ with covariate-residualised and $2.0 \times 10^{-4}$ with unadjusted LD, the standardised kriging difference at rs10743448 was 1.44 and 1.21, and no variant was flagged by the kriging diagnostic (Supplementary Fig. 3). In all three models (the primary model, the single-effect model and the model with unadjusted LD), SuSiE-RSS identified one 95% credible set of two variants, rs10743448 (PIP 0.889) and rs78334131 (PIP

0.110; coverage 0.999; minimum absolute correlation 0.917); no other variant had a PIP above 0.001 (Supplementary Fig. 15). Fine-mapping thus localised the association to these two correlated variants, without resolving which is causal.

#### Technical validation of the chromosome 12 association

With genome sequencing genotypes (2904 participants, 994 cases), both variants were fully called (call rate 100%), in Hardy–Weinberg equilibrium in controls (mid-$P = 0.32$ for rs10743448 and 0.57 for rs78334131), and associated with Parkinson’s disease (C allele: rs10743448 OR 1.49, 95% CI 1.17, 1.90, $P = 1.3 \times 10^{-3}$; rs78334131 1.57, 95% CI 1.24, 1.99, $P = 2.2 \times 10^{-4}$; Supplementary Table 11A). In 2800 participants with both array and sequencing data, imputed rs10743448 dosages correlated with sequencing genotypes ($r^2$ 0.81 in the Central Asian, 0.90 in the Middle Eastern, and 0.99 in the European stratum; genotype concordance 98.2%–100%), and the directly genotyped rs78334131 was concordant in 99.9%. Of 901 BeadChips, 289 contained only cases (1562 participants) and 500 only controls (3336 participants). In the 5625 participants of the three ancestry strata, the association of rs10743448 (OR 1.84, 95% CI 1.52, 2.23; $P = 3.8 \times 10^{-10}$) persisted with BeadChip as a fixed effect (2.65, 95% CI 1.48, 4.77; $P = 1.1 \times 10^{-3}$), an estimate that derives entirely from the 733 participants (406 cases) on BeadChips containing both cases and controls; results for rs78334131 were similar. By country, rs10743448 was associated with Parkinson’s disease in Kazakhstan (OR 1.79, 95% CI 1.33, 2.42; $P = 1.4 \times 10^{-4}$), Georgia (2.08, 95% CI 1.46, 2.97; $P = 4.9 \times 10^{-5}$), and Azerbaijan (2.96, 95% CI 1.61, 5.44; $P = 4.6 \times 10^{-4}$), but not in Armenia (0.91, 95% CI 0.51, 1.65; $P = 0.77$); the Tajik sample was too small for estimation. Risk-allele frequencies in controls ranged from 0.040 (Kazakhstan) to 0.075 (Georgia).

#### Search for rarer or population-specific tagged variants

Among 11 758 variants within 500 kb of rs10743448 (minor allele count ≥3; 2904 participants with sequencing data), none was associated with Parkinson’s disease at $P < 1 \times 10^{-4}$ (Supplementary Fig. 16; Supplementary Table 11B). Conditional on rs10743448, no variant on the risk haplotype retained an association of comparable strength, and only rs78334131 ($r^2 = 0.83$, $D' = 0.92$; lead $P = 0.75$ conditional on it) and chr12:23 016 730 ($r^2 = 0.41$, $D' = 0.72$; lead $P = 0.15$) accounted for the lead association. No rarer variant in strong LD with the lead ($|D'| \geq 0.8$) accounted for it. In 1000 Genomes, the main proxies of rs10743448 showed LD of similar structure (rs78334131: $r^2 = 0.70$, $D' = 0.90$), indicating that the risk haplotype is not specific to CAT-PD.

#### External look-up of the chromosome 12 association

In the European meta-analysis of Leonard and colleagues, neither rs10743448 (OR 1.01, 95% CI 0.98, 1.03; $P = 0.51$) nor rs78334131 (OR 1.00; $P = 0.84$) was associated with Parkinson’s disease, and the CAT-PD and European estimates for rs10743448 differed significantly ($P_{\text{heterogeneity}} = 6.3 \times 10^{-9}$). Neither variant was associated in the European GWAS of Nalls and colleagues ($P = 0.92$ and 0.65), the South Asian GWAS of Kishore and colleagues, the multi-ancestry GWAS of Kim and colleagues or GP2 participants of Middle Eastern ancestry not included in CAT-PD (855 cases, 120 controls; rs10743448-C: OR 0.95, 95% CI 0.73, 1.22, $P = 0.83$; rs78334131, $P = 0.97$; Fig. 6B).

#### Population frequencies

All six prioritised variants were present across gnomAD genetic ancestry groups (Supplementary Table 12). The rs10743448 C allele had a frequency of 0.070 in CAT-PD and 0.069 in gnomAD overall, ranging from 0.027 in South Asian to 0.119 in Middle Eastern groups (non-Finnish European 0.082; East Asian 0.061; African or African American 0.046); the rs78334131 C allele had frequencies of 0.064 and 0.063, ranging from 0.022 (South Asian) to 0.092 (Middle Eastern). The risk alleles are therefore neither enriched nor rare in CAT-PD compared with other populations.

#### Functional characterisation of the chromosome 12 locus

*Variant annotation.* All six variants in LD with rs10743448 (rs10743448, rs78334131, rs7316156, rs80184703, rs75354144 and rs10842093; $r^2$ 0.71–0.85 with the lead) were intronic, non-coding-transcript variants within the long non-coding RNA gene *LINC02955* (canonical transcript ENST00000538317; VEP impact ‘modifier’). None was a coding, canonical splice-site or predicted loss-of-function variant, and none overlapped an annotated Ensembl regulatory feature. The nearest protein-coding gene, *ETNK1*, lies about 340 kb away (Supplementary Table 12; Supplementary Fig. 17A). Absence of an Ensembl regulatory annotation was not taken as evidence of absent regulatory activity, because such annotations vary by database, tissue and cell type.

*Regional molecular-QTL interrogation.* The prespecified look-up of brain eQTL and sQTL data across chr12:22 000 000–23 500 000 (GTEx v8 brain tissues; BrainSeq, QTD000055; CommonMind dorsolateral prefrontal cortex, QTD000079; accessed July 2026) returned 241 regional lead-QTL records (228 GTEx eQTLs, eight CommonMind and five BrainSeq sQTLs), of which 25 had $P < 1 \times 10^{-5}$ and five $P < 5 \times 10^{-8}$; the strongest was a cerebellar *ST8SIA1* eQTL ($P = 1.5 \times 10^{-25}$; Supplementary Table 13). Signals involved several nearby transcripts, including *LINC02955* and *ETNK1*, but no single transcript was consistently supported across datasets. Four signals with full regional summary statistics were tested for colocalisation (Supplementary Fig. 18).

*Colocalisation.* None of the four comparisons met the prespecified threshold for a shared causal variant (PP.H4 ≥0.80). PP.H4 was 0.059 for the GTEx amygdala *ETNK1* eQTL and 0.063 for the GTEx cortex *LINC02955* eQTL; both comparisons mainly favoured an association with Parkinson’s disease without a corresponding molecular-QTL association (PP.H1 0.649 and 0.640). For the BrainSeq *ST8SIA1* and CommonMind *LINC02955* sQTLs, PP.H4 was below 0.001 and PP.H3 0.989 and 0.990, favouring distinct causal variants (Supplementary Fig. 17B; Supplementary Fig. 18F; Supplementary Table 13).

*ENCODE candidate cis-regulatory elements.* None of the six variants directly overlapped an ENCODE candidate cis-regulatory element, whether promoter-like, enhancer-like or CTCF-associated (Supplementary Fig. 17D; Supplementary Table 12). This does not exclude regulatory activity involving elements, tissues or cellular states not represented in the ENCODE Registry.

*Brain chromatin states.* Across eight Roadmap adult brain epigenomes, 44 of 48 variant-by-epigenome annotations were quiescent and four were weakly Polycomb-repressed (rs10743448 and rs78334131 in the angular and cingulate gyri); no active promoter or enhancer state was observed for any variant (Supplementary Fig. 17C; Supplementary Table 12).

*PsychENCODE.* Exact matching against PsychENCODE adult-brain resources identified 54 cis-eQTL records involving 18 genes for three of the six variants; three records involved *ETNK1* and three *LINC02955*, none nominally significant (minimum $P = 0.53$ and 0.51). No valid isoQTL match was identified (Supplementary Fig. 17D; Supplementary Table 12). The three variants absent from the cis-eQTL data were treated as having missing coverage, not as evidence against a regulatory effect.

*Activity-by-Contact and Hi-C.* No Activity-by-Contact enhancer–gene link, exact or within ±5 kb, involved any of the six variants, including links to *ETNK1* or *LINC02955* (Supplementary Fig. 17D; Supplementary Table 12). As a qualitative complement, manual inspection of four adult NeuN-positive cortical Hi-C maps (GSE229816) showed no reproducible contact between the association region and *ETNK1*; this review was not treated as a formal analysis. Interactions in untested cell types, developmental stages or regulatory states cannot be excluded.

*AlphaGenome prediction.* AlphaGenome predicted only negligible changes in chromatin accessibility (maximum absolute relative DNase-seq or ATAC-seq change 0.33%–0.52% across variants), one small retained RNA event for rs10842093 in GTEx caudate (log fold change in area under the curve 0.003), and no splice-junction or CTCF or EZH2 binding events (Supplementary Fig. 19; Supplementary Table 12). These exploratory predictions were not used to nominate a causal variant or effector gene.

*Overall interpretation.* Fine-mapping localised the association to rs10743448 and rs78334131 (see Fine-mapping of the chromosome 12 locus), but across variant annotation, molecular-QTL interrogation, colocalisation, regulatory annotation, chromatin states, sequence-based prediction and enhancer–gene mapping, no convergent evidence implicated *LINC02955*, *ETNK1* or another transcript as the effector gene. The causal variant, effector gene and biological mechanism underlying the association therefore remain unresolved.

### Supplementary figures

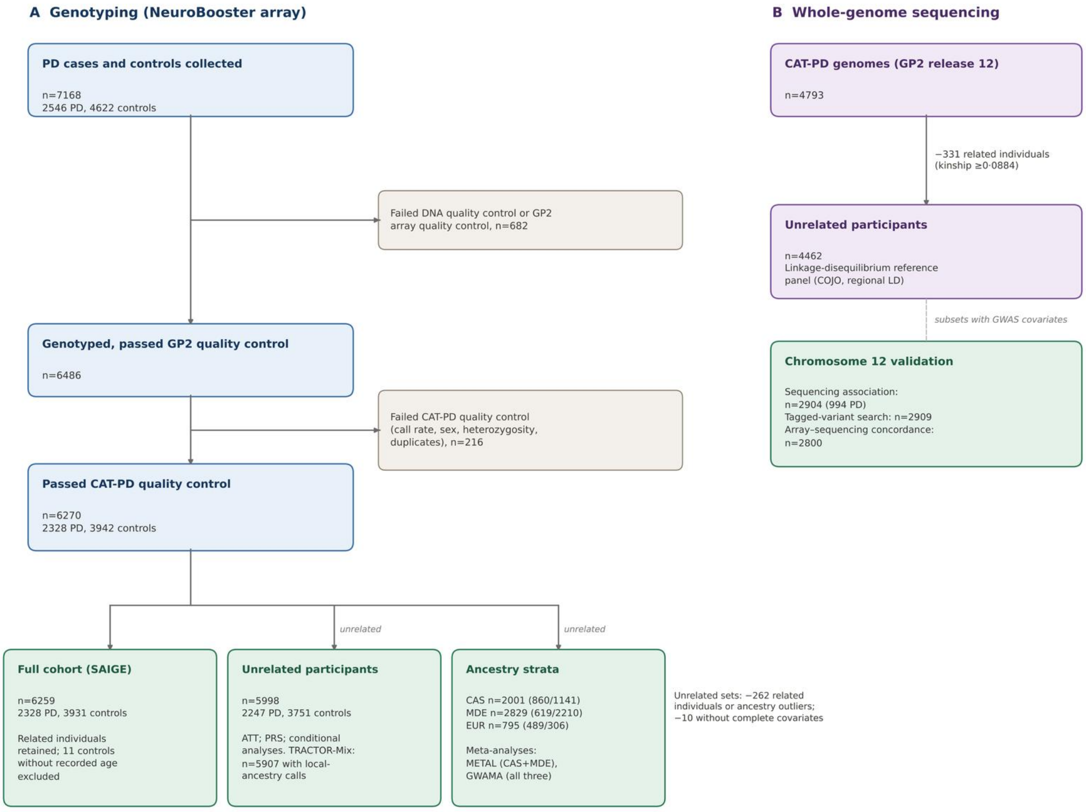


**Supplementary Figure 1 Participant flow and quality control in the CAT-PD genome-wide association study.**

(**A**) Genotyping with the NeuroBooster array: Parkinson’s disease cases and controls collected, exclusions at each quality-control stage and the participants included in each association analysis. Participants whose samples failed DNA quality control (and were not genotyped) or GP2 array quality control are shown together, as the difference between participants collected and genotype samples released; released samples included duplicate samples of some participants, which were removed during CAT-PD quality control. The full-cohort SAIGE analysis retained related individuals, modelled with a genetic relationship matrix; unrelated participants (after exclusion of related individuals and ancestry outliers) were used for the Cochran–Armitage trend test (ATT), polygenic risk scores, individual-level conditional analyses and TRACTOR-Mix (participants with local-ancestry calls); ancestry-stratified analyses included unrelated participants of Central Asian (CAS), Middle Eastern (MDE), and European (EUR) ancestry, combined by meta-analysis. Numbers in parentheses are Parkinson’s disease cases/controls. (**B**) Genome sequencing (GP2 release 12): genomes of

CAT-PD participants, the unrelated linkage-disequilibrium reference panel and the subsets used to validate the chromosome 12 association. CAT-PD quality control used the GWASQC pipeline. GWAMA=Genome-Wide Association Meta-Analysis. LD=linkage disequilibrium.

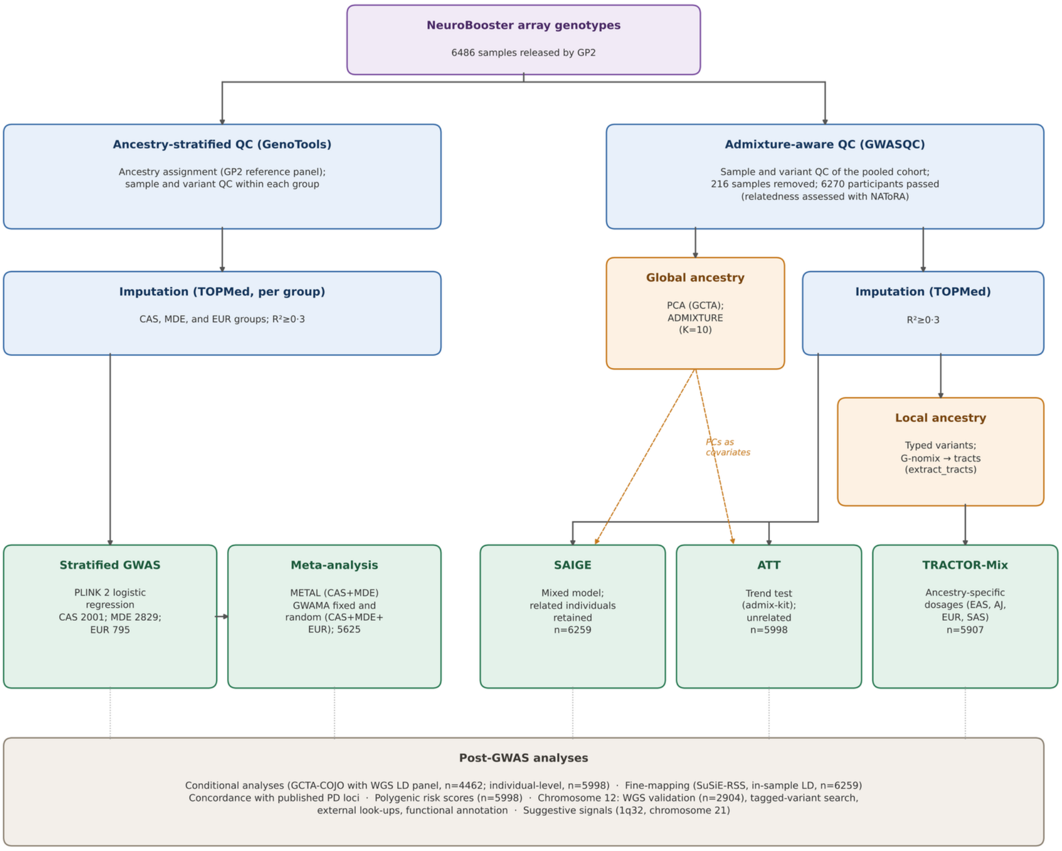



**Supplementary Figure 2 Genotype processing, ancestry inference and association analyses.**

Genotype data for 6486 samples released by GP2 were processed in two parallel streams. In the ancestry-stratified stream, GenoTools assigned genetically inferred ancestry and performed quality control within each ancestry group; the Central Asian (CAS), Middle Eastern (MDE), and European (EUR) groups were imputed separately (TOPMed) and analysed by logistic regression (PLINK 2), and the results combined by meta-analysis (METAL for CAS and MDE; GWAMA fixed and random effects for all three). In the admixture-aware stream, GWASQC performed quality control of the pooled cohort (216 samples removed; 6270 participants passed), with relatedness assessed by NAToRA, before imputation (TOPMed) and association testing with SAIGE (full cohort, related individuals retained) and the Cochran–Armitage trend test (ATT; unrelated participants). Principal components (GCTA) were used as covariates, and global ancestry was also estimated with supervised ADMIXTURE. Local ancestry was inferred with G-nomix from directly genotyped variants, and ancestry-specific dosages were extracted for TRACTOR-Mix. Numbers are participants in each analysis (Supplementary Fig. 1). Post-GWAS analyses used the genome sequencing linkage-disequilibrium reference panel (GCTA-COJO) or in-sample linkage disequilibrium (fine-mapping). ATT=Cochran–Armitage trend test. GWAMA=Genome-Wide Association Meta-Analysis. LD=linkage disequilibrium. PCA=principal component analysis. QC=quality control. WGS=whole-genome sequencing.

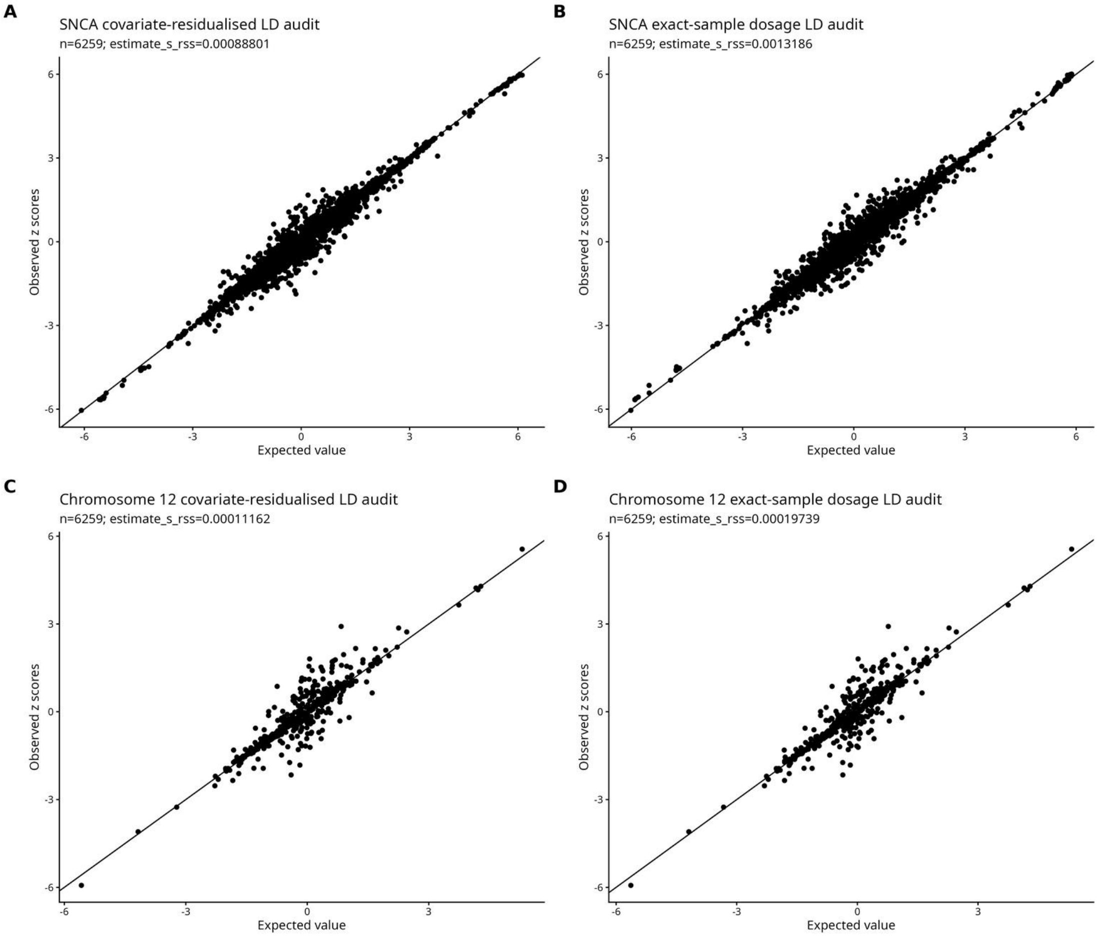


**Supplementary Figure 3 Consistency between summary statistics and in-sample linkage disequilibrium at SNCA and chromosome 12.**

Observed z scores from the full-cohort SAIGE analysis plotted against those expected from the z scores of neighbouring variants and in-sample linkage disequilibrium (susieR kriging_rss), for the variants in the fine-mapping windows at *SNCA* (A, B; 5123 variants, chr4:89.2–90.2 Mb) and chromosome 12 (C, D; 451 variants, chr12:22.95–23.05 Mb), with linkage disequilibrium estimated in the 6259 SAIGE participants from covariate-residualised (A, C; primary analysis) and unadjusted (B, D) imputed dosages. The line indicates equality. estimate_s_rss values (shown above each panel) were below the prespecified threshold of 0.05 at both loci, and no variant was flagged as an outlier.

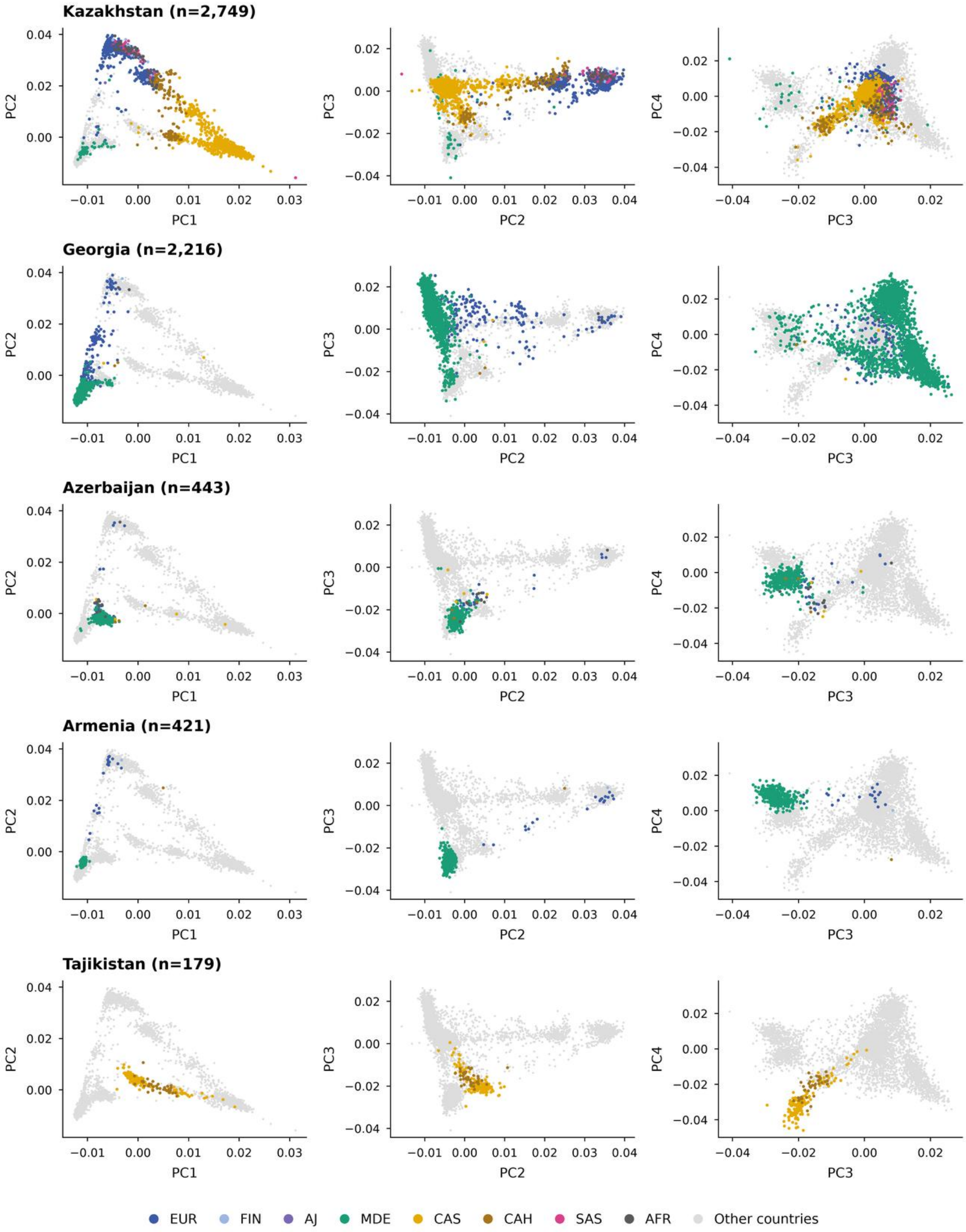


**Supplementary Figure 4 Principal components by country of recruitment.**

The first four principal components are shown pairwise (PC1 *vs* PC2, PC2 *vs* PC3 and PC3 *vs* PC4) for participants from Kazakhstan ($n$ = 2749), Georgia ($n$ = 2216), Azerbaijan ($n$ = 443), Armenia ($n$ = 421), and Tajikistan ($n$ = 179). In each row, participants from the named country are coloured by genetically inferred ancestry, and all other CAT-PD participants are shown in grey for reference (6008 participants in total, as in Fig. 2A). Axes are identical across rows. AFR=African. AJ=Ashkenazi Jewish. CAH=complex admixture history. CAS=Central Asian. EUR=European. FIN=Finnish. MDE=Middle Eastern. PC=principal component. SAS=South Asian

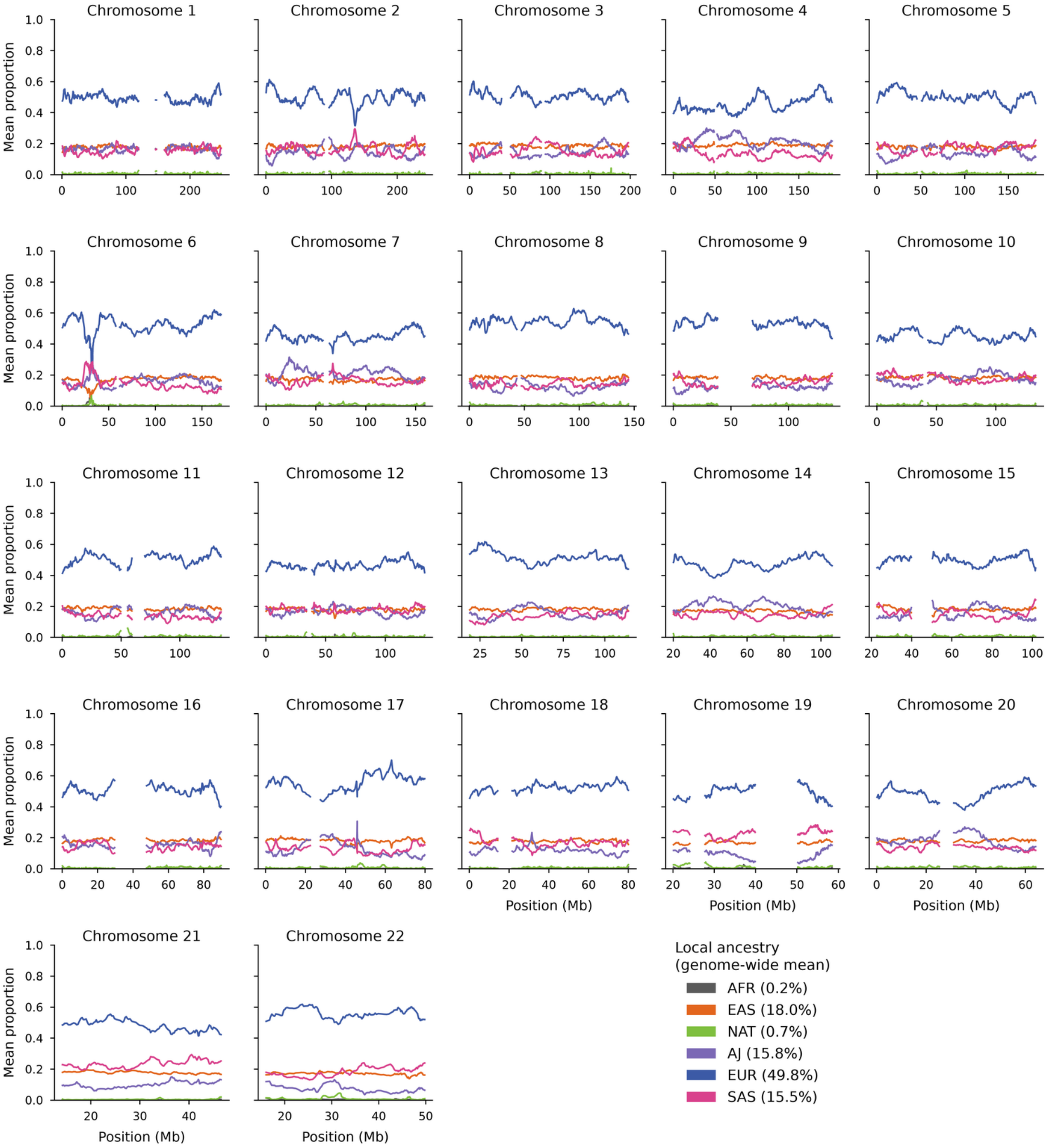


**Supplementary Figure 5 Mean local ancestry proportions along the autosomes.**

Local ancestry was inferred with G-nomix in 5918 participants and averaged across individuals within each inference window, for chromosomes 1–22 (positions in Mb, GRCh38). Each line shows the mean proportion of one reference ancestry; windows are plotted at their midpoint, and the genome-wide mean for each ancestry, weighted by window length and computed over all windows, is given in the key. Windows longer than 2 Mb (25 windows, covering 7.2% of the windowed genome), which span centromeres or regions with few genotyped variants after intersection with the reference panel, are not shown and appear as gaps. Narrow excursions in the major histocompatibility complex on chromosome 6, near *LCT* on chromosome 2 and at the 17q21.31 inversion reflect known limits of local ancestry inference in regions under strong selection or with long, non-recombining haplotypes, rather than true shifts in ancestry. Because the reference panel includes no Central Asian, Middle Eastern or Caucasus groups, labels indicate genetic similarity to the reference groups. AFR=African. AJ=Ashkenazi Jewish. EAS=East Asian. EUR=European. NAT=Native American. SAS=South Asian.

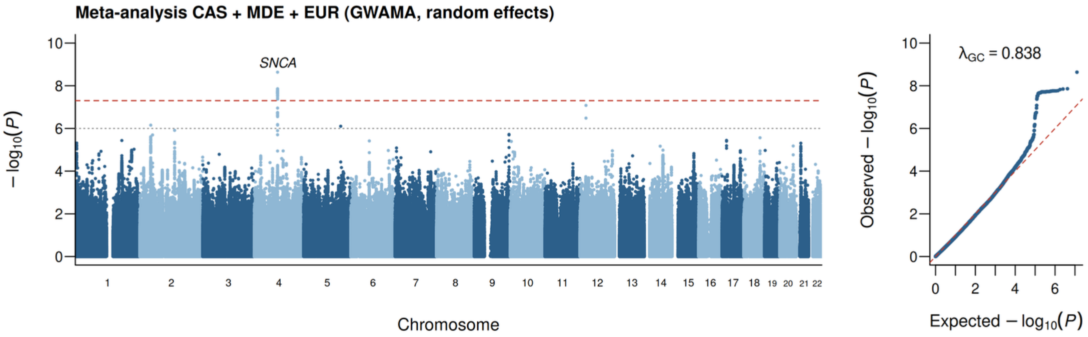


**Supplementary Figure 6 Random-effects meta-analysis of the Central Asian, Middle Eastern and European ancestry strata.**

Manhattan plot (left) and quantile–quantile plot (right) for the random-effects meta-analysis (GWAMA) of 6 303 491 variants in 5625 participants. In the Manhattan plot, each point represents a variant at its GRCh38 position; the red dashed line indicates genome-wide significance ($P = 5 \times 10^{-8}$) and the grey dotted line $P = 1 \times 10^{-6}$. *SNCA* was the only genome-wide significant locus (rs356182-G: OR 1.32, 95% CI 1.21, 1.45; $P = 2.3 \times 10^{-9}$), unchanged from the fixed-effect analysis because no heterogeneity was present; the chromosome 1q32 signal (rs17016736-G: OR 1.51, 95% CI 1.23, 1.85; $P = 6.6 \times 10^{-5}$) was not genome-wide significant. The chromosome 12 locus (*LINC02955*; rs10743448-C: OR 1.90, 95% CI 1.50, 2.40; $P = 8.3 \times 10^{-8}$) approached genome-wide significance; it was included from the Middle Eastern and European strata only, because its lead variant fell below the minor-allele-frequency threshold in the Central Asian stratum, and was genome-wide significant in the full-cohort analyses (Fig. 4). In the quantile–quantile plot, observed $-\log_{10}(P)$ values are compared with those expected under the null; the genomic-control factor (λGC 0.838) reflects the expected conservatism of random-effects meta-analysis. GWAMA=Genome-Wide Association Meta-Analysis. OR=odds ratio. λGC=genomic-control factor.

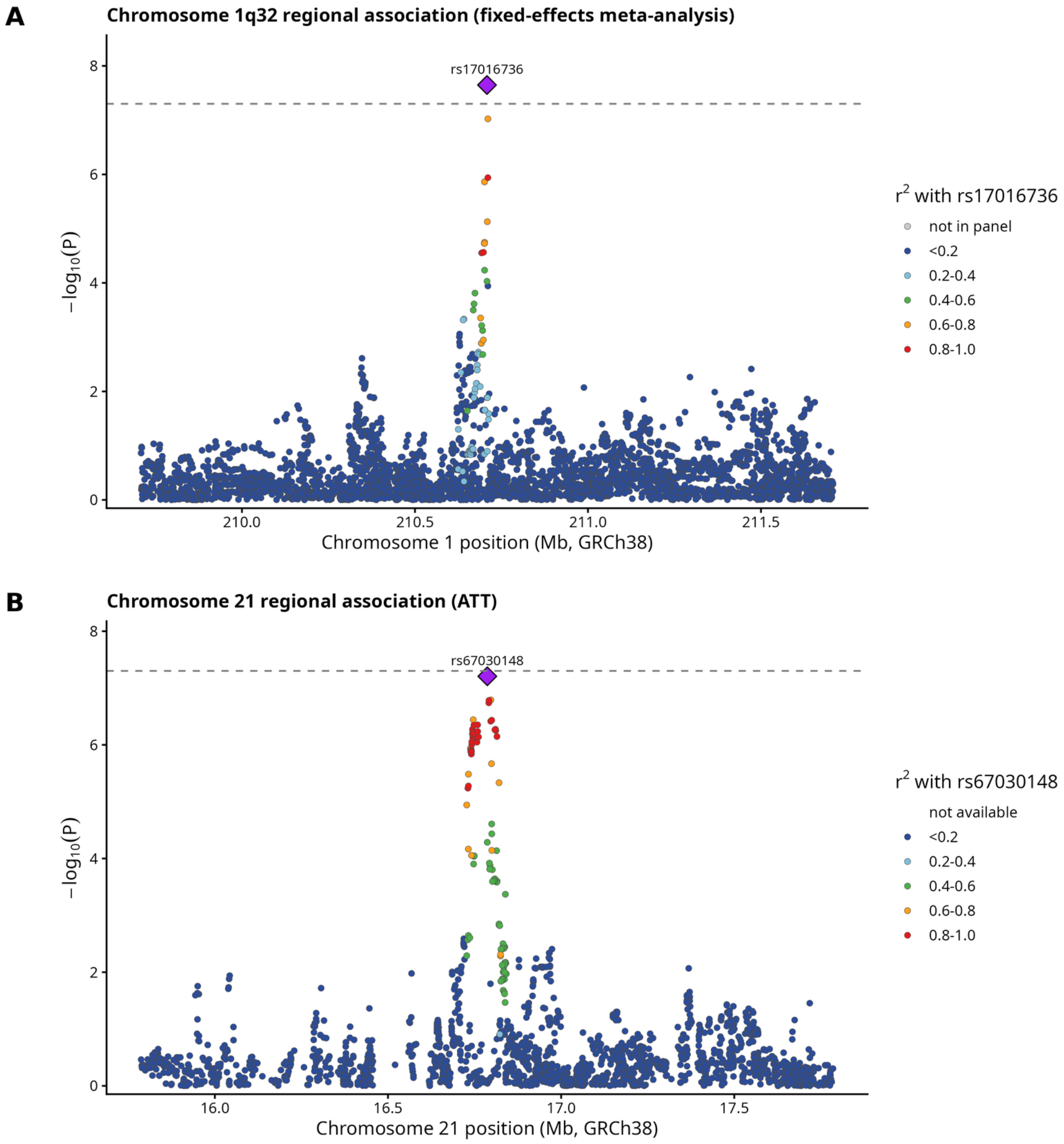



**Supplementary Figure 7 Regional association at the suggestive chromosome 1q32 and 21 signals.**

(**A**) Chromosome 1q32: fixed-effect meta-analysis of the Central Asian, Middle Eastern and European strata (GWAMA) for ±1 Mb around rs17016736 (purple diamond), which lies in *KCNH1*; variants are coloured by linkage disequilibrium ($r^2$) with rs17016736 in the CAT-PD genome sequencing reference panel (4462 unrelated participants). (**B**) Chromosome 21: ATT in 5998 unrelated participants for ±1 Mb around rs67030148 (purple diamond), which lies within the long non-coding RNA gene ENSG00000237735; variants are coloured by $r^2$ with rs67030148 estimated among the same participants. The dashed line indicates genome-wide significance ($P = 5 \times 10^{-8}$). Positions are on GRCh38. ATT=Cochran–Armitage trend test. GWAMA=Genome-Wide Association Meta-Analysis.

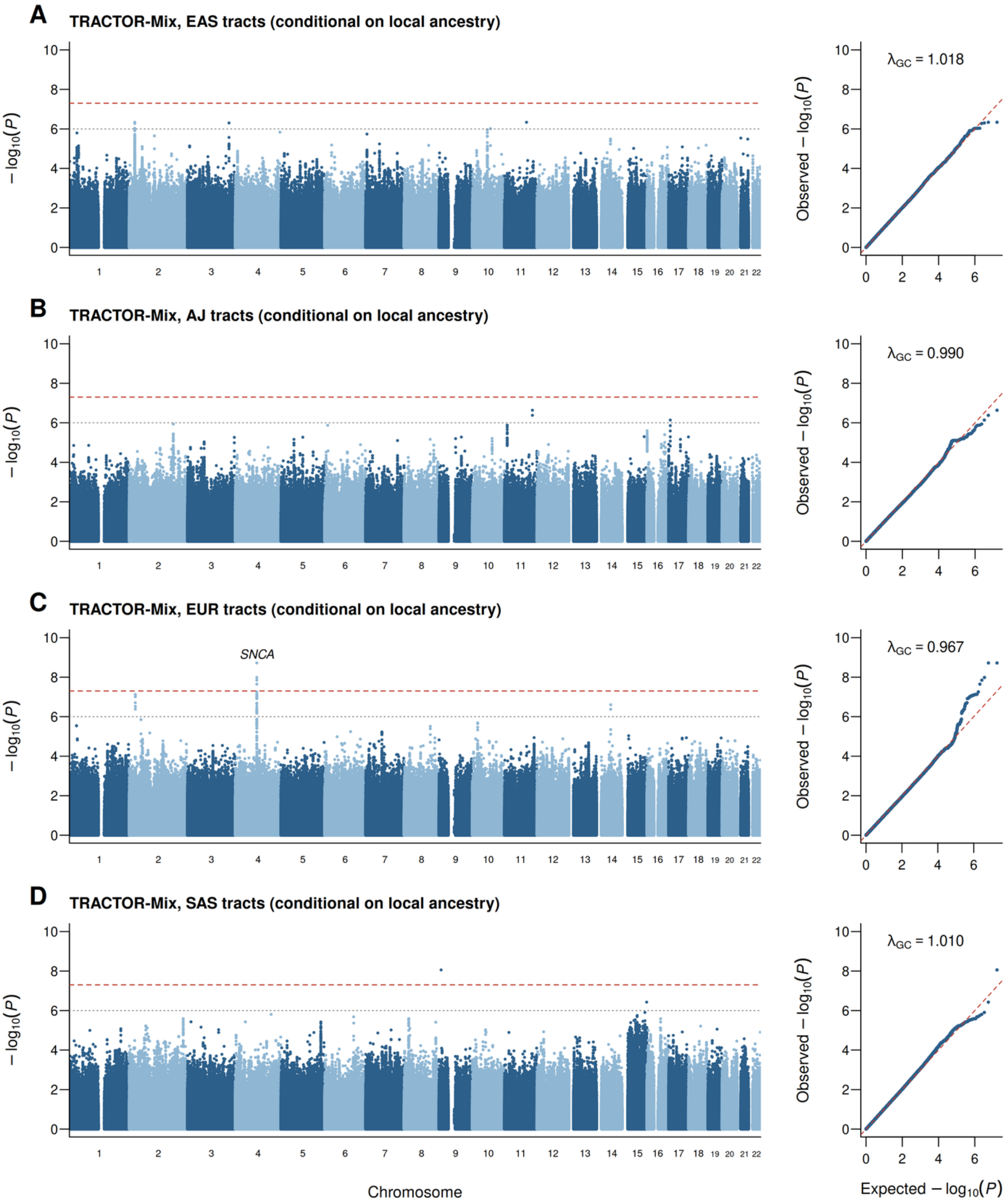


**Supplementary Figure 8 Local-ancestry-aware association analyses by ancestry tract.**

Manhattan plots (left) and quantile–quantile plots (right) for TRACTOR-Mix analyses of East Asian (**A**), Ashkenazi Jewish (**B**), European (**C**), and South Asian (**D**) local-ancestry tracts in 5907 participants, from the model conditional on local-ancestry haplotype counts and adjusted for sex, age and ten principal components (the joint test across tracts is shown in Fig. 4C). In the Manhattan plots, each point represents a variant at its GRCh38 position; the red dashed line indicates genome-wide significance ($P = 5 \times 10^{-8}$) and the grey dotted line $P = 1 \times 10^{-6}$. *SNCA* was genome-wide significant on European tracts (rs10433953; $P = 1.9 \times 10^{-9}$). The single genome-wide significant variant on South Asian tracts, on chromosome 9 (rs149291984; $P = 8.8 \times 10^{-9}$), was low-frequency and not supported by any other analysis. Quantile–quantile plots compare observed with expected $-\log_{10}(P)$, with the genomic-control factor shown in each panel. AJ=Ashkenazi Jewish. EAS=East Asian. EUR=European. SAS=South Asian. λGC=genomic-control factor.

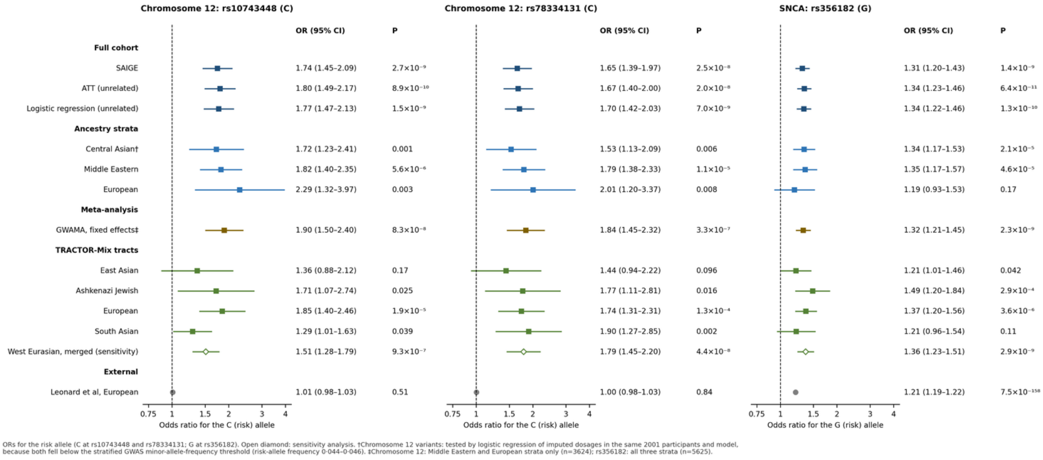


**Supplementary Figure 9 Odds ratios for the chromosome 12 and *SNCA* risk alleles across CAT-PD association analyses and in European data.**

Odds ratios (95% CI) for the rs10743448 C and rs78334131 C risk alleles at chromosome 12, and for the rs356182 G risk allele at *SNCA* (positive control), in the full-cohort SAIGE, ATT and individual-level logistic regression analyses (the latter two in unrelated participants), the Central Asian, Middle Eastern and European ancestry strata, the GWAMA fixed-effect meta-analysis and the TRACTOR-Mix East Asian, Ashkenazi Jewish, European and South Asian tracts (conditional model), with the merged West Eurasian tract as a sensitivity analysis (open diamonds), and in the European meta-analysis of Leonard and colleagues. The CAT-PD analyses share participants and were not combined. Chromosome 12 Central Asian estimates were obtained by logistic regression of imputed dosages in the same 2001 participants, because both variants fell below the minor-allele-frequency threshold of the stratified GWAS; the chromosome 12 meta-analysis therefore combined the Middle Eastern and European strata only ($n = 3624$), whereas the *SNCA* meta-analysis combined all three strata ($n = 5625$). ATT=Cochran–Armitage trend test. GWAMA=Genome-Wide Association Meta-Analysis. OR=odds ratio.

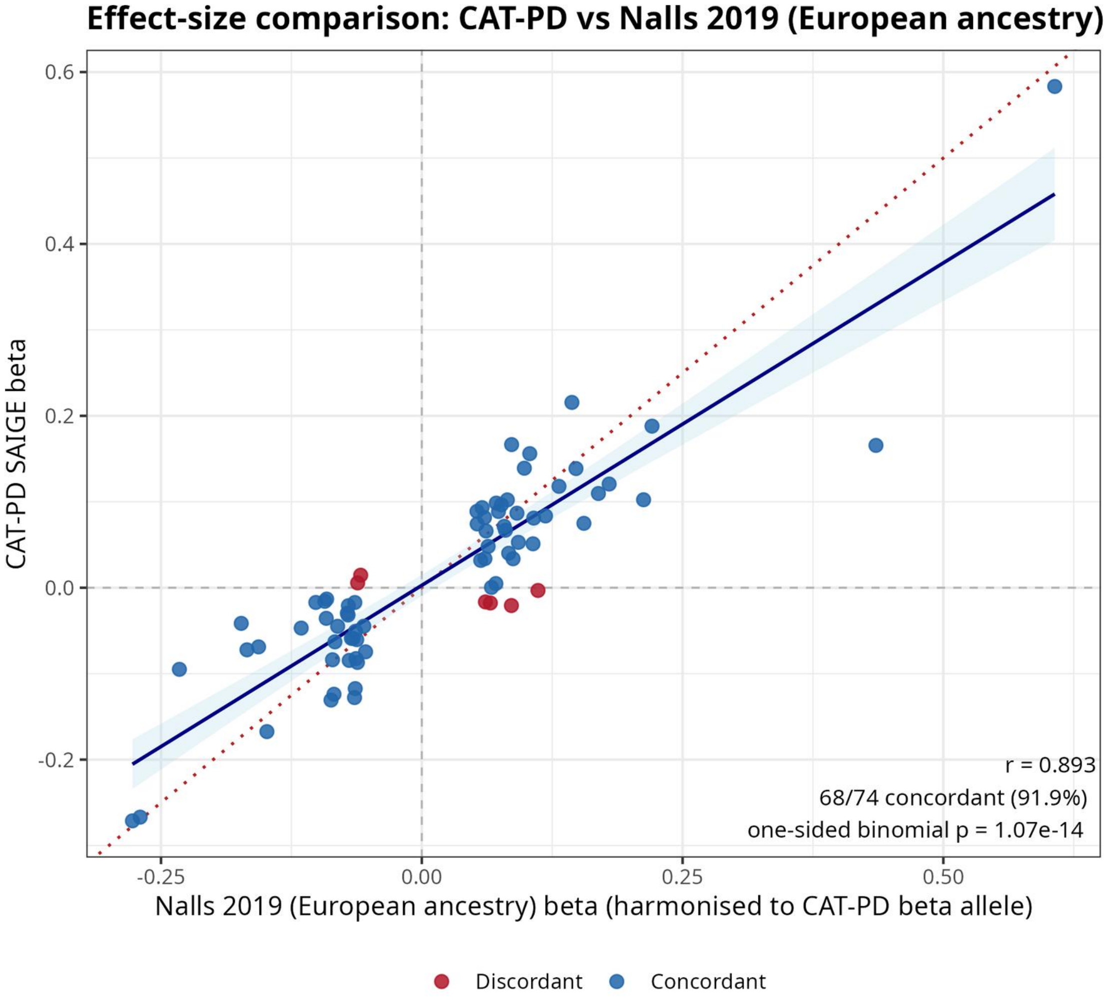


**Supplementary Figure 10 Concordance of CAT-PD effect estimates with those of Nalls and colleagues.**

Effect estimates (β, log odds ratio) at the European Parkinson’s disease risk variants of Nalls and colleagues in the CAT-PD SAIGE analysis, compared with the published estimates aligned to the CAT-PD effect allele, for 74 evaluable variants (strand-ambiguous variants excluded). Blue points indicate directionally concordant and red points discordant effects; the blue line is the fitted linear regression with its 95% CI, and the red dotted line indicates equal effects. Pearson’s *r*, the number of concordant variants and the one-sided exact binomial *P*-values are shown in the panel. Results for the other reference sets are shown in Fig. 5A–D.

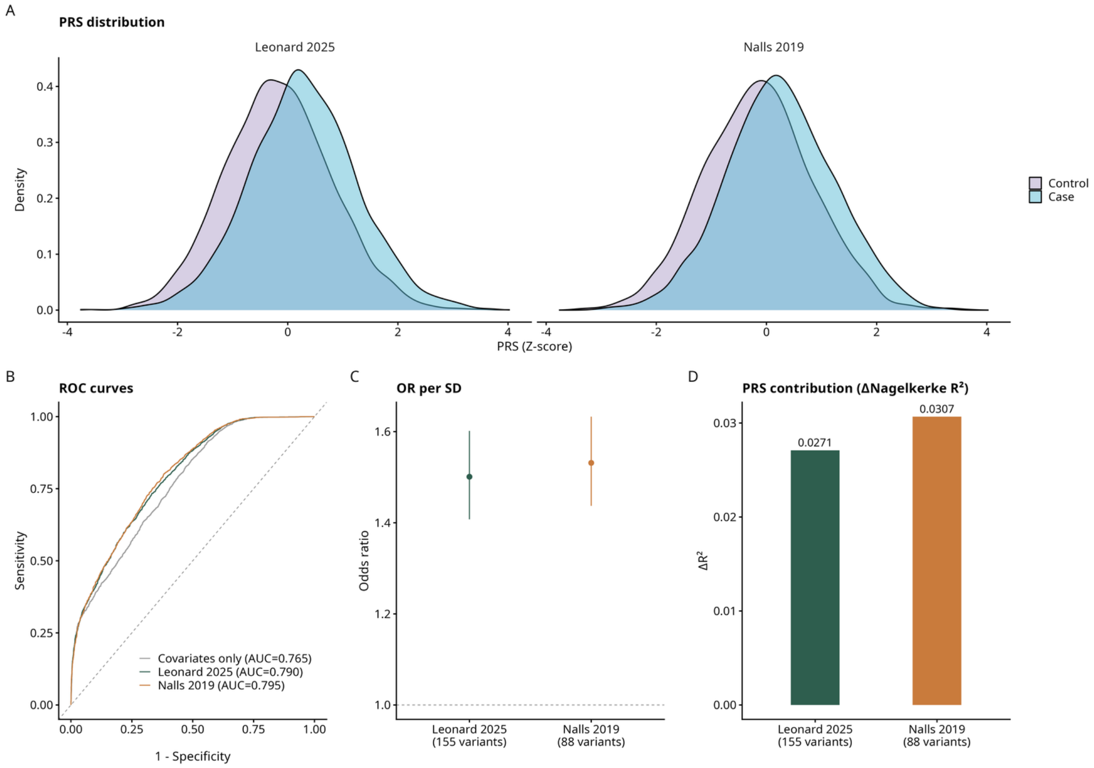


**Supplementary Figure 11 Polygenic risk scores in the full cohort.**

(**A**) Distribution of the standardised scores based on the loci of Leonard and colleagues (155 variants) and Nalls and colleagues (88 variants) in cases and controls. (**B**) ROC curves for the covariate-only model (sex, age and ten principal components) and for the models additionally including each score; the dashed line indicates chance discrimination. (**C**) OR (95% CI) per SD of each score; the dashed line indicates an OR of 1. (**D**) Incremental Nagelkerke $R^2$ of each score relative to the covariate-only model (values above the bars). Analyses included 5998 unrelated participants (2247 cases, 3751 controls); scores were standardised within the cohort. Results for the Leonard score are also shown in Fig. 5G–J. AUC=area under the ROC curve. OR=odds ratio. PRS=polygenic risk score. ROC=receiver operating characteristic.

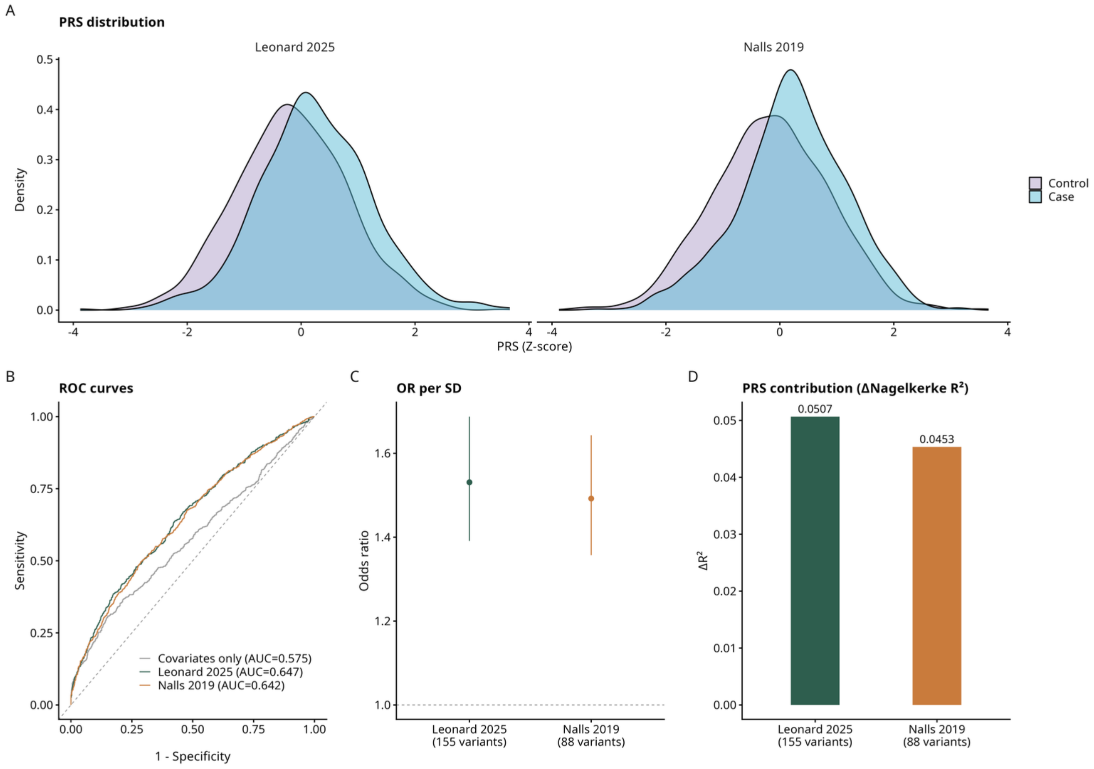


**Supplementary Figure 12 Polygenic risk scores in the Central Asian subset.**

(**A**) Distribution of the standardised Leonard and Nalls scores in cases and controls. (**B**) ROC curves for the covariate-only model (sex, age and ten principal components) and for the models additionally including each score; the dashed line indicates chance discrimination. (**C**) OR (95% CI) per SD of each score; the dashed line indicates an OR of 1. (**D**) Incremental Nagelkerke $R^2$ of each score relative to the covariate-only model (values above the bars). Analyses included 2001 participants of Central Asian ancestry (860 cases, 1141 controls); scores were standardised within the subset, so ORs per SD are internal to the subset. AUC=area under the ROC curve. OR=odds ratio. PRS=polygenic risk score. ROC=receiver operating characteristic.

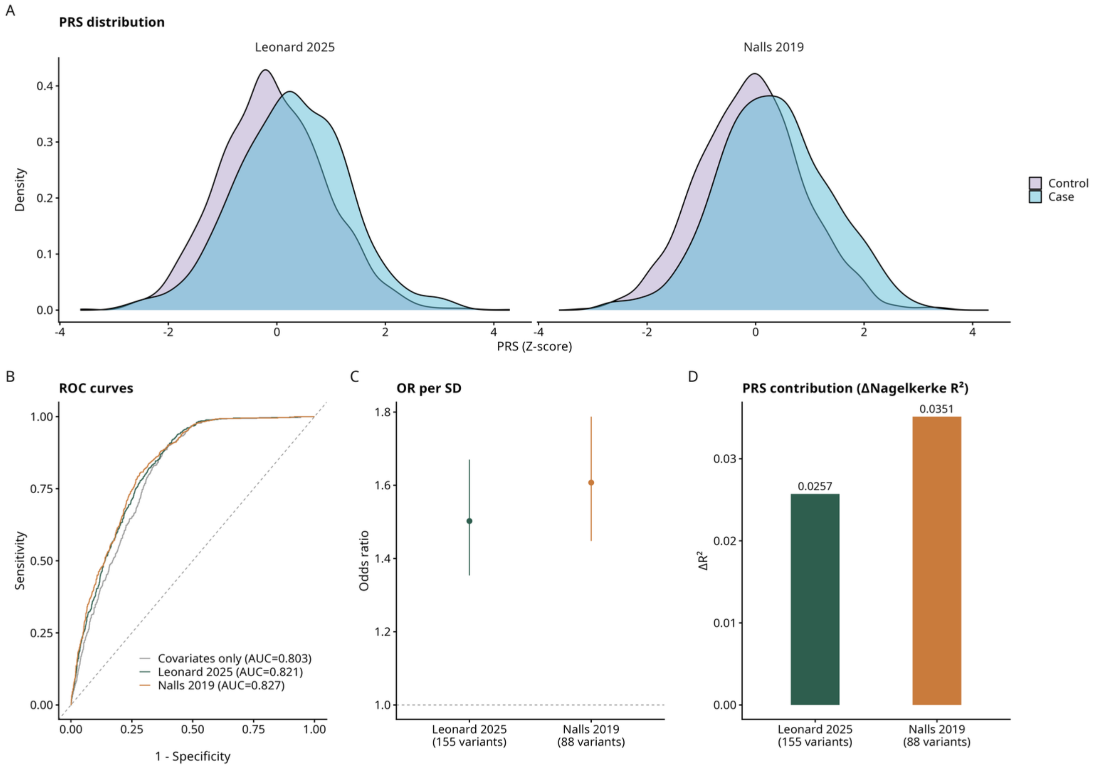


**Supplementary Figure 13 Polygenic risk scores in the Middle Eastern subset.**

(**A**) Distribution of the standardised Leonard and Nalls scores in cases and controls. (**B**) ROC curves for the covariate-only model (sex, age and ten principal components) and for the models additionally including each score; the dashed line indicates chance discrimination. (**C**) OR (95% CI) per SD of each score; the dashed line indicates an OR of 1. (**D**) Incremental Nagelkerke $R^2$ of each score relative to the covariate-only model (values above the bars). Analyses included 2829 participants of Middle Eastern ancestry (619 cases, 2210 controls); scores were standardised within the subset, so ORs per SD are internal to the subset. The high covariate-only AUC reflects discrimination by the principal components (Supplementary Table 9D). AUC=area under the ROC curve. OR=odds ratio. PRS=polygenic risk score. ROC=receiver operating characteristic.

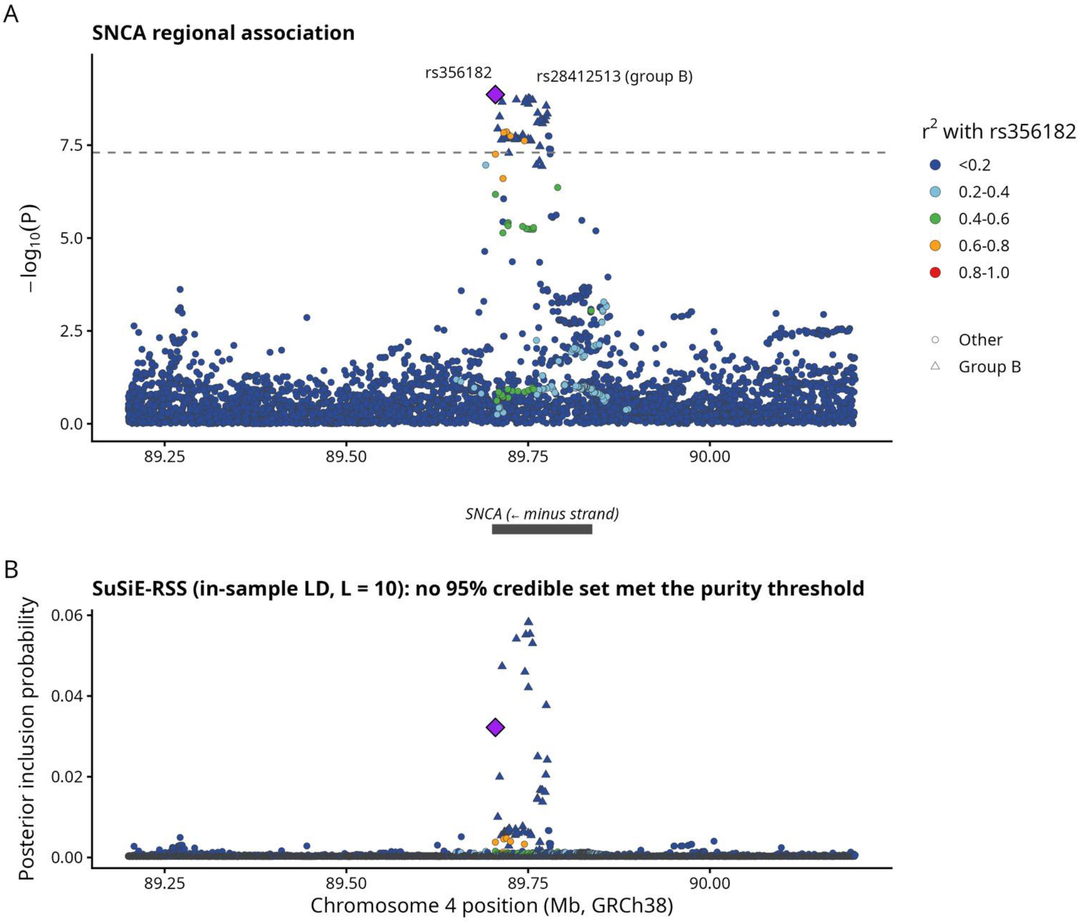



**Supplementary Figure 14 Fine-mapping of the *SNCA* locus across the full analysis window.**

(**A**) Regional association with Parkinson’s disease (SAIGE) across the 1 Mb fine-mapping window, chr4:89.2–90.2 Mb (GRCh38; 5123 variants). Variants are coloured by $r^2$ with the lead variant rs356182 (purple diamond), estimated from in-sample linkage disequilibrium in the 6259 GWAS participants (imputed dosages residualised on the GWAS covariates). Triangles mark a haplotype of 60 variants in near-complete linkage disequilibrium ($r^2 \geq 0.8$) with rs28412513 (group B; $r^2 = 0.19$ with rs356182). The dashed line indicates genome-wide significance ($P = 5 \times 10^{-8}$); the grey bar shows the position of *SNCA*, which is transcribed from the minus strand. (**B**) Posterior inclusion probabilities from SuSiE-RSS (up to ten causal effects) using the same in-sample linkage disequilibrium; no 95% credible set met the purity threshold (minimum absolute correlation 0.5). A zoomed view is shown in Fig. 5E and F.

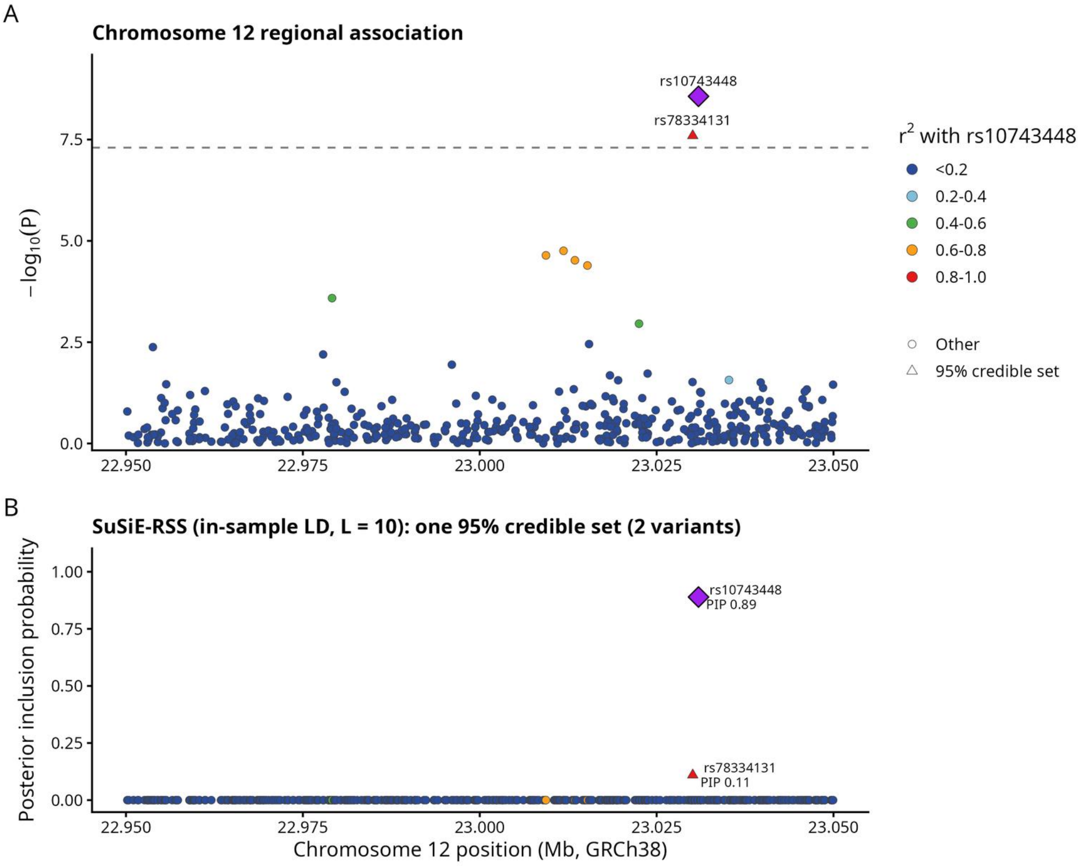


**Supplementary Figure 15 Fine-mapping of the chromosome 12 locus.**

(**A**) Regional association with Parkinson’s disease (SAIGE) across the fine-mapping window, chr12:22.95–23.05 Mb (GRCh38; 451 variants). Variants are coloured by $r^2$ with the lead variant rs10743448 (purple diamond), estimated from in-sample linkage disequilibrium in the 6259 GWAS participants (imputed dosages residualised on the GWAS covariates); the triangle marks rs78334131, the other member of the 95% credible set. The dashed line indicates genome-wide significance ($P = 5 \times 10^{-8}$). (**B**) Posterior inclusion probabilities from SuSiE-RSS (up to ten causal effects) using the same in-sample linkage disequilibrium: the single 95% credible set contained rs10743448 (PIP 0.89) and rs78334131 (PIP 0.11), and all other variants had PIPs below 0.001. GWAS=genome-wide association study. PIP=posterior inclusion probability.

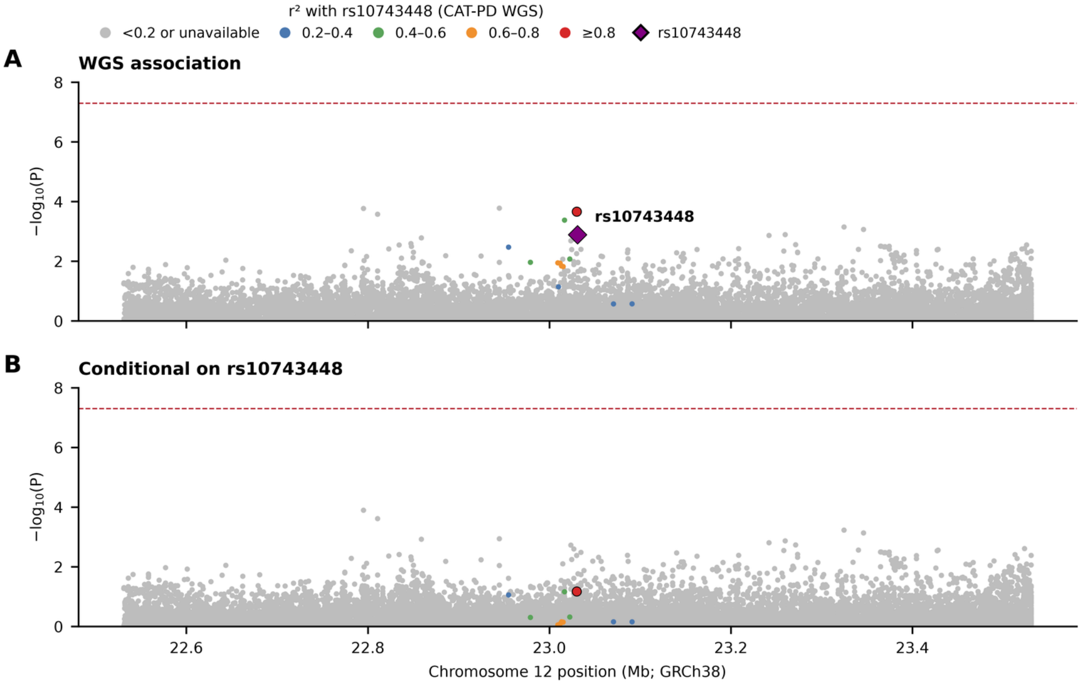



**Supplementary Figure 16 Regional association at the chromosome 12 locus with genome sequencing genotypes.**

(**A**) Association with Parkinson’s disease of 11 758 variants (minor allele count ≥3) within 500 kb of rs10743448 (chr12:22.53–23.53 Mb, GRCh38), using genome sequencing genotypes in 2904 participants, by logistic regression adjusted for sex, age and ten principal components. (**B**) The same analysis conditional on rs10743448. Variants are coloured by $r^2$ with rs10743448 (purple diamond in A) in the CAT-PD genome sequencing data; the red dashed line indicates genome-wide significance ($P = 5 \times 10^{-8}$). No variant in the region was more strongly associated than the lead haplotype, and conditioning on rs10743448 removed the association of the variants in linkage disequilibrium with it. WGS=whole-genome sequencing.

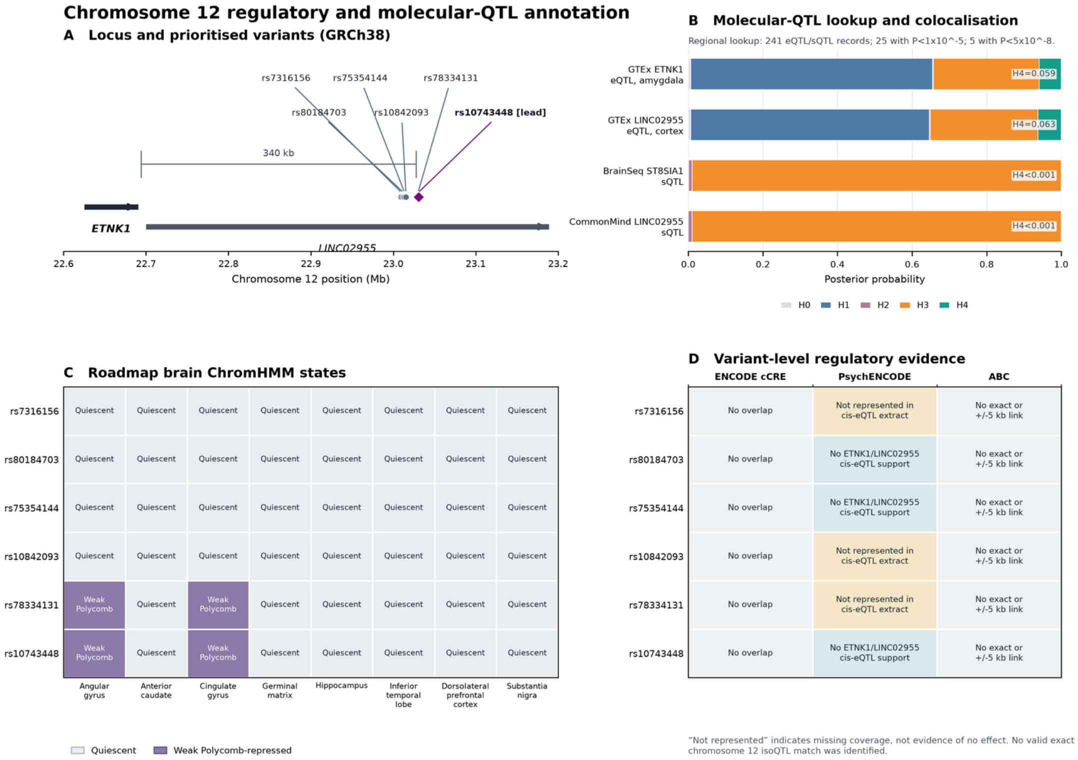


**Supplementary Figure 17 Regulatory and molecular-QTL annotation of the chromosome 12 locus.**

(**A**) GRCh38 positions of the six prioritised variants, in linkage disequilibrium with the lead variant rs10743448 ($r^2$ 0.71–0.85), relative to *LINC02955* and *ETNK1*; the 340 kb distance is from the end of *ETNK1* to rs10743448. (**B**) Posterior probabilities from Bayesian colocalisation of the Parkinson’s disease association with four brain molecular QTLs; the regional look-up returned 241 eQTL and sQTL records, of which 25 had $P < 1 \times 10^{-5}$ and five $P < 5 \times 10^{-8}$. No comparison supported a shared causal variant (maximum PP.H4 0.063); the sQTL comparisons favoured distinct causal variants (H3), and the eQTL comparisons mainly an association with Parkinson’s disease alone (H1). (**C**) Roadmap Epigenomics 15-state ChromHMM annotations in eight adult brain epigenomes: 44 of 48 variant-by-epigenome annotations were quiescent and four weakly Polycomb-repressed; no active promoter or enhancer state was observed. (**D**) Variant-level ENCODE cCRE, PsychENCODE cis-eQTL and Activity-by-Contact annotations. No variant overlapped an ENCODE cCRE or had an exact or ±5 kb Activity-by-Contact link; PsychENCODE data covered three variants, none with cis-eQTL support for *ETNK1* or *LINC02955*, and no isoQTL match was identified. ‘Not represented’ indicates missing coverage, not evidence of no effect. ABC=Activity-by-Contact. cCRE=candidate cis-regulatory element. eQTL=expression quantitative trait locus. H0=neither trait associated. H1=Parkinson’s disease association only. H2=molecular-QTL association only. H3=both traits associated, distinct causal variants. H4=both traits associated, shared causal variant. sQTL=splicing quantitative trait locus.

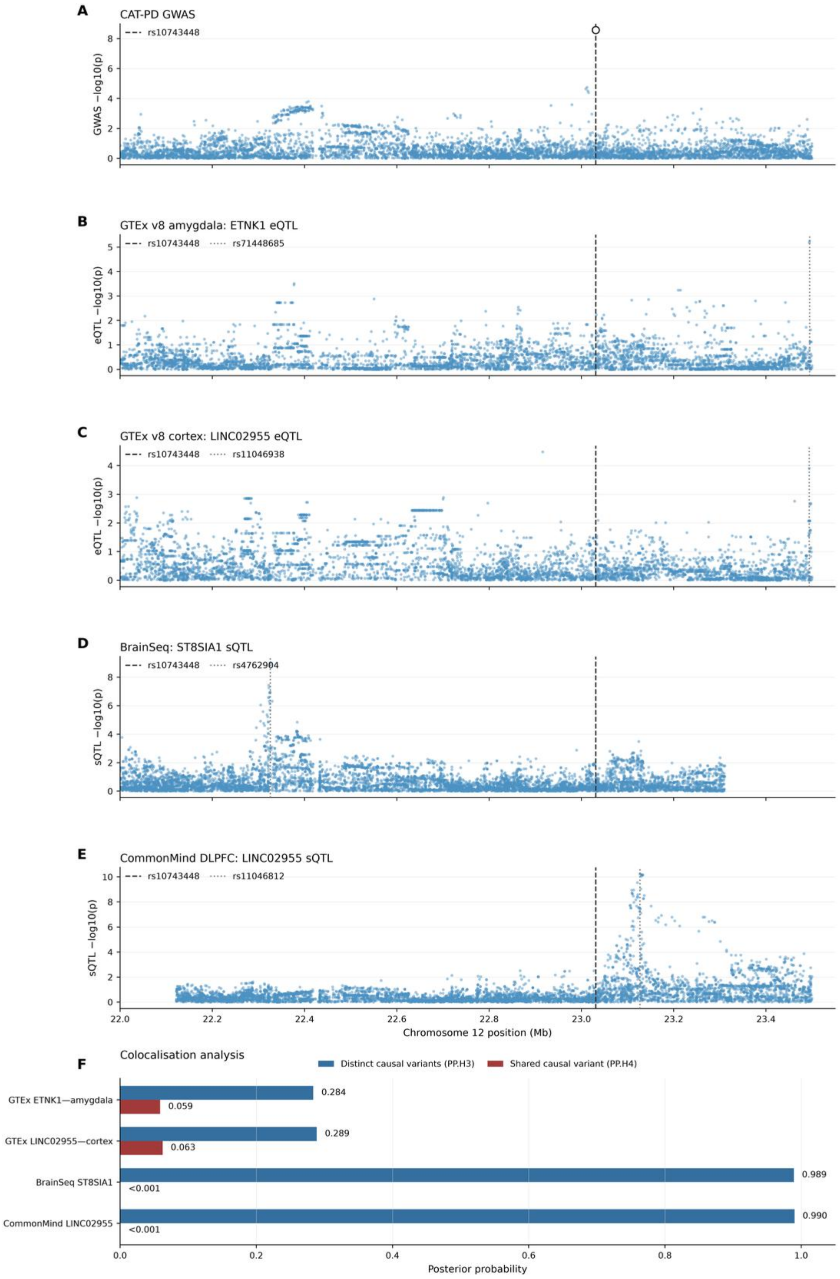


**Supplementary Figure 18 Regional comparison of the chromosome 12 Parkinson’s disease association with brain molecular quantitative trait loci.**

(**A**) Regional CAT-PD association results (SAIGE) across chr12:22.0–23.5 Mb. (**B**) GTEx v8 amygdala eQTL associations for *ETNK1*. (**C**) GTEx v8 cortex eQTL associations for *LINC02955*. (**D**) BrainSeq sQTL associations for *ST8SIA1*. (**E**) CommonMind dorsolateral prefrontal cortex sQTL associations for *LINC02955*. (**F**) Posterior probabilities of distinct (PP.H3) and shared (PP.H4) causal variants from Bayesian colocalisation of the Parkinson’s disease association with each molecular QTL. The dashed vertical line indicates the GWAS lead variant rs10743448, and dotted vertical lines the lead QTL variant in each dataset. Positions are on GRCh38. DLPFC=dorsolateral prefrontal cortex. eQTL=expression quantitative trait locus. GWAS=genome-wide association study. PP=posterior probability. sQTL=splicing quantitative trait locus.

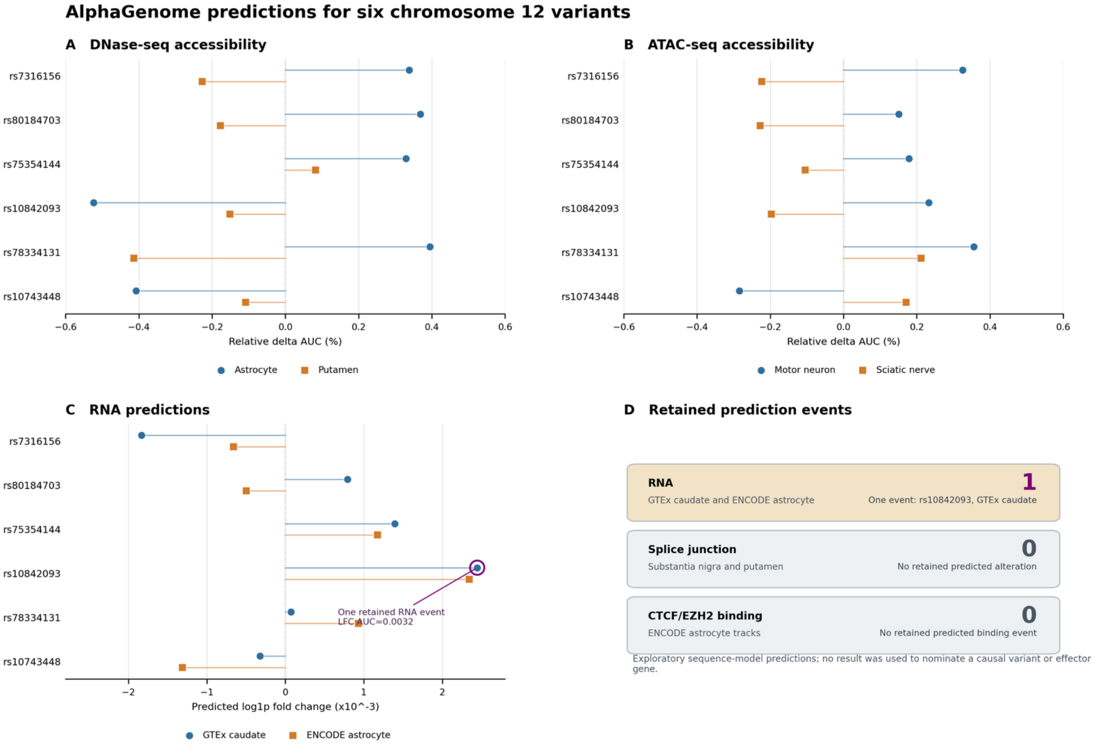



**Supplementary Figure 19 AlphaGenome predictions for the six prioritised chromosome 12 variants.**

Exploratory sequence-based predictions for the six variants in linkage disequilibrium with rs10743448. (**A**) Maximum relative change in the area under the curve (AUC) of predicted DNase-seq accessibility peaks in astrocyte and putamen tracks. (**B**) Corresponding ATAC-seq predictions in motor-neuron and sciatic-nerve tracks. Both accessibility panels use the same symmetric scale; all absolute relative changes were below 0.53%. (**C**) Predicted RNA log1p fold changes in GTEx caudate and ENCODE astrocyte tracks; a single small retained RNA event was identified for rs10842093 in GTEx caudate (log fold change in AUC 0.0032). (**D**) Counts of retained RNA, splice-junction and CTCF or EZH2 binding prediction events; no splice-junction alteration or CTCF or EZH2 binding event was identified. These predictions were not used to nominate a causal variant or effector gene. AUC=area under the curve.
